# Single-cell and spatial profiling links kidney function genes to tubule identity in human kidney disease

**DOI:** 10.64898/2026.12.27.26371534

**Authors:** Huiqian Hu

## Abstract

Genetic variants influence kidney function through tubule-expressed genes, but how injury affects these genes is unclear. Injured and reference tubule nuclei were compared within individuals across 1.39 million nuclei. Injury increased similarity between the proximal tubule and thick ascending limb (TAL). In failed repair, 25 of 49 inherited tubulopathy genes were downregulated at least twofold, largely reflecting general loss of segment identity. Higher proportions of failed-repair TAL nuclei were associated with lower urinary epidermal growth factor after adjustment for baseline kidney function. Expression scores for genes associated with estimated glomerular filtration rate were lower in adaptive than reference proximal tubule nuclei in 194 of 195 participants. Across 8,924 proximal tubules, expression of these genes correlated with morphological intactness, with 74% of variation within kidneys. Integrated single-cell, genetic, urinary and spatial data indicate that kidney function genes are downregulated in individual tubules that lose their identity, not uniformly across the kidney.

## Introduction

The nephron consists of specialized epithelial segments that reabsorb filtered solutes, electrolytes and proteins. Rare variants in segment-specific transporters, channels and enzymes cause inherited tubulopathies, including Fanconi, Bartter and Gitelman syndromes^1,2^. Common variants also contribute to kidney function. Genome-wide association studies (GWAS) have identified hundreds of loci associated with the estimated glomerular filtration rate (eGFR)^3,4^, and many of the underlying genes and regulatory elements are active in the proximal tubule^5–9^. Rare coding and common regulatory variants converge on many of the same genes^10^.

Tubular epithelial cells are also a major site of injury in acute and chronic kidney disease. After injury, tubule cells enter an adaptive state, from which they either recover or persist in a failed-repair state^11–15^. Part of this response is shared across nephron segments in mice and humans^16–19^. Injury also reduces the expression of genes required for normal tubular function. Sodium transporters are downregulated along the nephron in rats after ischaemia^20^, and fatty acid oxidation, gluconeogenesis and HNF4A expression are reduced in human kidney disease^21–24^. However, the extent to which injury affects genes that underlie inherited tubulopathies and variation in kidney function remains unclear, particularly in the distal nephron.

The distribution of these changes within the kidney is also unclear. Kidney function may decline because the function of all nephrons is reduced or because the number of functioning nephrons decreases, as proposed by the intact nephron hypothesis^25^. These possibilities cannot be distinguished by measurements averaged over whole biopsies. Single-nucleus transcriptomics resolves cells in different states within the same kidney, and digital morphometry enables quantitative assessment of individual tubules in tissue sections^26–28^.

In this study, injured and reference tubule cells were compared within individuals across acute and chronic kidney disease, and the expression of tubulopathy genes and eGFR-associated genes was analysed in single nuclei and, by spatial transcriptomics, in single tubules. The expression of these genes declined as tubule cells lost their segment identity, both across cells and across individual tubules of the same kidney.

## Results

### Acute and chronic injury states differ

To characterize tubular cell states across kidney diseases, the Human Kidney Atlas 2.0 was analysed, which comprises 1.39 million nuclei from 223 participants annotated by cell type and state^14^ (Fig. 1a–c). Conditions were compared among 155 participants with biopsies: 34 donors of reference tissue and 121 patients with diabetes without kidney disease (DM-R, *n* = 11), diabetic (*n* = 50) or hypertensive (*n* = 22) chronic kidney disease (CKD), or acute kidney injury (AKI, *n* = 38). Nuclei annotated as adaptive or failed repair were classified as injured. The degenerative state, which was associated with cytoplasmic RNA content, was not included (Supplementary Fig. 1a,b). Sample sizes, estimates and *P* values of all comparisons are provided in Supplementary Data 1 and 2.

**Fig. 1.**
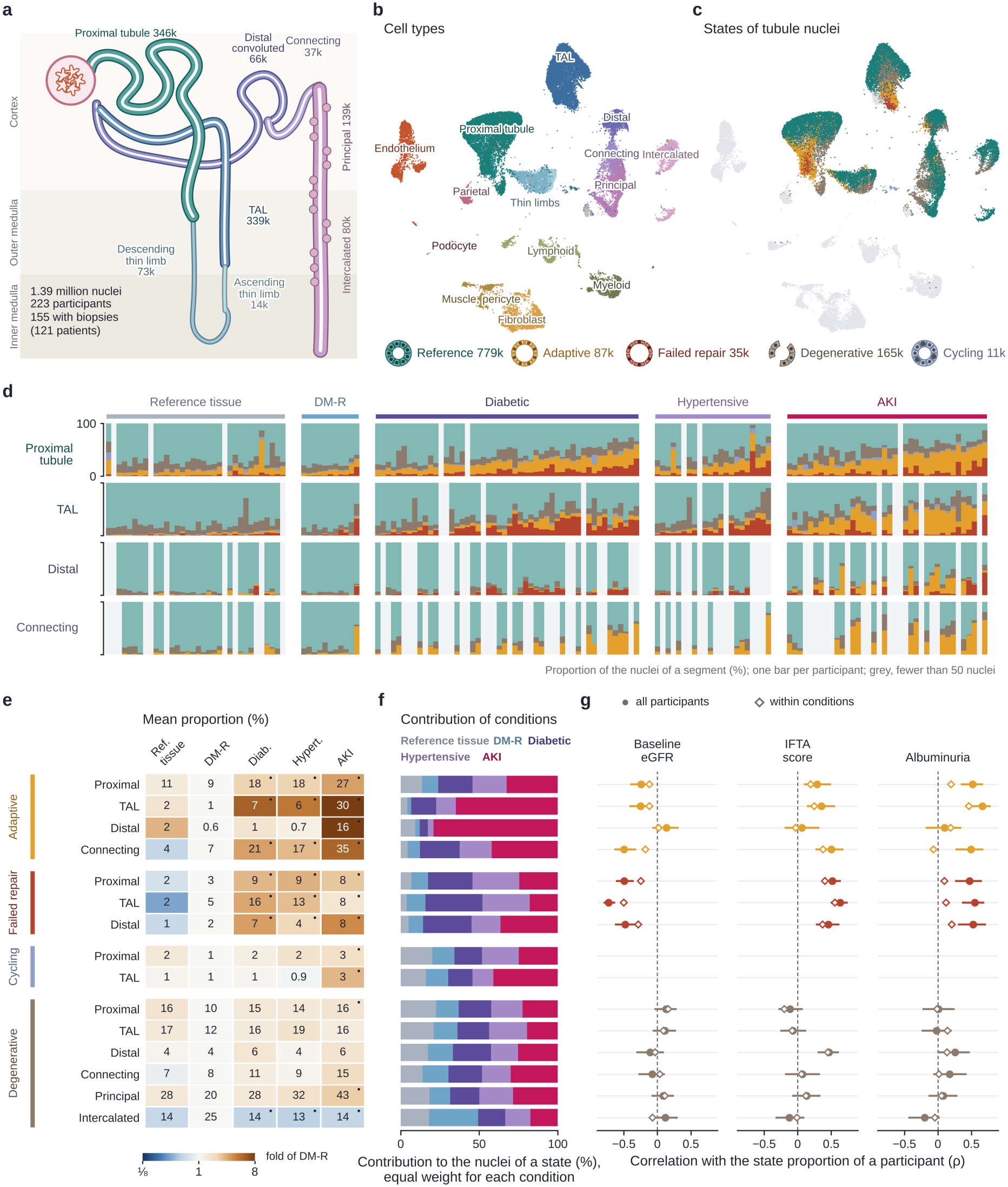
Tubular cell states in acute and chronic kidney disease. **a**, Nephron segments and numbers of nuclei. **b,c**, Uniform manifold approximation and projection (UMAP) of 58,000 randomly sampled nuclei, coloured by cell type (**b**) and, for tubule nuclei, by cell state (**c**). **d**, Proportions of cell states in four segments. Each bar represents one participant, ordered within conditions; grey, fewer than 50 nuclei. **e**, Mean state proportions. Colour, ratio to DM-R; dots, FDR < 0.05 versus DM-R (Wilcoxon rank-sum tests; diabetic and hypertensive disease tested as one group). **f**, Contribution of each condition to the nuclei of a state, with equal weight for each condition. **g**, Spearman correlation of state proportions with clinical variables across all participants (circles, 95% CI) and within conditions (diamonds). Panels **a**–**c** include all 223 participants; panels **d**–**g** include participants with biopsies and at least 50 nuclei of the segment (for the TAL, 46 with diabetic disease, 20 with hypertensive disease and 33 with AKI). AKI, acute kidney injury; CKD, chronic kidney disease; DM-R, diabetes without kidney disease; eGFR, estimated glomerular filtration rate; IFTA, interstitial fibrosis and tubular atrophy; TAL, thick ascending limb.

The predominant injured state differed between acute and chronic disease (Fig. 1d,e). In AKI, the proportion of adaptive nuclei was higher than in DM-R in all four segments examined (16–35% compared with 1–9%; false discovery rate (FDR) < 0.001). In CKD, failed-repair nuclei were most abundant in the thick ascending limb (TAL), where they accounted for 16% of nuclei in diabetic and 13% in hypertensive disease, compared with 8% in AKI (FDR < 0.001), consistent with the original description of the atlas^14^. When all conditions were weighted equally, AKI contributed 65% of adaptive TAL nuclei and CKD contributed 66% of failed-repair TAL nuclei (Fig. 1f).

The proportion of failed-repair nuclei was negatively correlated with baseline eGFR and positively correlated with interstitial fibrosis and tubular atrophy (IFTA), with the strongest correlations in the TAL (Fig. 1g). Thus, AKI was characterized by adaptive cells along the nephron and CKD by an accumulation of failed-repair cells.

### Injury reduces nephron segment identity

To define the transcriptional response to injury, injured nuclei were compared with reference nuclei of the same segment within each participant (26–194 participants per comparison), which controlled for genotype, diagnosis and sample preparation. Hundreds of genes were differentially expressed in each segment (at least twofold, FDR < 0.05; Fig. 2a), and most changes had the same direction in single-cell data (Supplementary Fig. 2a).

**Fig. 2.**
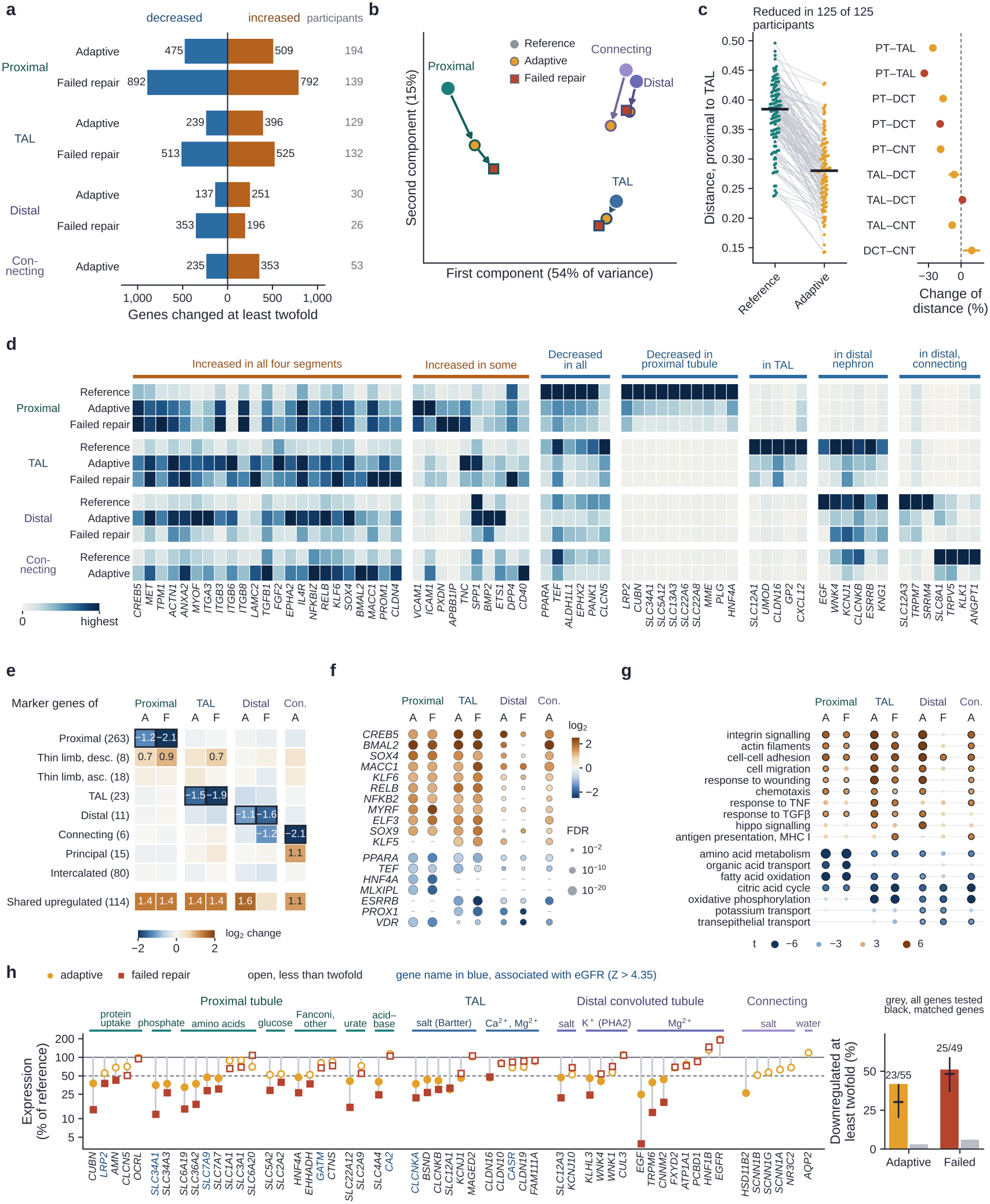
Injury reduces the identity of nephron segments. **a**, Number of genes that changed at least twofold (FDR < 0.05) between injured and reference nuclei of the same participants, with the number of participants. **b**, Mean expression profiles of segments and states on the first two principal components. **c**, Left, transcriptional distance between the proximal tubule and TAL within participants (*n* = 125); bars, medians. Right, change in the distance between two segments in adaptive (yellow) and failed-repair nuclei (red) relative to reference nuclei (mean, 95% CI). **d**, Expression of selected genes by segment and state, scaled to the highest value of each gene. **e**, Median log2 change in the marker genes of each segment (number of genes) and in the 114 shared upregulated genes in adaptive (A) and failed-repair (F) nuclei; outlined, markers of the segment itself. **f**, Transcription factors. Colour, log2 change; size, FDR; dash, not tested. **g**, GO terms. Size and colour, *t* statistic; outlined, FDR < 0.05. **h**, Expression of genes that cause inherited tubulopathies in adaptive (circles) and failed-repair nuclei (squares) as a percentage of reference nuclei of the same participants, grouped by segment and function. Filled symbols, downregulated at least twofold (FDR < 0.05); blue gene names, association with eGFR (gene-level *Z* > 4.35). Right, percentage of these genes downregulated at least twofold (numbers), compared with all genes tested (grey) and with gene sets matched for expression and segment specificity (black; mean and 95% range of 10,000 sets). CNT, connecting tubule; DCT, distal convoluted tubule; FDR, false discovery rate; PHA2, pseudohypoaldosteronism type 2; PT, proximal tubule.

The transcriptional similarity between nephron segments increased with injury. The mean distance between the proximal tubule and TAL was reduced by 26% in the adaptive state and by 34% in failed repair and was lower in every participant with sufficient nuclei (*n* = 125 and 105; Fig. 2b,c). By contrast, the distances among the TAL, distal convoluted tubule and connecting tubule changed little. Upregulated genes were more frequently shared between segments than downregulated genes, similar to observations in glomerular disease^29^. Of 1,039 genes upregulated at least twofold in any segment, 114 (11%) were upregulated in all four segments, compared with 36 of 890 downregulated genes (4%; Supplementary Fig. 3a).

Genes upregulated in all segments included several integrins and the transcription factors *CREB5*, *BMAL2*, *SOX4*, *RELB* and *KLF6*, and upregulated Gene Ontology (GO) terms^30,31^ were related to integrin signalling, actin organization, cell adhesion and wound healing (Fig. 2d–g and Supplementary Fig. 4). Conversely, the marker genes of each segment were downregulated in ∼99% of participants, whereas markers of other segments were rarely upregulated (Fig. 2e). *HNF4A* expression was reduced to 27% of reference levels in failed-repair proximal tubule and *ESRRB* expression to 18% in failed-repair TAL. GO terms related to the citric acid cycle, fatty acid oxidation and amino acid catabolism were downregulated in all four segments. These changes are consistent with dedifferentiation rather than conversion to another segment identity.

To assess the functional relevance of dedifferentiation, genes that cause inherited tubulopathies^1,2^ were examined in the segment in which each gene acts. In failed repair, 25 of 49 genes (51%) were downregulated at least twofold, compared with 6% of all genes tested in these segments (one-sided *P* = 2.4 × 10^−18^). In the adaptive state, 23 of 55 genes (42%) were downregulated, compared with 3% of all genes. None of the genes was upregulated twofold (Fig. 2h), and all 23 genes downregulated in the adaptive state also showed lower expression in injured nuclei of two independent datasets. In failed-repair proximal tubule, expression was reduced to 12% of reference levels for *SLC34A1* (phosphate transport), 14% for *CUBN* (protein endocytosis) and *SLC6A19* (amino acid transport), 15% for *SLC22A12* (urate transport) and 29% for *SLC5A2* (glucose transport; SGLT2). Downregulated genes also included the Bartter syndrome genes *SLC12A1*, *CLCNKA*, *CLCNKB* and *BSND* in the TAL and the Gitelman syndrome gene *SLC12A3* and the magnesium-handling genes *TRPM6* and *CNNM2* in the distal convoluted tubule. Genes matched for expression and segment specificity were downregulated at a similar frequency in failed repair (48%; one-sided *P* = 0.38) and at a lower frequency in the adaptive state (30%; *P* = 0.027), indicating that disease genes were downregulated mainly as part of a general loss of segment identity. At the RNA level, tubular injury therefore resembled an acquired, segment-specific tubulopathy.

Similar changes were observed across diseases (Supplementary Figs. 2f and 3e) and in independent single-nucleus datasets of AKI^17^ and CKD^32^ (Supplementary Fig. 5).

### Acute-phase response in reference cells

Although injured cells were similar across diseases, 41 genes were more highly expressed in AKI than in CKD in injured nuclei of both the proximal tubule and TAL. These genes included acute-phase, antimicrobial and complement genes (*SERPINA3*, *LCN2*, *LTF* and *C3*) and genes involved in STAT3 and NF-κB signalling (*SOCS3* and *NFKBIZ*).

This response was also detected in reference nuclei (Fig. 3a,b). In all six epithelial cell types examined, acute-phase expression was higher in AKI than in CKD when the genes were selected in other participants (0.83– 1.07 log2 units; Fig. 3c,d). Acute-phase expression was correlated between cell types (*ρ* = 0.55–0.80 within conditions) and between separate tissue samples of the same participant (*ρ* = 0.89, *n* = 93; Supplementary Fig. 6c,d). These results are consistent with a recent report of an acute programme in reference cells of the same atlas^33^.

**Fig. 3.**
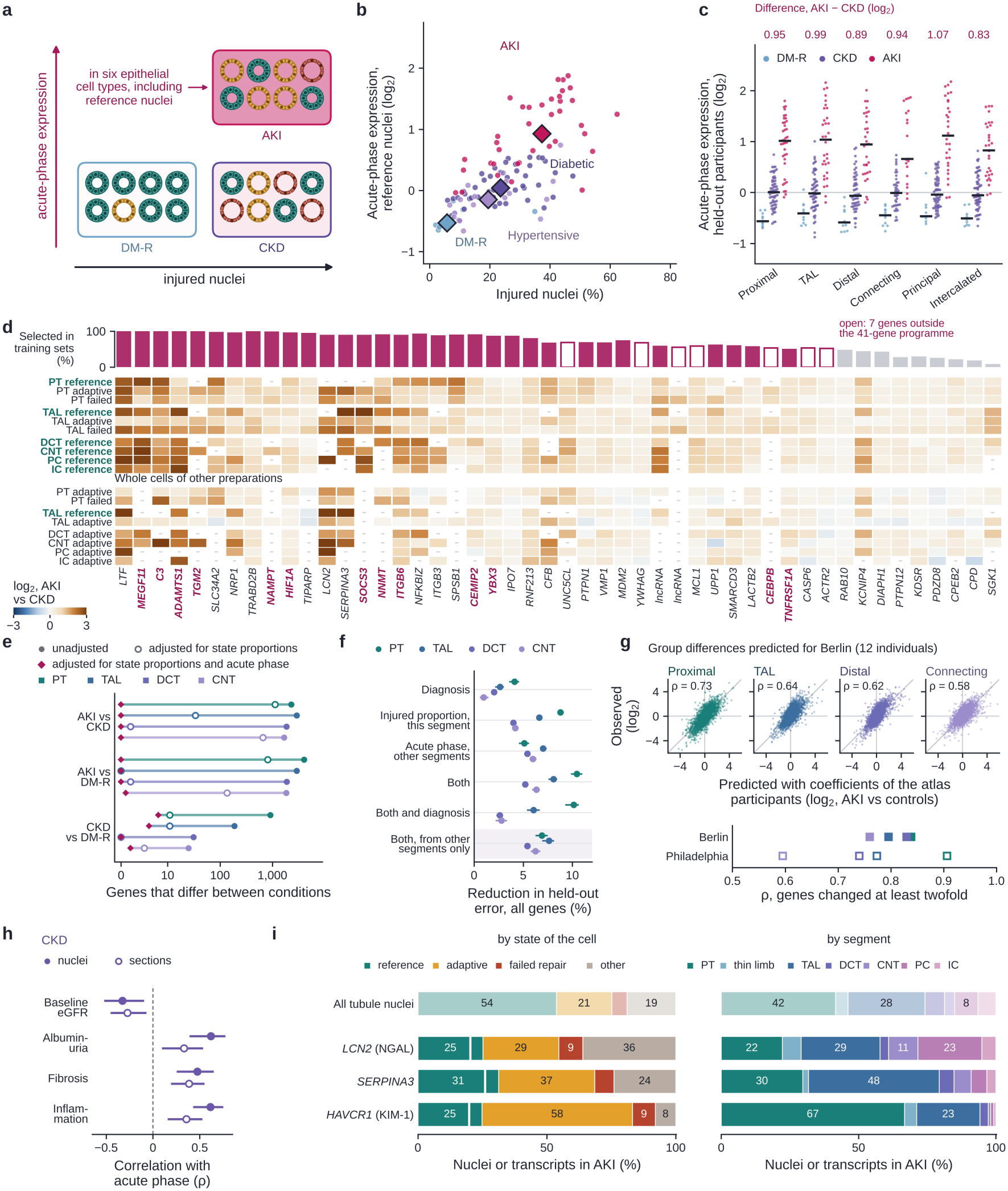
An acute-phase response extends to reference cells. **a**, Schematic of the two RNA measures. **b**, Proportion of injured nuclei and mean acute-phase expression in reference nuclei of six cell types. Dots, participants; diamonds, medians of each condition. **c**, Acute-phase expression in reference nuclei of held-out participants relative to CKD; bars, medians; numbers, difference between AKI and CKD (linear model). In **b** and **c**, genes were selected in other participants. **d**, Top, percentage of 200 training sets in which a gene was selected; purple, at least half; open bars, genes outside the 41-gene programme. Bottom, log2 difference between AKI and CKD in nuclei and in whole cells; green labels, reference cells; dash, not tested; bold gene names, also selected in the external AKI dataset. **e**, Number of genes that differed between conditions (FDR < 0.05) without adjustment, after adjustment for state proportions and after additional adjustment for held-out acute-phase expression. **f**, Reduction in prediction error in held-out participants relative to a model with covariates only. In the last row, both RNA measures were obtained from other segments. Bars, 95% range over 20 cross-validations. **g**, Group differences in external datasets predicted with coefficients estimated in the atlas. Top, AKI versus controls in the Berlin dataset; dots, genes. Bottom, rank correlation for genes that changed at least twofold (filled, Berlin; open, CKD in Philadelphia; colours as in **e**). **h**, Spearman correlation of acute-phase expression with clinical variables in CKD (95% CI). **i**, Tubule nuclei and transcripts of three marker genes in AKI by cell state (left) and segment (right), shown as mean percentages over 35 participants. White line, proportion of the reference state after correction for ambient RNA; other, degenerative and cycling nuclei.

The proportion of injured nuclei and acute-phase expression together accounted for most of the transcriptional difference between AKI and CKD. After adjustment for both measures, no gene was differentially expressed between AKI and CKD in any segment (FDR < 0.05), and 7–43% of the magnitude of the differences remained (Fig. 3e and Supplementary Figs. 3b and 7a–e). In cross-validation, the two measures reduced the prediction error of gene expression in held-out participants by 5.2–10.5%, compared with 1.0–4.1% for diagnosis, and by 5.4–7.6% when both were obtained from other segments of the same kidney (Fig. 3f and Supplementary Fig. 3f). They also predicted group differences in two independent datasets (Fig. 3g). Within CKD, acute-phase expression was positively correlated with albuminuria, fibrosis and inflammation and negatively correlated with baseline eGFR (Fig. 3h). Together, the two measures did not significantly improve the prediction of these variables beyond diagnosis (Supplementary Fig. 7h).

In AKI, reference nuclei accounted for 54% of tubule nuclei and contained 25% of the transcripts of *LCN2*, which encodes the urinary injury marker NGAL, and 31% of *SERPINA3* transcripts (20% and 26%, respectively, after correction for ambient RNA; Fig. 3i). Most *LCN2* transcripts (71%) originated from the TAL and more distal segments, consistent with the distal origin of urinary NGAL in mice^34^.

### TAL failed repair is associated with lower urinary EGF, fibrosis and kidney disease progression

The TAL was examined in more detail because it contained the highest proportion of failed-repair cells in CKD. Failed-repair TAL nuclei showed reduced expression of *UMOD*, *SLC12A1* and *ESRRB*, a reduction of *EGF* expression to 9% of reference levels, and increased expression of *PROM1*, *MMP7*, *LAMC2* and *CCL2* (Fig. 4a,b). Among all tubular states, the proportion of failed-repair TAL nuclei showed the strongest correlation with baseline eGFR (*ρ* = −0.73, compared with −0.49 for the proximal tubule; difference 0.23, 95% confidence interval (CI) 0.13–0.35; Fig. 4c). TAL failed repair was also positively correlated with fibrosis in all datasets with histological scores (Fig. 4d). In participants with tissue sections but no nuclei, the combined proportion of adaptive and failed-repair TAL was positively correlated with IFTA (*ρ* = 0.31) and albuminuria (*ρ* = 0.54). It was negatively correlated with baseline eGFR after exclusion of AKI (*ρ* = −0.46), but not across all participants (*ρ* = 0.00; Supplementary Fig. 8a,c,h,i).

**Fig. 4.**
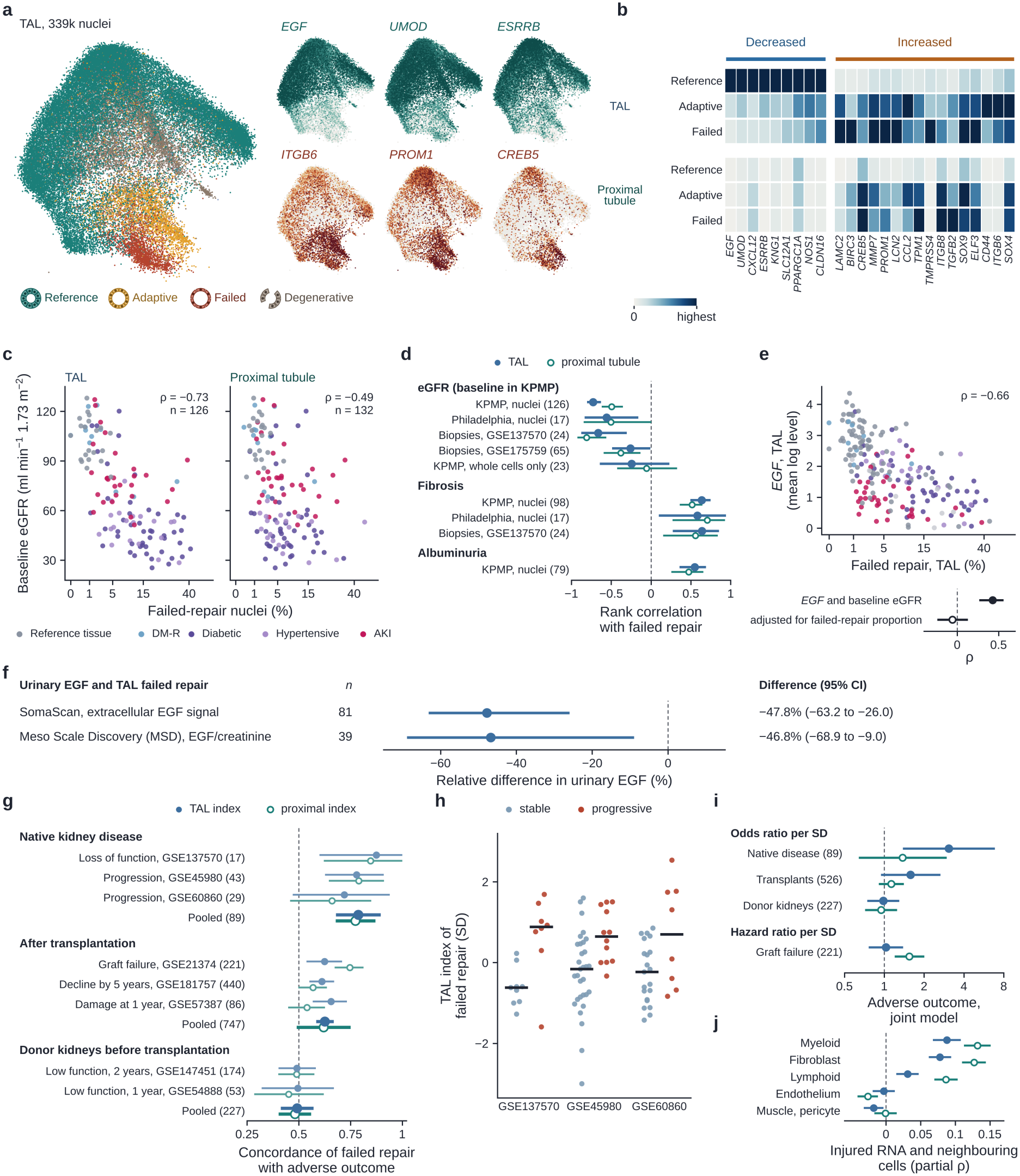
TAL failed repair is associated with lower urinary EGF, fibrosis and kidney disease progression. **a**, UMAP of 45,000 TAL nuclei coloured by state, and expression of six genes in 20,000 of these nuclei. **b**, Genes with decreased or increased expression in failed-repair TAL nuclei, shown for the TAL and proximal tubule and scaled to the highest value. **c**, Proportion of failed-repair nuclei and baseline eGFR; *n*, participants. **d**, Spearman correlation of failed repair with eGFR (baseline value in KPMP), fibrosis (IFTA score in KPMP, fibrosis score in the other datasets) and albuminuria in KPMP participants and external datasets (number of participants). Whole cells only, participants with single-cell but no single-nucleus data. In the Philadelphia dataset and in bulk biopsies, failed repair was estimated by the expression index. **e**, Top, *EGF* expression in TAL nuclei and proportion of failed-repair nuclei (*n* = 206 participants). Bottom, correlation of *EGF* expression with baseline eGFR with and without adjustment for this proportion (*n* = 128). **f**, Difference in urinary EGF per increase of 10 percentage points in the proportion of failed-repair TAL nuclei, adjusted for baseline eGFR. SomaScan, relative signal of extracellular EGF in spot urine of 81 participants; MSD, EGF normalized to creatinine in 39 other participants. Points, model estimates; bars, 95% CI based on HC3 robust standard errors. **g**, Concordance of the TAL and proximal failed-repair indices with adverse outcome in eight cohorts and pooled (random effects); 0.5 corresponds to chance. **h**, TAL index in native kidney disease by outcome. Dots, participants; bars, medians. **i**, Joint models of both indices: pooled odds ratio of an adverse outcome per s.d., and hazard ratio of graft failure in GSE21374. **j**, Correlation of the injured proportion of TAL (blue) or proximal tubule RNA (green) in a Visium spot with cell types in neighbouring spots, adjusted for the cell composition of the spot. Bars, 95% CI. KPMP, Kidney Precision Medicine Project; MSD, Meso Scale Discovery.

*EGF* is expressed in the TAL and distal convoluted tubule, and urinary EGF is a marker of CKD progression^35–37^. In TAL nuclei, *EGF* expression was negatively correlated with the proportion of failed-repair nuclei (*ρ* = −0.66, *n* = 206) and positively correlated with baseline eGFR (*ρ* = 0.43, *n* = 128). The correlation with eGFR was not observed after adjustment for the proportion of failed-repair nuclei (*ρ* = −0.06; Fig. 4e), indicating that the association of *EGF* expression with kidney function overlaps with that of TAL failed repair.

To determine whether TAL failed repair is reflected in urine, its association with urinary EGF was examined in participants of the Kidney Precision Medicine Project (KPMP). After adjustment for baseline eGFR, each increase of 10 percentage points in the proportion of failed-repair TAL nuclei was associated with a 48% lower urinary EGF signal in the SomaScan assay (95% CI 26–63%, *n* = 81). In 39 other participants, the same increase was associated with a 47% lower urinary EGF-to-creatinine ratio in the Meso Scale Discovery (MSD) assay (95% CI 9–69%; Fig. 4f). Both associations persisted after additional adjustment for IFTA in participants with histological scores (*n* = 68 and 28; Supplementary Fig. 26 and Supplementary Table 5).

In three cohorts of native kidney disease with follow-up (89 participants)^38,39^, an index of TAL failed repair derived from bulk RNA was associated with subsequent disease progression (concordance 0.79, 95% CI 0.68–0.90; Fig. 4g,h). The corresponding proximal tubule index performed similarly (concordance 0.77), and the two indices did not differ significantly in a joint model (*P* = 0.28; Fig. 4i). Both associations were weaker in transplant biopsies (concordance 0.63 and 0.62)^40–42^.

### The microenvironment of injured tubules

To examine the cellular environment of injured tubules, spatial transcriptomic sections were analysed. Areas with a higher proportion of RNA from injured TAL or proximal tubule were adjacent to areas enriched in myeloid cells and fibroblasts (Fig. 4j). Genes encoding ligands and receptors were 5–8 times as frequent among upregulated as among unchanged genes of injured tubules (Fig. 5a and Supplementary Fig. 6g). Of 158 ligands with a receptor expressed in tubules, 99 were more abundant in biopsies with AKI than with DM-R. After adjustment for the proportions of the cell types that express them, only eight remained significant (Fig. 5b,c), indicating that most differences reflected changes in cell composition. Injured nuclei of at least three segments showed increased expression of the ligand genes *CCL2*, *TGFB2*, *PDGFB* and *LAMC2*, the receptor gene *MET* and genes of the integrins αvβ6 and αvβ8, which activate latent TGFβ^43,44^ (Fig. 5d).

**Fig. 5.**
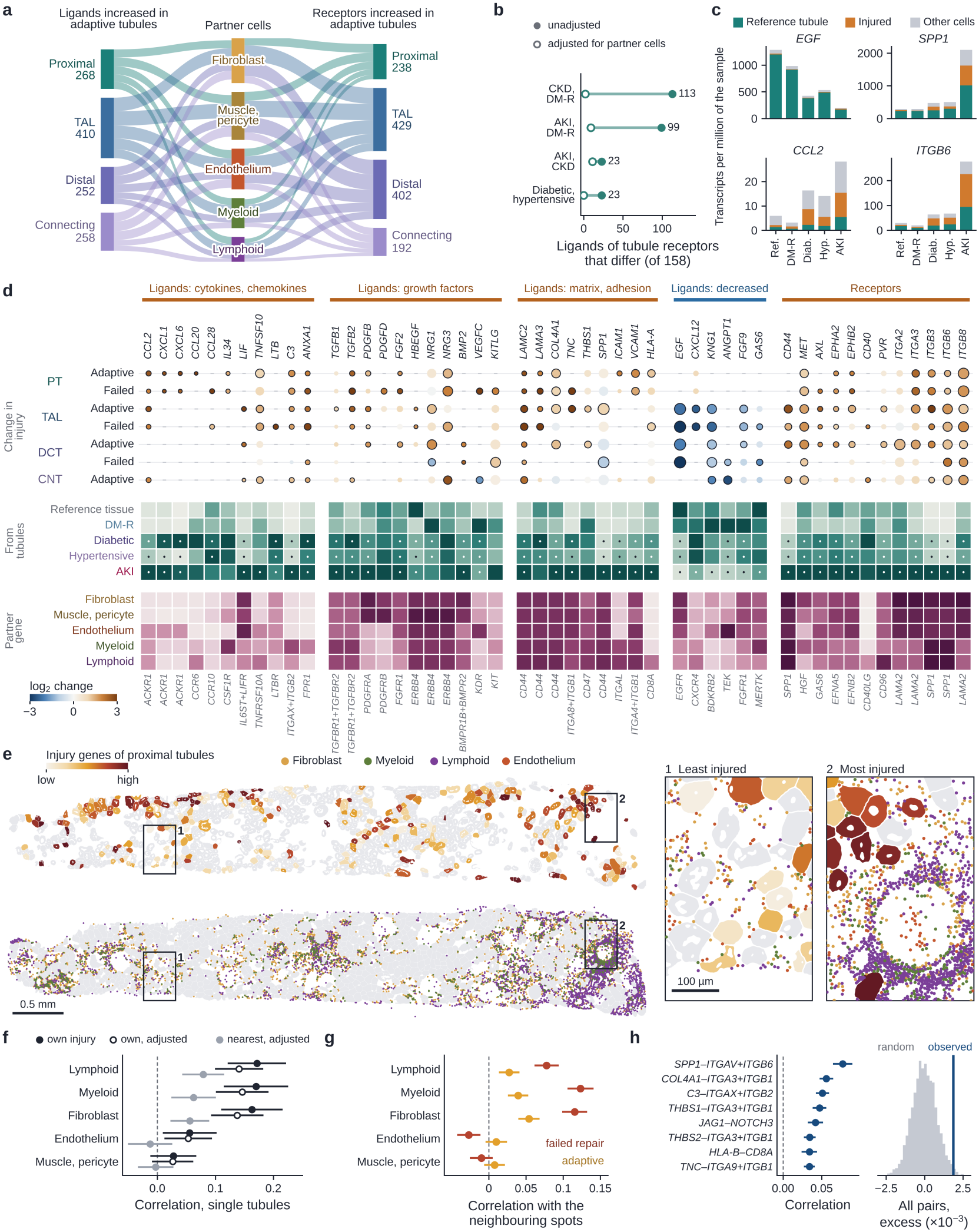
Injured tubules are surrounded by immune cells and fibroblasts. **a**, Candidate interactions, defined as ligand–receptor pairs with a tubule gene upregulated in adaptive nuclei, by segment and partner cell; numbers, pairs summed over partner cells. **b**, Number of ligands with a receptor in tubules that differed in abundance between conditions (FDR < 0.05), with and without adjustment for the proportions of partner cells. **c**, Transcripts of four genes per million transcripts of the biopsy, by condition and source (means over participants). **d**, Ligand and receptor genes of tubules in candidate interactions. Top, change in injured nuclei (colour, log2 change; size, expression; outlined, FDR < 0.05 and at least twofold). Middle, transcripts contributed by tubules, scaled to the highest value; dots, FDR < 0.05 versus DM-R (CKD tested as one group). Bottom, expression of the partner gene in five cell classes (log scale); the most highly expressed partner is named. **e**, A Xenium section. Upper strip, proximal tubules coloured by expression of injury genes; lower strip, cells between tubules. Squares, regions with the least and most injured tubules, enlarged on the right. **f**, Correlation of injury-gene expression in a proximal tubule with the number of surrounding cells (black), with adjustment for injury in the nearest proximal tubule (open), and correlation of these cells with injury in the nearest tubule, adjusted for the first tubule (grey); *n* = 41 participants. **g**, Correlation of failed-repair or adaptive proximal tubule RNA in a Visium spot with cell types in neighbouring spots, adjusted for the cell composition of the spot; *n* = 165 participants. **h**, Left, correlation of a ligand in a spot with its receptor in neighbouring spots, strongest pair of each ligand. Right, mean over all 246 pairs compared with 5,000 random pairings (two-sided *P* = 0.019). Bars, 95% CI over participants.

At the level of single tubules, the expression of injury genes in a proximal tubule was correlated with the number of lymphoid cells, myeloid cells and fibroblasts within 25 µm (*n* = 41 participants; mean within-participant *ρ* = 0.16–0.17; Fig. 5e,f and Supplementary Fig. 9c,d). Myeloid cells and fibroblasts were more strongly associated with failed repair than with the adaptive state (Fig. 5g). The expression of ligands and their receptors in neighbouring areas was more strongly correlated than expected for random pairs (*P* = 0.019), although the effect was small (Fig. 5h). Injured tubules are therefore located in an inflammatory and fibrotic microenvironment.

### Loss of eGFR-associated gene expression

Several genes that were downregulated in injured proximal tubule, including *LRP2*, *SLC34A1* and *SLC7A9*, cause inherited kidney disease and are also associated with eGFR. The analysis was therefore extended to all eGFR-associated genes. In reference nuclei, enrichment of eGFR-associated genes relative to sequence-matched control genes was strongest in the proximal tubule (*z* = 4.0) and exceeded that of all 68 unrelated traits (Fig. 6a), consistent with previous studies^5,7,10^. The eGFR score, an expression score of the 1,000 genes most strongly associated with eGFR relative to matched control genes^45^, was lower in adaptive than in reference proximal tubule nuclei in 194 of 195 participants (Fig. 6b and Supplementary Figs. 10–12).

**Fig. 6.**
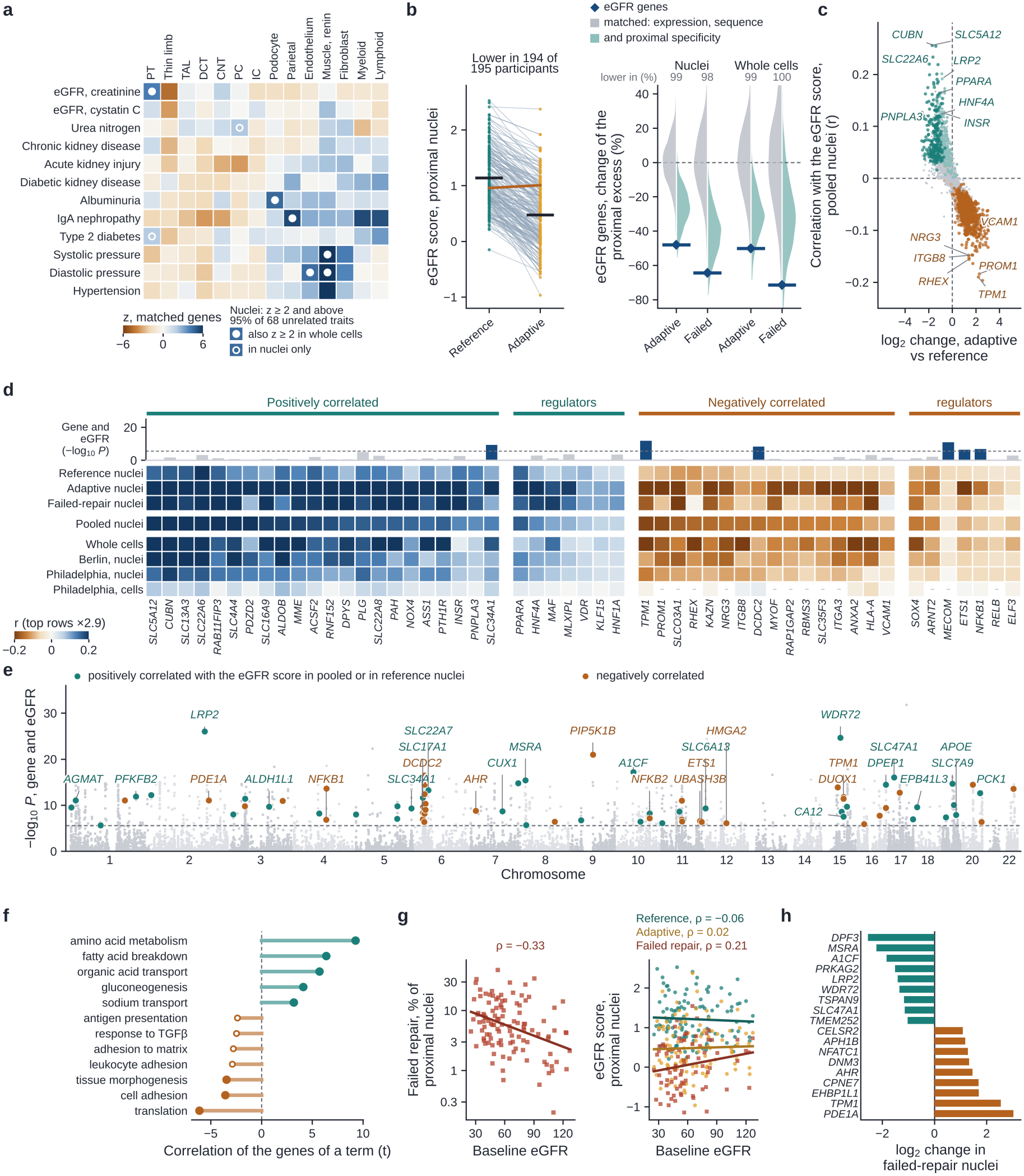
Expression of eGFR-associated genes declines with proximal identity. **a**, Expression of trait-associated genes in 14 cell types relative to sequence-matched genes in nuclei (*z*; HLA region excluded). **b**, Left, mean eGFR score of reference and adaptive proximal tubule nuclei of the same participants (*n* = 195; orange, the only participant without a decrease; bars, means). Right, change in the excess expression of eGFR-associated genes in injured proximal tubule (diamonds) compared with 1,000 gene sets matched for expression and sequence (grey) and additionally for proximal specificity (green). Numbers, percentage of participants with a decrease (*n* = 190 and 140 for nuclei, 94 and 42 for whole cells). **c**, Log2 change in adaptive nuclei and correlation with the eGFR score in pooled proximal tubule nuclei. Green, positively correlated (228 of 250 genes); orange, negatively correlated (835 of 1,002); pale, selected in reference nuclei only; grey, 9,000 of 9,857 other genes. **d**, Correlation of individual genes with the score in eight sets of nuclei and cells (colour scale expanded 2.9-fold in the three upper rows). Bars, association of the gene with eGFR; dashed line, genome-wide significance. In **c** and **d**, *r* was averaged across participants and adjusted for the mean score of 74 comparison traits. **e**, Association of genes with eGFR along the genome; coloured, significant genes correlated with the score in pooled or reference nuclei. **f**, GO terms tested with the correlations of their genes with the score; filled, FDR < 0.05. **g**, Proportion of failed-repair proximal tubule nuclei (left, *n* = 111 patients) and eGFR score by state (right, *n* = 112, 106 and 77) versus baseline eGFR. Lines, linear fits. **h**, Log2 change in failed repair of the genes most strongly associated with eGFR among those that changed at least twofold (nine in each direction; HLA region excluded).

The excess expression of eGFR-associated genes over sequence-matched genes was reduced by 48% in the adaptive state and by 64% in failed repair, with similar reductions in single-cell data (Fig. 6b). Genes additionally matched for proximal tubule specificity showed 45–64% of this decline (*P* = 0.04–0.16 for the remaining difference), indicating that much of the decline is shared with other proximal genes.

To identify the genes underlying variation in the eGFR score, gene expression was correlated with the score across proximal tubule nuclei within participants. Of 13,819 genes tested, 250 were positively and 1,002 negatively correlated with the score (Fig. 6c,d), and most correlations had the same direction in single-cell data and in two independent datasets (Supplementary Fig. 13d). After adjustment for fine cell states, 99% of these genes retained the direction of their correlation, but the median correlation was reduced to 31% of its unadjusted value, indicating that the correlations largely reflected differences between states. Within reference nuclei alone, 332 genes were positively and 47 negatively correlated with the score. In both analyses combined, 39 of 248 eGFR loci contained a positively correlated gene, such as *LRP2* or *WDR72*, and 26 contained a negatively correlated gene, such as *TPM1* or *NFKB1*. Five loci contained both, including the locus of *CA12* and *TPM1* (Fig. 6e). Positively correlated genes encoded receptors, transporters, metabolic enzymes and the transcriptional regulators PPARA, HNF4A, MAF and MLXIPL (Fig. 6f), whereas negatively correlated genes, including *PROM1* and *SOX4*, were upregulated with injury.

Across patients, baseline eGFR was negatively correlated with the proportion of failed-repair proximal tubule nuclei (*ρ* = −0.33, 95% CI −0.49 to −0.15, *n* = 111; Fig. 6g, left; *ρ* = −0.49 when donors of reference tissue were included, Fig. 4c). By contrast, baseline eGFR was not significantly correlated with the eGFR score of reference nuclei (*ρ* = −0.06, 95% CI −0.24 to 0.12, *n* = 112) or injured nuclei (Fig. 6g, right), and the score within each state did not differ significantly between DM-R and other diagnoses (Supplementary Figs. 10d and 11d). These results suggest that lower kidney function is associated with a larger proportion of dedifferentiated cells rather than with a uniform reduction in the expression of eGFR-associated genes.

The response to injury differed between individual eGFR-associated genes. Of 690 genes tested in failed repair, 62 (9%) were downregulated and 25 (4%) upregulated at least twofold, compared with 7% and 7% of genes not associated with eGFR (*P* = 0.036 for downregulation). Frequencies in failed repair were similar for genes supported by cystatin C or blood urea nitrogen (10%) and genes associated with creatinine-based eGFR only (8%). In the adaptive state, 4% of genes in both groups were downregulated. Among the genes with the strongest associations, *LRP2*, *WDR72* and *PRKAG2* were downregulated, and *TPM1*, *PDE1A* and *AHR* were upregulated (Fig. 6h), as was *NFKB2* (Fig. 2f). Of ten nephropathy genes with both common regulatory and rare coding variants^10^, six of seven genes of proximal transport or metabolism were downregulated at least twofold, compared with none of three genes of polycystic kidney disease. Thus, eGFR loci contain both genes of differentiated tubule cells that are downregulated by injury and genes that are induced by injury. Results for other kidney traits and 36 candidate genes are provided in Supplementary Fig. 14 and Supplementary Tables 1 and 2.

### Tubule identity varies within kidneys

To determine whether the loss of proximal gene expression is reflected in tubule morphology, tubules were segmented in stained tissue sections and assigned a morphological intactness score. This score was derived without RNA data and ranged from small tubules with dense nuclei to large tubules with a tall, eosin-rich epithelium (Supplementary Figs. 15–17). In 55-µm spots of these sections, which can include several tubules, intactness was not correlated with the eGFR score (*ρ* = −0.003, 95% CI −0.026 to 0.020; Supplementary Table 3). Gene expression was then measured in 8,924 single proximal tubules from 41 participants, each of which was assigned the transcripts of its own cells (Fig. 7a,b).

**Fig. 7.**
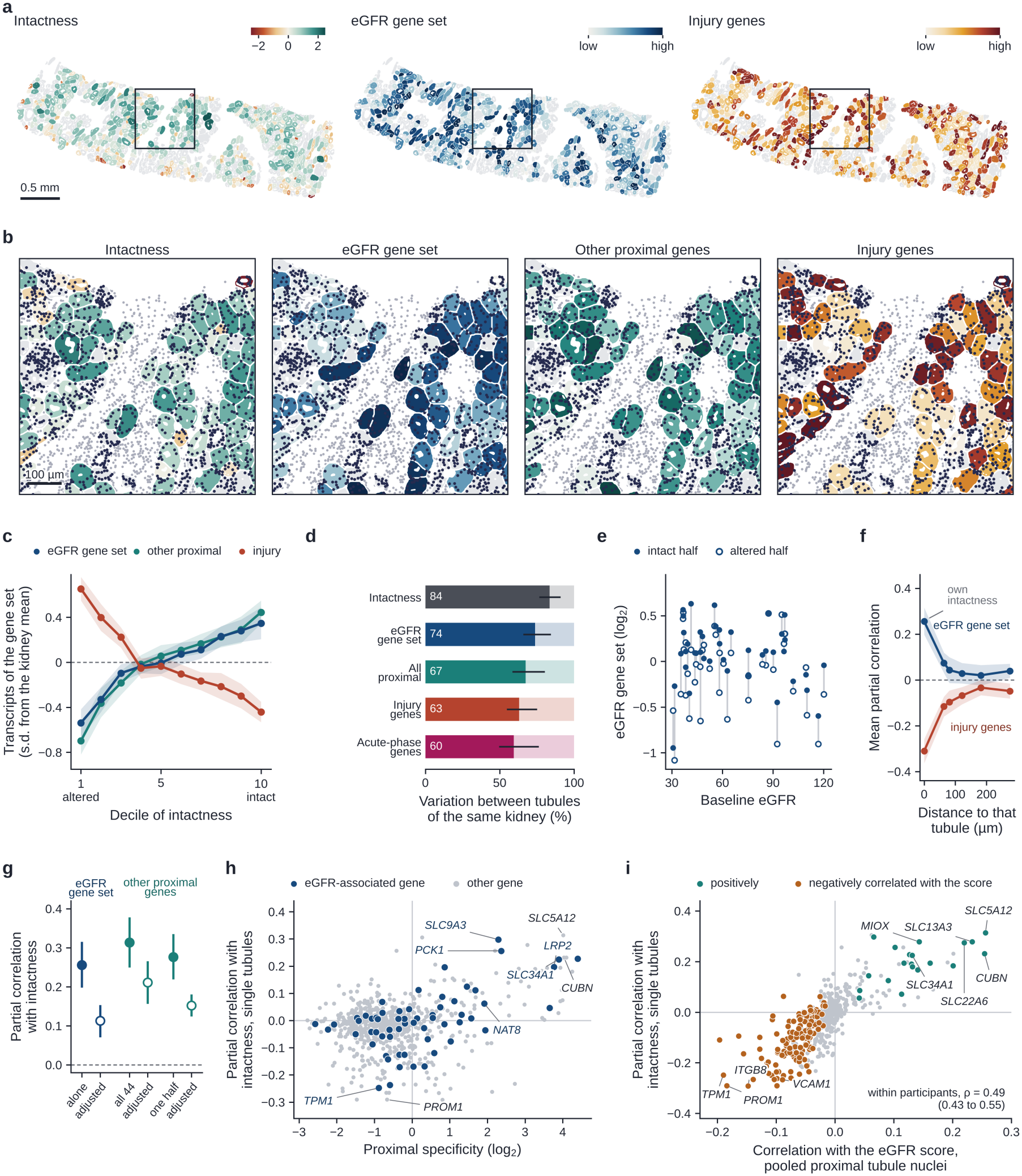
Loss of identity varies between tubules of the same kidney. **a**, A Xenium section with proximal tubules coloured by intactness and by the proportions of transcripts from the eGFR gene set and from injury genes; grey, other tubules. **b**, Region marked in **a**, also coloured by the other proximal genes. Dots, cells; dark, cells assigned to a tubule. **c**, Proportion of transcripts from three gene sets by decile of intactness, in standard deviations from the mean of the kidney (means over 41 participants). **d**, Variation in intactness and in log-transformed transcript proportions between tubules of the same kidney (dark) and between participants (pale), adjusted for the gene panel. All proximal genes include the eGFR gene set. **e**, Expression of the eGFR gene set in the more intact and the more altered half of the proximal tubules of each kidney (lines), relative to the mean of the gene panel, versus baseline eGFR. **f**, Partial rank correlation of two gene sets in a tubule with the intactness of the same tubule (distance 0) and of other proximal tubules, by median distance. **g**, Partial correlation with intactness of the eGFR gene set (10 genes), the 44 other proximal genes and random halves of these genes, each alone and adjusted for the other gene set or half. **h**, Proximal specificity and mean partial correlation with intactness of 703 genes. Blue, genes associated with eGFR (*n* = 60, *Z* > 4.35), 10 of which also met the criterion of proximal specificity. **i**, Mean correlation with intactness in single tubules versus correlation with the eGFR score in pooled nuclei for 517 genes. Value, rank correlation across genes within participants, adjusted for expression in the proximal tubule (mean over 41 participants, 95% CI). Bands and bars, 95% CI.

In single tubules, intactness was positively correlated with the proportion of transcripts from ten proximally enriched eGFR-associated genes (eGFR gene set; mean within-participant *ρ* = 0.26, 95% CI 0.20–0.32, *P* = 5.8 × 10^−10^), and negatively correlated with the proportion of injury-gene transcripts (*ρ* = −0.31). Both proportions changed gradually with intactness (Fig. 7c and Supplementary Fig. 18).

Differences between tubules of the same kidney accounted for 84% (95% CI 77–91%) of the variation in intactness and 74% (66–84%) of the variation in expression of the eGFR gene set (Fig. 7d). The eGFR gene set was more highly expressed in the more intact half of the tubules in 33 of 41 kidneys, and its expression in this half was not significantly correlated with baseline eGFR (*ρ* = −0.16, 95% CI −0.50 to 0.19; Fig. 7e). After exclusion of AKI, however, lower eGFR was associated with higher expression of injury genes in both halves (*ρ* = −0.55 and −0.50; Supplementary Fig. 19f). Across all participants, lower eGFR was also associated with a larger diameter of proximal tubules (*ρ* = −0.36, 95% CI −0.61 to −0.07), but this association was not significant after exclusion of AKI (*ρ* = −0.30, 95% CI −0.60 to 0.06; Supplementary Fig. 19g).

Gene expression was related mainly to the morphology of the tubule itself and only weakly to that of the nearest proximal tubule (*ρ* = 0.07; Fig. 7f). Intactness was also correlated with the expression of 44 other proximal genes (*ρ* = 0.31), and each gene set retained part of its correlation after adjustment for the other (Fig. 7g). Across 703 genes, the correlation with intactness increased with proximal tubule specificity (standardized *β* = 0.33) but not significantly with the strength of the association with eGFR (*β* = 0.03, 95% CI −0.04 to 0.10; Fig. 7h). In addition, genes that were positively correlated with the eGFR score in nuclei were more highly expressed in intact tubules, and negatively correlated genes in altered tubules (mean within-participant *ρ* = 0.49, 95% CI 0.43–0.55; Fig. 7i). These findings indicate that tubule morphology reflects proximal tubule identity.

A model trained on stained images predicted the expression of the positively correlated genes in held-out participants (mean *ρ* = 0.48), consistent with a recent study^46^, and in sections from six other laboratories (*ρ* = 0.27; Supplementary Figs. 20 and 21). Across participants, mean intactness was not significantly correlated with the proportion of injured nuclei (*ρ* = −0.15, *P* = 0.18), and the expression of eGFR-associated genes in donor kidneys was not associated with delayed graft function (area under the curve 0.50, 95% CI 0.41–0.59; Supplementary Figs. 22–24 and Supplementary Table 3). In simulated 55-µm spots, the correlation of the eGFR gene set with intactness was weaker than in single tubules (Supplementary Fig. 25). Thus, the expression of eGFR-associated genes varied mainly between tubules of the same kidney and declined with their proximal identity.

## Discussion

This study shows that tubular injury reduces the expression of genes that define nephron segments, including genes that cause inherited tubulopathies and genes associated with kidney function. In failed repair, half of the tubulopathy genes tested were downregulated at least twofold, a frequency similar to that of genes matched for expression and segment specificity, which suggests that disease genes are affected as part of a general loss of segment identity. Downregulation of individual transporters has been described after ischaemia in rats^20^ and in acquired Fanconi syndrome^47^, but the extent of this effect across the genes of inherited tubular disease has remained unclear. The expression of eGFR-associated genes also declined with proximal tubule identity in nearly all participants.

These changes may have functional consequences beyond a reduction in glomerular filtration. For example, patients hospitalized with COVID-19 can develop urinary loss of low-molecular-weight proteins, amino acids, urate and phosphate, together with a loss of megalin from the proximal tubule^48^. The downregulation of *CUBN*, *LRP2*, *SLC6A19*, *SLC22A12* and *SLC34A1* in the present study suggests that similar defects may occur in other forms of kidney injury. Likewise, the reduced expression of *SLC12A1*, *SLC12A3* and *TRPM6* suggests impaired reabsorption of sodium and magnesium in the distal nephron. These predictions could be tested by measuring urinary solutes in patients who undergo kidney biopsy.

The direction of the response to injury provides information on the cellular context in which genes at eGFR loci may act. Downregulated genes, such as *LRP2* and *WDR72*, are expressed in differentiated tubule cells, and variants at these loci may influence normal tubular function. Upregulated genes, such as *TPM1*, *AHR* and *NFKB2*, may instead influence the response to injury. In support of this possibility, ELF3, the effector of another eGFR locus, promotes inflammation in injured proximal tubules of mice through non-canonical NF-κB signalling^49^, a pathway that includes NFKB2. At five of 248 loci, genes were correlated with the eGFR score in opposite directions, and identification of the effector gene is therefore required to assign these loci to a cell state. Regulatory variants may also have state-dependent effects, because variants at eGFR loci disrupt binding motifs of HNF4A in the proximal tubule and of ESRRB in the loop of Henle^10^, and the expression of both transcription factors was reduced in injured cells. Differences in GWAS-derived expression scores between kidney diseases^50^ may likewise reflect the proportion of dedifferentiated cells rather than inherited susceptibility.

According to the intact nephron hypothesis, the function of a diseased kidney is maintained by a reduced number of normally functioning nephrons^25^. The present results are partly consistent with this hypothesis. Lower eGFR was associated with a larger proportion of failed-repair proximal tubule nuclei but not with the expression of eGFR-associated genes in reference nuclei, and intact and altered tubules were found within the same kidney. In mice, a subset of injured tubules similarly expresses VCAM1 and undergoes atrophy, whereas neighbouring uninjured tubules are preserved^51^. However, morphologically intact tubules were also altered. After exclusion of AKI, lower eGFR was associated with higher expression of injury genes in these tubules. Across all participants, lower eGFR was also associated with larger proximal tubules, in line with the association between nephron enlargement and CKD progression^52^.

AKI was additionally characterized by an acute-phase response that was correlated across epithelial cell types and extended to reference cells, as reported previously for this atlas^33^, which suggests a stimulus that affects the entire kidney. In mice, endotoxin induces immune genes and reduces the expression of transport genes in epithelial cells^53^. Distal segments are the main source of *LCN2* in mice and in human biopsies^34,54^, and a quarter of *LCN2* transcripts in AKI originated from reference cells. Urinary NGAL may therefore reflect a nephron-wide response in addition to the number of injured cells.

In CKD, failed-repair cells accumulated in the TAL and were associated with fibrosis, consistent with previous reports^13,55^. *EGF* expression was no longer associated with eGFR after adjustment for the proportion of these cells. Urinary EGF correlates with intrarenal *EGF* expression^35^ and reflects distal tubular mass, as its decrease after kidney donation correlates with the reduction in kidney volume^56^. In KPMP participants, Fallegger et al.^33^ associated lower urinary EGF with a multicellular programme of chronic kidney injury and reported lower *EGF* expression in adaptive and failed-repair TAL cells than in healthy TAL cells. The present study extends these findings by directly relating urinary EGF to the proportion of failed-repair TAL nuclei in two non-overlapping groups of participants. This association persisted after adjustment for baseline eGFR and IFTA, suggesting that epithelial cell state may contribute to variation in urinary EGF in addition to tubular mass. Whether the association is specific to the TAL remains uncertain, because *EGF* is also expressed in the distal convoluted tubule and the association did not differ significantly from that with proximal tubule failed repair (Supplementary Fig. 26).

This study has several limitations. Biopsies were obtained at a single time point, which precludes conclusions about the sequence of cell states and causality. Gene expression was measured at the RNA level. Urinary protein measurements do not assess solute transport directly, and neither transport activity nor rates of urinary protein excretion were quantified; a clinical tubulopathy can therefore not be inferred. Collection dates were not available for urine analysed by SomaScan, and urine analysed by MSD was collected up to 41 days before biopsy. Cell states were defined by gene expression, which may obscure variation within a state. Single tubules were analysed in 41 participants of one consortium, and moderate correlations with eGFR cannot be excluded. Most reference tissue was obtained during surgery (Supplementary Fig. 2b), and the cohorts with follow-up were small. Validation in independent cohorts will therefore be required.

In summary, tubular injury reduced the expression of segment-specific genes, many of which cause inherited tubulopathies or are associated with kidney function. Restoration of HNF4A, which maintains proximal identity in adult mice^57^ and increases the expression of transport genes in cultured human cells^24^, could be used to test whether cell identity controls the expression of these genes. The combination of genotypes with cell-state-resolved expression data will be required to determine whether the effects of kidney function variants differ between differentiated and injured tubule cells.

## Methods

### Ethics and human data

Published or openly available data and tissue images without direct identifiers were analysed. No participants were recruited and no samples were collected for this study. Participants of the Kidney Precision Medicine Project (KPMP) provided informed consent under a protocol approved by the single institutional review board of the consortium at the University of Washington (IRB 20190213)^13^. Ethical approval and consent for the other datasets are described in the original publications (Supplementary Table 4).

### Study design

The participant was the unit of analysis, except for kidneys in the transplantation analyses, sections in the external Visium datasets and genes where stated. All participants who met the thresholds stated below for nuclei, molecules, cells or transcripts were included. *P* values of the five tests in Supplementary Table 3 were corrected together by the Holm method, as were those of the two SomaScan tests in Supplementary Table 5.

### Participants and clinical data

The Human Kidney Atlas 2.0^14^ contains nuclei from 223 participants. Conditions were compared among the 155 participants with needle or transplant biopsies, because reference nephrectomies are obtained differently from biopsies of patients. These participants comprised 34 donors of reference tissue (median age 45 years, range 15–75; 14 male, 20 female) and 121 patients: 11 with diabetes without kidney disease (55, 35–75; 6 male, 5 female), 50 with diabetic kidney disease (65, 35–75; 28 male, 22 female), 22 with hypertensive kidney disease (65, 45–75; 13 male, 9 female) and 38 with AKI (55, 25–75; 25 male, 13 female). Ages are published in classes and are given as class midpoints. Sex is reported as recorded in the atlas. Associations were not tested separately by sex, and race and ethnicity were not analysed. Visium and Xenium sections, periodic acid–Schiff (PAS) slides, clinical data, histological scores and urinary measurements were obtained from KPMP^58^. Baseline eGFR was used throughout; in AKI, this value predates the event. Baseline eGFR is one of the enrolment criteria of KPMP. The interstitial fibrosis and tubular atrophy (IFTA) score is the mean of the scores for the two components.

### Cell types and states

Published annotations of nuclei were used^14^. Tubule nuclei were grouped into proximal tubule, descending and ascending thin limb, TAL, distal convoluted tubule, connecting tubule, principal cells and intercalated cells, and into reference, adaptive, failed-repair, degenerative and cycling states. Adaptive and failed-repair nuclei were classified as injured. The degenerative state and the adaptive annotation of the descending thin limb were associated with cytoplasmic RNA content (Supplementary Fig. 1a,b). Comparisons between segments were therefore restricted to the proximal tubule, TAL, distal convoluted tubule and connecting tubule.

### Analysis of state proportions

State proportions were calculated relative to all nuclei of a segment in participants with at least 50 nuclei of that segment and were compared between conditions with Wilcoxon rank-sum tests. FDRs were calculated across all segments, states and comparisons. In a sensitivity analysis, logit-transformed proportions were modelled as a function of condition, age, sex and assay with robust standard errors. Of 28 comparisons of adaptive and failed-repair proportions among patients, 26 gave the same result at FDR < 0.05. The two exceptions, failed repair in AKI versus DM-R in the proximal tubule and TAL, were significant only without covariates. In the proximal tubule, TAL, distal convoluted tubule and connecting tubule, neither state differed significantly between diabetic and hypertensive kidney disease (FDR ≥ 0.31).

### Differential expression between states

Raw counts were summed by participant and cell annotation. Injured nuclei were compared with reference nuclei of the same part of the segment and the same participant if both groups contained at least 20 nuclei and 50,000 molecules. If the annotation of injured nuclei did not specify a part of the segment, all reference nuclei of the segment were used and weighted by the number of injured nuclei assigned to each part. Profiles were normalized with the trimmed mean of M values^59^. Because injured states contained fewer nuclei and low counts bias log-transformed values, reference expression was evaluated at the sequencing depth of the injured nuclei as the expected log2 of a Poisson count plus 0.5. Changes were tested across participants with moderated one-sample *t* tests^60^. To exclude ambient RNA, genes were tested only if they reached 10 counts per million in one of the two groups and at least one tenth of the expression in the highest-expressing other cell type. Genes with FDR < 0.05 and at least a twofold difference in mean expression were considered differentially expressed.

To quantify sharing between segments, genes that changed at least twofold in any segment were counted as changed in each segment in which they differed in the same direction by at least 0.5 log2 units at FDR < 0.05. The 114 shared upregulated genes met this criterion in all four segments. Marker genes of a segment were defined by at least 25 counts per million in reference nuclei, at least four times the expression in any other tubule segment and at least twice the expression in any other cell type. The transcriptional distance between two segments of a participant was defined as one minus the correlation of log2 counts over the genes tested in either segment, after downsampling of all four profiles (two segments, reference and injured) to the same number of molecules. To determine whether changes depended on the condition, genes were selected in participants of all other conditions and evaluated in the excluded condition. The comparison of states was repeated in 348,984 cells of 112 atlas participants profiled by single-cell RNA sequencing, after removal of the trend with the ratio of whole cells to nuclei in reference cells. Marker genes and participants with both preparations indicated that the annotations of adaptive and failed-repair TAL in these cells were reversed relative to those in nuclei, and the two annotations were therefore exchanged (Supplementary Fig. 8b).

### Genes of inherited tubulopathies

The 57 genes listed as causes of tubulopathies in two reviews^1,2^ were assigned to the segment in which they act (24 to the proximal tubule, 11 to the TAL, 15 to the distal convoluted tubule and 7 to the connecting tubule) and were evaluated in the comparison of injured with reference nuclei of that segment. Expression was sufficient for 55 genes in the adaptive state and 49 genes in failed repair, which was not tested in the connecting tubule. The number of genes downregulated at least twofold was compared with its exact distribution under random selection of the same number of genes from all genes tested in each segment, and with 10,000 gene sets matched for expression in the segment and for segment specificity (difference from the mean expression in the other cell types). Both comparisons were one-sided and tested whether more disease genes were downregulated than expected. Of ten nephropathy genes with both common regulatory and rare coding variants^10^, seven are involved in proximal tubule transport or metabolism and three in polycystic kidney disease.

### Independent single-nucleus datasets

Two external datasets were analysed: GSE210622^17^ (Berlin), with nuclei from eight individuals who died with AKI and four controls, and GSE211785^32^ (Philadelphia), with nuclei from 17 and whole cells from 26 individuals with or without CKD. Published segment annotations were used. Because the two datasets do not share state annotations, nuclei were ranked by an injury score, defined as the mean scaled expression of genes upregulated minus that of genes downregulated in adaptive nuclei of the atlas. The score was calculated from a random half of all genes. In each individual with at least 100 nuclei of a segment, the 20% of nuclei with the highest and the 50% with the lowest scores were compared as described above, and changes were evaluated only in the other half of the genes. The two halves were then exchanged. Random gene sets of the same size and expression level served as controls.

### Differential expression by condition

For each segment, the log2 expression of a gene in a participant was modelled as a function of condition, age, sex, assay and sequencing depth with moderated *t* tests^60^ in participants with at least 20 nuclei and 50,000 molecules. Comparisons were restricted to patients, with DM-R as the control group, because reference tissue differed from patient biopsies in the expression of glucocorticoid-induced and immediate early genes (Supplementary Fig. 2b). CKD denotes the mean of diabetic and hypertensive kidney disease. To adjust for cell composition, the logit-transformed proportions of adaptive, failed-repair, degenerative and cycling nuclei were included as covariates.

### Acute-phase gene programme

The acute-phase programme comprises genes with higher expression in AKI than in CKD in each of four comparisons (adaptive and failed-repair nuclei of the proximal tubule and of the TAL), with FDR < 0.05 in at least one comparison in each segment. Genes associated with cytoplasmic RNA content were excluded. Of 8,801 genes tested in all four comparisons, 41 met these criteria. The acute-phase expression of a participant was defined as the mean log2 expression of these genes by cell type and state, relative to participants with CKD. To avoid circularity, genes were selected in nine tenths of the patients and scored in the remaining tenth, stratified by condition and repeated 20 times with new partitions. The number of selected genes was fixed at 41, because smaller numbers of participants yield fewer genes at a fixed FDR (Supplementary Methods).

To estimate the difference between AKI and CKD that remained after adjustment for both RNA measures, the logit-transformed proportions of the four states and the held-out acute-phase expression in the other cell types of the same participant were included as covariates. Genes selected in any partition were excluded from the counts. The remaining magnitude was calculated as the projection of the adjusted onto the unadjusted differences over the genes that differed before adjustment. Programmes selected after permutation of the AKI and CKD labels and random gene sets of the same expression level (200 each) served as controls.

### Cellular origin of marker transcripts

In participants with AKI and at least 500 tubule nuclei (*n* = 35), transcripts of *LCN2*, *SERPINA3* and *HAVCR1* were assigned to cell states and segments, and percentages were averaged over participants with at least ten transcripts of the gene. Ambient RNA in reference nuclei of a segment was estimated from genes that are not transcribed in that segment (*UMOD* and *SLC12A1* for the proximal tubule; *CUBN*, *SLC5A12* and *SLC34A1* for the other segments), relative to their level in the pooled RNA of all nuclei of the participant. The expected number of ambient transcripts of each marker was subtracted from the reference nuclei.

### Prediction of gene expression

Ten-fold cross-validation, repeated 20 times and stratified by condition, was used to determine how accurately the expression of a segment can be predicted from two RNA measures: the logit-transformed proportion of injured nuclei in that segment and the acute-phase expression in the other segments. The log2 expression of each gene was modelled as a function of age, sex, assay and sequencing depth of the target segment, together with one RNA measure, both measures, the diagnosis, or all three. In an additional model, the proportion of injured nuclei was also obtained from the other segments, so that sequencing depth was the only predictor measured in the target segment. Filtering of expressed genes, selection of the acute-phase genes and their exclusion from the predicted genes, imputation of missing ages and estimation of all coefficients were performed in the training participants of each fold. The reduction in prediction error was calculated as the reduction in the summed squared error, scaled by the residual variance of the covariate model, relative to the model with covariates only. Errors of held-out participants were compared with Wilcoxon signed-rank tests. When all remaining preprocessing steps were also restricted to participants outside the test fold, no value changed by more than 0.16 percentage points (Supplementary Methods). Cell annotations had been derived from all nuclei of the atlas and were not independent of the held-out participants.

Coefficients estimated in the atlas were applied without modification to group differences in the two external datasets, with the proportion of injured cells estimated from RNA. Baseline eGFR, albuminuria, fibrosis and inflammation were predicted by the same approach from age and sex together with the diagnosis, the two RNA measures or both (Supplementary Methods).

### Failed-repair indices and outcome

For bulk RNA and data without state annotations, an index of failed repair was constructed that is independent of the proportion of TAL cells in a sample. The centred log2 expression of marker genes of reference TAL (18 genes) was projected onto the centred change of these genes in failed-repair TAL. A proximal tubule index was constructed in the same way (226 genes). A second pair of indices with less stringent marker criteria (43 and 497 genes) gave consistent results. In participants with Visium sections but no nuclei, the combined proportion of adaptive and failed-repair TAL was estimated by deconvolution of the TAL RNA of their spots (Supplementary Methods). External data comprised the Philadelphia dataset and bulk RNA from GSE175759^61^ and GSE137570^39^.

Eight cohorts with one biopsy per participant and recorded outcomes were analysed in three groups: native kidney disease (GSE137570^39^, GSE45980 and GSE60860^38^), transplant biopsies (GSE21374^40^, GSE181757^41^ and GSE57387^42^) and donor kidneys before transplantation (GSE147451^62^ and GSE54888, for which a related study is cited^63^). Concordance was defined as the probability that, of two participants whose outcomes can be ordered, the participant with the adverse outcome has the higher index. Standard errors were obtained from 4,000 bootstrap samples of participants, and cohorts were combined in random-effects models. The two indices were compared directly by the difference in concordance in the same bootstrap samples (10,000 draws) and in joint models with both indices scaled to one standard deviation (logistic regression, or a Cox model for time to graft failure in GSE21374). A related proximal injury index had previously been found to be associated with outcomes in these cohorts (Supplementary Fig. 24f,g), and the result for the proximal index is therefore not independent of that observation.

### Urinary proteins and failed repair

Urinary proteins were analysed in KPMP participants of the cohorts shown in Fig. 4e (TAL) and Fig. 6g (proximal tubule), linked by participant identifier. The proportion of failed-repair nuclei was calculated relative to all nuclei of the segment. Relative protein signals in spot urine collected at enrolment were measured with the aptamer-based SomaScan assay at a fixed input of 75 µg of urinary protein (KPMP release of October 2026). Signals after adaptive normalization by maximum likelihood (ANMLNormalized layer) were analysed for extracellular EGF (probe 5509-7) and retinol-binding protein 4 (RBP4; probe 15633-6) in samples that passed quality control. In the MSD data (KPMP release of December 2026), the EGF concentration was divided by the creatinine concentration of the same urine specimen and expressed in pg mg^−1^. No participant had EGF measurements from both assays. Cohort selection is described in the Supplementary Methods.

Log2-transformed urinary measures were modelled by linear regression as a function of the proportion of failed-repair nuclei, in units of 10 percentage points, and baseline eGFR. Standard errors were calculated with the HC3 estimator, and confidence intervals and two-sided *P* values were based on the *t* distribution rather than on bootstrap samples. Regression coefficients *β* and their confidence limits were converted to percentage differences as 100 × (2*^β^* − 1). *P* values of the two SomaScan tests, EGF with TAL failed repair and RBP4 with proximal tubule failed repair, were corrected together by the Holm method. The association of EGF with TAL failed repair was then examined separately in the participants with MSD data. Models with additional covariates were compared with models without them in the same participants.

### Gene Ontology analysis

Biological process terms with 15–300 tested genes^30,31^ were analysed with camera^64^, a competitive gene set test that accounts for inter-gene correlation (0.01), based on the moderated statistics after removal of their trend with the ratio of whole cells to nuclei.

### Ligand–receptor and neighbour analysis

Candidate interactions were defined as ligand–receptor pairs of CellChatDB^65^, as distributed with LIANA^66^ (1,912 pairs), in which the ligand or receptor gene was differentially expressed in injured tubules and the partner gene was expressed at 25 counts per million or more in fibroblasts, muscle cells and pericytes, endothelial cells, myeloid cells or lymphoid cells. Protein complexes were represented by their lowest-expressed subunit. The abundance of each ligand in a biopsy, in transcripts per million, was compared between conditions in linear models with condition, age, sex and assay as covariates and robust standard errors, with and without the logit-transformed proportions of the five partner-cell classes.

In Xenium sections, cells outside tubules were assigned to every tubule whose outline was located within 25 µm. The number of cells per 100 µm of tubule perimeter was correlated by rank with the proportion of the tubule’s transcripts from six injury genes (*VCAM1*, *HAVCR1*, *PROM1*, *ITGB8*, *CDH6* and *SOX4*), adjusted for the logarithm of the transcript count and, in a second model, for injury-gene expression in the nearest other proximal tubule. In Visium sections, the injured proportion of the tubule RNA of a spot was correlated with the mean proportion of each cell type in at least four of its six neighbouring spots, adjusted for the numbers of molecules, the amount of tubule RNA and the proportions of five cell types in the spot itself. Correlations of ligands with their receptors in neighbouring spots were compared with 5,000 random assignments of the ligands. Two-sided *P* values were calculated as the number of assignments with a mean at least as far from zero as the observed mean, plus one, divided by 5,001.

### GWAS gene sets

Gene-level associations were calculated with MAGMA 1.10^67^ in a previous study^50^ from published summary statistics for eGFR based on creatinine, eGFR based on cystatin C and blood urea nitrogen^4^, urine albumin-to-creatinine ratio^68^, CKD^3^, acute and diabetic kidney disease in FinnGen^69^, type 2 diabetes^70^ and IgA nephropathy^71^, with the European reference panel of the 1000 Genomes Project. Gene boundaries were extended by 10 kb for the first three traits and were not extended for the other traits. The alternative setting identified the same five trait–cell type pairs in Fig. 6a (seven traits examined; Supplementary Methods). The gene set of a trait comprised the 1,000 genes with the highest gene-level *Z* scores, weighted by *Z*, as in scDRS^45^. The 74 traits of the scDRS release were used as comparison traits, of which 68 are unrelated to the kidney. Genome-wide significance of a gene was defined as *P* < 0.05 after Bonferroni correction (*Z* > 4.55 for eGFR; 1,135 of 18,263 genes). A fixed threshold of *Z* > 4.35 was used in the analyses of single tubules and where stated.

### Expression scores and control genes

Expression scores were calculated according to scDRS^45^ as the mean log-normalized expression of the genes in a set, weighted by association and technical variance, minus the mean of control sets matched for mean expression and expression variance. Mean scores of reference and adaptive nuclei were compared within participants with at least 20 nuclei of each state. Because the correlation of a gene with this score depended on its sequence (Supplementary Fig. 13a–c), 1,000 additional control sets were drawn from the 100 nearest genes in mean, variance, GC content^72^, length and gene density. The enrichment of a trait in a cell type was defined as its *z* score relative to these sets in the mean profile of reference nuclei, averaged over participants. The HLA region (chromosome 6, 25–34 Mb) was excluded for all traits in Fig. 6a. Enrichment was marked if *z* ≥ 2 and if the value exceeded that of at least 95% of the 68 unrelated traits in nuclei; filled symbols indicate *z* ≥ 2 also in whole cells.

To quantify the decline with injury, the excess expression of eGFR-associated genes over sequence-matched genes was compared between reference and injured proximal tubule nuclei of the same participant. This change was then compared with that of 1,000 sets of other genes additionally matched for expression and specificity in the proximal tubule. The ratio of the two changes describes their relative size and is not an estimate of mediation.

### Genes correlated with the eGFR score

In each participant with at least 100 proximal tubule nuclei, the log-normalized expression of each gene was correlated with the eGFR score across nuclei, adjusted for the number of molecules and the mitochondrial fraction. All genes on the chromosome of the tested gene were excluded from the score. Reference, adaptive and failed-repair nuclei were pooled to retain variation between states (295,165 nuclei of 192 participants). Correlations were Fisher *z*-transformed, averaged over participants with equal weight and tested against zero with one-sample *t* tests. Genes were selected at FDR < 0.01 and a concordant difference in expression of at least 1.5-fold between the highest and lowest quintiles of nuclei by score. A second gene list was generated within reference nuclei (223,515 nuclei of 178 participants), with adjustment for fine cell annotations, and required the same direction in reference whole cells and in both external single-nucleus datasets. To determine the contribution of cell states, the pooled analysis was repeated after subtraction of the mean of each fine cell annotation within each participant. The correlations displayed in Fig. 6c,d were additionally adjusted for the mean score of the 74 comparison traits (Supplementary Methods).

To determine the extent to which these correlations depend on gene properties, they were predicted out of fold (gradient boosting, ten folds) from expression in the proximal tubule and other cell types, GC content, length and gene density, with and without the change in injured tubules. The frequency of eGFR-associated genes among the positively correlated genes was compared with that in 2,000 random draws of genes matched for expression, proximal specificity and sequence, and was 5.5% compared with 10.5% expected in the pooled list (163 genes, *P* = 0.032) and 12.0% compared with 11.3% in the reference list (316 genes, *P* = 0.74). Genes with genome-wide significance were merged into loci if they were located within 500 kb of each other. A locus was assigned to a direction if it contained a correlated gene of either list; counts for each list are provided in Supplementary Data 1.

### eGFR-associated genes in injured nuclei

Genes associated with eGFR (*Z* > 4.35) were counted among the genes tested in adaptive or failed-repair proximal tubule. An association was considered supported if the gene was also associated with eGFR based on cystatin C or with blood urea nitrogen after Bonferroni correction for the 695 genes tested in either state. The frequency of downregulated genes was compared with that among genes without association by Fisher’s exact test. Across patients with biopsies, excluding donors of reference tissue, baseline eGFR was correlated by rank with the proportion of failed-repair nuclei in the proximal tubule (at least 50 nuclei) and with the mean eGFR score of reference, adaptive and failed-repair nuclei (at least 20 nuclei of the state).

### Visium sections and tubule morphology

All 204 openly available KPMP Visium sections (203 participants, 166,552 spots under tissue) were analysed. Tubules were segmented on full-resolution haematoxylin and eosin images with Cellpose^73,74^, applied to a map of the cytoplasm, and segmentation was inspected visually. Ten features were measured for each tubule: diameter, area, epithelial height, lumen fraction, elongation, irregularity, nuclear density, nuclear size, and density and granularity of the eosin stain. Morphological intactness was defined as the first principal component of these features, derived without RNA data from 134,197 tubules and fixed for all subsequent analyses. The cell composition of spots was estimated from single-cell profiles of the atlas with a Poisson-type model similar to RCTD^75^.

### Tubule morphology and graft function

Five tests are listed in Supplementary Table 3. Test 1 examined the partial rank correlation between intactness and the eGFR score within sections, in spots with at least 20% proximal tubule RNA, adjusted for cell composition and molecule count, in a randomly selected validation half of the participants. Test 2 compared the correlation for eGFR in all participants with those of the 74 comparison traits. Test 3 related the correlation of each gene with intactness to its gene-level association with eGFR. Test 4 correlated the mean intactness of cortical tubules on PAS slides with the proportion of injured proximal tubule nuclei of the same participant. Test 5 examined whether the expression of 68 proximally enriched eGFR-associated genes in donor-kidney biopsies differed with delayed graft function in five datasets^63,76–79^, which were combined in a random-effects model. Details are provided in the Supplementary Methods.

### Single tubules in Xenium sections

KPMP Xenium sections (two panels of 480 genes) were aligned with the stained image of the same slide based on the pattern of nuclei. Sections were included if the median distance from a cell centroid to the nearest stained nucleus was at most half of that after a random shift. Of 60 images, 45 met this criterion, and 41 of these contained at least 30 proximal tubules. Tubules were segmented and scored as in Visium sections. Each tubule was assigned the transcripts of all cells with a centroid within its outline and was classified by the lineage with the largest proportion in a fit of single-cell profiles. Proximal tubules with at least five cells and 200 transcripts were analysed.

The eGFR gene set comprised genes on the panels that were associated with eGFR ( *Z* > 4.35) and whose expression in the proximal tubule exceeded the mean of all cell types by more than 1.5 log2 units (10 genes; 6 and 7 on the two panels). The other proximal genes met only the second criterion, and injury genes were excluded (44 genes; 34 and 22). Within each section, the partial rank correlation of intactness with the proportion of a tubule’s transcripts from a gene set was calculated, adjusted for the number of transcripts and the proportion of other lineages, and was tested across participants.

### Specificity for eGFR-associated genes

To compare the two gene sets, the proportion of transcripts of each set was included as a covariate in the correlation of the other. Because both proportions are based on few transcripts, some correlation remains even when one part of a gene set is adjusted for the rest of the same set. The other proximal genes were therefore randomly divided into halves, each adjusted for the other, and random subsets of the same size as the eGFR gene set were adjusted for the remaining genes (200 draws per section; difference between the eGFR gene set and these subsets 0.01, 95% CI −0.03 to 0.05). For single genes, the mean partial correlation of expression with intactness was regressed on proximal specificity and gene-level association with eGFR across the 703 genes that could be evaluated in at least ten participants, with standardized variables and robust standard errors. *R*^2^ was 0.1131 with proximal specificity alone and 0.1140 with both variables. The correlations of genes with intactness were also compared within each participant, by partial rank correlation across genes, with their association with eGFR and with their correlation with the eGFR score in pooled nuclei.

### Variation within and between kidneys

The variance of intactness among single tubules was partitioned into components within and between participants with a one-way random-effects model, after the ten features had been scaled jointly for all sections. For gene sets, the logarithm of the proportion of transcripts was used, and counting noise was subtracted (Supplementary Methods). Differences between the two gene panels were removed. The proximal tubules of each kidney were divided at the median intactness, and the mean expression of a gene set in each half was correlated by rank with baseline eGFR. These correlations were repeated after exclusion of participants with AKI, whose baseline eGFR predates the event. The similarity of neighbouring tubules was assessed by the partial rank correlation between each proximal tubule and its nearest, second, third, fifth and tenth nearest other proximal tubule.

### Simulated spots and matched tubules

Xenium sections were sampled with discs of 20–300 µm in diameter, which were placed on a grid or centred on tubules. Discs were included if they contained at least 50 transcripts, at least 20% of which originated from cells in proximal tubules, and if at least 30% of their area was covered by segmented tubules. The intactness of a disc was the area-weighted mean of these tubules. In a second comparison, each proximal tubule was paired with one disc in which it contributed more transcripts than any other tubule, and both the whole tubule and the disc were compared with the intactness of that tubule. Both were then randomly downsampled to the smaller of their two transcript counts (50 draws). Discs centred on a tubule did not differ significantly from whole tubules at equal counts (difference −0.02, 95% CI −0.06 to 0.01; Supplementary Fig. 25h). When the intactness of a grid spot was calculated from proximal tubules only, the mean correlation was 0.04 (95% CI −0.005 to 0.090; Supplementary Fig. 25e).

### Models of the stained image

For each Visium spot, features of the surrounding 110-µm square were extracted with a ResNet-50 network pretrained on natural images, standardized within sections and used in ridge regression models that were trained in half of the participants and applied to the other half. A version for low-resolution images was trained on all KPMP participants and applied without modification to 38 sections from six other laboratories^80–84^ (Supplementary Methods).

### Statistics and reproducibility

Tests were two-sided, except for the two comparisons of inherited tubulopathy genes with other genes (Fig. 2h), which were one-sided. Unless stated otherwise, intervals are 95% percentile intervals from bootstrap samples of participants. Partial rank correlations were calculated as partial correlations of ranks. Mean within-participant correlations were tested with Wilcoxon signed-rank tests, and rank correlations across participants were tested by permutation or, for the TAL, with the *t* approximation. The smallest *P* value obtainable by permutation was 5 × 10^−5^, reported as *P* < 10^−4^. FDRs were calculated with the Benjamini–Hochberg method. *P* values are unadjusted unless an FDR or a correction is stated. No statistical method was used to predetermine sample size. Participants, nuclei, spots and tubules that did not meet the stated thresholds were excluded. Randomization and blinding were not applicable to these openly available data. Exact sample sizes, estimates and *P* values are provided in Supplementary Data 1 and 2.

## Data Availability

All data analysed in this study are openly available online. The Human Kidney Atlas 2.0 and the first human kidney atlas are available from CZ CELLxGENE Discover (collections 9c9d04c4-8899-417f-bb6f-6107dcadf14f and bcb61471-2a44-4d00-a0af-ff085512674c). Data of the Kidney Precision Medicine Project are available at https://atlas.kpmp.org/repository/. Datasets from the Gene Expression Omnibus are available under the accession numbers GSE21374, GSE37838, GSE43974, GSE45980, GSE54888, GSE57387, GSE60860, GSE90861, GSE137570, GSE147451, GSE151302, GSE175759, GSE181757, GSE197626, GSE210622, GSE211785, GSE215108, GSE226533, GSE228169, GSE250138, GSE261545, GSE302677, GSE304669, GSE307817 and GSE333529. GWAS summary statistics are available from the CKDGen Consortium, FinnGen, the DIAGRAM Consortium, the Kiryluk Lab and the NHGRI-EBI GWAS Catalog. All data produced in the present work are contained in the manuscript and its supplementary files.

## Data availability

All data analysed in this study are openly available. The Human Kidney Atlas 2.0 and the first atlas were obtained from CZ CELLxGENE Discover (collections 9c9d04c4-8899-417f-bb6f-6107dcadf14f and bcb61471-2a44-4d00-a0af-ff085512674c). KPMP data are available at https://www.kpmp.org. Urinary measurements were taken from the SomaScan release of October 2026 and the MSD Biomarker and Central Lab releases of December 2026 (https://www.kpmp.org/available-data). Datasets from the Gene Expression Omnibus were obtained under the accession numbers GSE21374, GSE37838, GSE43974, GSE45980, GSE54888, GSE57387, GSE60860, GSE90861, GSE137570, GSE147451, GSE151302, GSE175759, GSE181757, GSE197626, GSE210622, GSE211785, GSE215108, GSE226533, GSE228169, GSE250138, GSE261545, GSE302677, GSE304669, GSE307817 and GSE333529. The sources of GWAS summary statistics and all other resources are listed in Supplementary Table 4. The data underlying the figures are provided in Supplementary Data 2.

## Code availability

The code used for the analyses and figures, with its run order and software versions, is provided in Supplementary Data 2 and will be deposited.

## Acknowledgements

The results here are in whole or part based upon data generated by the Kidney Precision Medicine Project. Accessed December 24 and 27, 2026. https://www.kpmp.org. KPMP is funded by the following grants from the NIDDK: U01DK133081, U01DK133091, U01DK133092, U01DK133093, U01DK133095, U01DK133097, U01DK114866, U01DK114908, U01DK133090, U01DK133113, U01DK133766, U01DK133768, U01DK114907, U01DK114920, U01DK114923, U01DK114933, U24DK114886, UH3DK114926, UH3DK114861, UH3DK114915, and UH3DK114937.

## Author contributions

H.H. is the sole author and is responsible for all parts of this work.

## Additional information

**Supplementary information** is available for this paper. The Supplementary Information file contains Supplementary Methods, Supplementary Figs. 1–26, Supplementary Tables 1–5 and Supplementary References. Supplementary Data 1 (Excel file) contains the sample sizes, estimates and *P* values of the main comparisons, further results for kidney traits and literature evidence for candidate genes. Supplementary Data 2 contains the code, the result tables and the source data of all figures.

**Correspondence and requests for materials** should be addressed to Huiqian Hu.

