## Supplementary_information for "Single-cell and spatial profiling links kidney function genes to tubule identity in human kidney disease"


Huiqian Hu


**Contents**


Supplementary Methods
Supplementary References
Supplementary Figs. 1–26
Supplementary Table 1. Enrichment of trait-associated genes in kidney cell types
Supplementary Table 2. Associations with the eGFR expression score in proximal tubule nuclei
Supplementary Table 3. Tests of tubule morphology, gene expression and delayed graft function
Supplementary Table 4. Datasets, software and other resources
Supplementary Table 5. Urinary proteins and failed repair


#### Supplementary Methods

##### Differential expression and Gene Ontology analysis

To determine the changes expected from state proportions alone (Supplementary Fig. 2e), the mean profile of each state over all patients was weighted by the mean proportion of molecules from each state in the two conditions. The variation associated with state (or condition) was defined as the decrease in explained variance after removal of state (or condition) from a linear model with state, condition, age, sex, assay and sequencing depth, fitted to the reference, adaptive and failed-repair profiles of all patients (Supplementary Fig. 4d). In Supplementary Fig. 4b, terms that changed in at least one segment were restricted to those sharing less than 70% of their genes with a more significant term, and terms sharing at least 30% of their genes were connected. The axes of Fig. 2b are the first two principal components of mean log2 expression, excluding genes associated with cytoplasmic RNA. Transcription factors were defined as genes annotated with the Gene Ontology (GO) function DNA-binding transcription factor activity. Genes with fewer than 10 counts per million in a segment, or with a level attributable to ambient RNA, were considered unchanged in that segment. Thresholds were applied to unrounded values, and the classification of each gene in each segment is provided in Supplementary Data 2 (gene_decisions_adaptive.csv.gz). When five segments were considered, including the descending thin limb, upregulation was also shared by more segments than downregulation.

##### External single-nucleus datasets

In the Berlin dataset, one control individual was sampled at three time points after death, and these samples were pooled. One of the 18 individuals with nuclei in the Philadelphia dataset had too few nuclei for any comparison. This dataset is deposited as log-transformed counts per ten thousand. After back-transformation, whole counts were recovered in every nucleus by division by its smallest non-zero value, and their sums agreed with the totals reported by the authors ($r \geq 0.998$). Random control sets for the selection of nuclei were drawn 160 times. Differential expression in these datasets was defined by FDR < 0.05 and a 1.5-fold difference, because the contrast includes a mixture of states. Acute-phase expression was calculated in all nuclei of a segment and in the half of the nuclei with the lowest injury score, which was computed without genes of the programme. It was compared between groups with Welch’s $t$ test and, in the Berlin dataset, with all permutations of the 12 individuals. With the authors’ annotation of injured proximal tubule in the Philadelphia nuclei, 99% of the genes changed in the same direction as in the atlas.

#### Selection and evaluation of the acute-phase programme

In each training set, genes with the same sign in all four comparisons were ranked by the smaller of two values, the higher $t$ statistic of the two proximal tubule comparisons and the higher $t$ statistic of the two TAL comparisons. Applied to all participants, this ranking identified 35 of the 41 genes, whereas the criteria described in Methods identified all of them. In at least half of the 200 training sets, 32 of the 41 genes and seven additional genes were selected (Fig. 3d). The six comparisons in reference nuclei were corrected by the Holm method. In additional analyses, genes were selected in one of 50 random halves of the participants and evaluated in the other half, and genes were selected in the least injured nuclei of the Berlin dataset and evaluated in the patients of the atlas. Differences between AKI and CKD that were predicted with coefficients estimated in participants without AKI correlated with the observed differences across genes ($\rho$ = 0.32–0.42; Supplementary Fig. 7f).

Camera[1] was used to test whether genes of the programme differed more strongly than other genes in nuclei and whole cells that had not been used for its definition. In whole cells, AKI was compared with CKD, which is not subdivided in this part of the atlas, in participants with at least 20 cells, with adjustment for age, sex and sequencing depth. In Visium sections, spots with at least 60% tubule RNA were pooled by participant, and acute-phase expression was calculated as the mean log2 expression of genes with at least 10 counts per million. In spots with at least 30% proximal tubule RNA, the proportion of transcripts from the programme was compared with the cell composition of the six neighbouring spots, adjusted for the numbers of molecules, the amount of proximal tubule RNA and the proportions of five cell types, and additionally for the injured proportion.

#### Cross-validation with preprocessing restricted to the training data

In the cross-validation described in Methods, three preprocessing steps used data from outside the training folds: the cell-type profiles used to exclude transcripts of other cell types (reference nuclei of the entire atlas), the scaling of each library to the mean profile of all patients, and the list of genes associated with cytoplasmic RNA. The analysis was therefore repeated on the same partitions with profiles and gene list derived from the 102 atlas participants who were not among the patients and with libraries scaled to the mean profile of the training patients. When errors were averaged over genes that passed the filter in every fold, as in the first analysis, the largest change for any model and segment was 0.078 percentage points. When errors were averaged over the genes eligible in each training fold, it was 0.155 percentage points. In the latter version, the two RNA measures reduced the prediction error by 10.4, 8.0, 5.1 and 6.2% in the proximal tubule, TAL, distal convoluted tubule and connecting tubule, respectively. The corresponding reductions were 4.0, 2.6, 2.0 and 0.9% for the diagnosis and 6.8, 7.6, 5.3 and 6.1% when both RNA measures were obtained from other segments. The error was lower with the two RNA measures than with the diagnosis in 73 of 113, 90 of 114, 66 of 97 and 75 of 85 participants, respectively.

For the analysis of genes that differed between AKI and CKD (FDR < 0.05; Supplementary Fig. 7g), these genes were selected again in the training participants of each fold. Because the selected genes differed between folds, errors were pooled over genes and participants. The error of a held-out participant over all genes was calculated as the mean over the genes of the fold.

#### Prediction of clinical variables

Baseline eGFR, albuminuria, fibrosis and inflammation were transformed to normal scores and predicted in held-out participants (ten folds, 20 repeats) from age and sex together with the diagnosis, the two RNA measures (proportion of injured nuclei averaged over four segments and acute-phase expression averaged over six cell types) or both. Gene selection, centring of both RNA measures, normal scores (held-out values were placed by interpolation) and all coefficients were derived from the training participants. Two comparisons were made for each variable: prediction by the RNA measures versus prediction by the diagnosis, and prediction by the diagnosis with versus without the RNA measures. Errors were compared across participants with signed-rank tests, corrected across the four variables by the Holm method, and confidence intervals for the difference in $R^2$ were obtained from bootstrap samples of participants. When preprocessing was also restricted to the training participants, baseline eGFR was predicted more accurately by the diagnosis than by the RNA measures ($R^2 = 0.42$ versus 0.23, adjusted $P = 0.003$), and addition of the RNA measures to the diagnosis did not significantly improve the prediction of any variable (adjusted $P \geq 0.10$). Associations in the entire sample, that is, the contribution of each set of predictors to a model that contains the other, were tested separately with $F$ tests.

#### Failed repair in different assays

The state annotations of TAL cells were compared between the single-nucleus and the single-cell data of the atlas[6]. In nuclei, *ITGB8* and *TMPRSS4*, which mark failed-repair TAL[6], were more highly expressed in failed-repair than in adaptive TAL, whereas *IL11* and *LIF*, which mark early injury[6], were less highly expressed. In whole cells, the direction of these differences was reversed (Supplementary Fig. 8b). In 50 participants with both preparations, the proportion of failed-repair nuclei was correlated with the proportion of whole cells annotated as adaptive ($\rho = 0.73$) but not significantly with that of whole cells annotated as failed repair ($\rho = 0.24$). The two annotations of whole cells were therefore exchanged in all analyses. After this exchange, the proportion of failed-repair TAL cells was negatively correlated with baseline eGFR in 71 participants with at least 50 TAL cells and a baseline eGFR ($\rho = -0.50$, 95% CI −0.68 to −0.29). In the 23 of these participants without nuclei, the correlation was not significant ($\rho = -0.24$, 95% CI −0.64 to 0.23; Fig. 4d). Because the proportion of injured TAL was not associated with baseline eGFR across all participants with sections but no nuclei, the association was also examined in participants with paired assays (nuclei and sections) and in participants with sections only, in each case in all participants, after exclusion of AKI, and within CKD. After exclusion of AKI, the two groups contained 65 different participants each. The *EGF* expression of a participant was calculated as the mean log-normalized expression over all TAL nuclei, and its rank correlation with baseline eGFR was calculated without and with adjustment for the proportion of failed-repair nuclei. In GSE175759, outliers specified by the authors were excluded.

Odds ratios from the joint models of both indices were pooled across cohorts separately for native kidney disease, transplant biopsies and donor kidneys, and the hazard ratio for GSE21374 is reported separately. The difference between the two coefficients was tested with their covariance. Penalized logistic regression (Firth), which was used because one cohort included only 17 participants, and the less stringent pair of indices gave consistent results. For GSE181757, the original study reported a cross-validated c-statistic of 0.59 for its classifier[2], compared with a concordance of 0.61 for the TAL index and 0.57 for the proximal index.

#### Urinary proteins and failed repair

Urinary measurements were linked to the single-nucleus data by KPMP participant identifier, and the participant was the unit of analysis. Of the 206 participants in Fig. 4e, 128 had a baseline eGFR. SomaScan data were available for 83 of these participants, and the measurement passed quality control in 81 (36 with diabetic kidney disease, 20 with AKI, 12 with hypertensive kidney disease, 2 with DM-R and 11 donors of reference tissue). EGF and creatinine measured in the same specimen with the MSD assay were available for 39 other participants (9 with diabetic kidney disease, 9 with DM-R, and 7 each with hypertensive kidney disease, AKI and reference tissue). For the proximal tubule, 111 patients with at least 50 nuclei had a baseline eGFR (Fig. 6g). SomaScan data were available for 75 of these patients, and the measurement passed quality control in 72 (35 with diabetic kidney disease, 22 with AKI, 13 with hypertensive kidney disease and 2 with DM-R).

Both assays were performed on the supernatant of spot urine collected at enrolment. SomaScan signals (relative fluorescence units) were obtained at a fixed input of 75 µg of urinary protein and therefore represent relative abundance, not concentration or excretion rate. Measurements in the ANMLNormalized layer that passed quality control for sample and probe were used (extracellular EGF, probe 5509-7; RBP4, probe 15633-6). Collection dates are not provided for these specimens. For the MSD assay, the EGF concentration (pg $ml^{-1}$) was divided by the creatinine concentration (mg $dl^{-1}$) of the same specimen and multiplied by 100 to obtain pg $mg^{-1}$. These specimens were collected 0–41 days before biopsy (median 9 days).

Each log2-transformed urinary measure was modelled by ordinary least squares as a function of the proportion of failed-repair nuclei, divided by 0.10, and baseline eGFR. Two-sided $t$ tests and 95% confidence intervals were based on HC3 standard errors and the $t$ distribution. Coefficients and both confidence limits were converted to percentage differences as $100 \times (2^{\beta} - 1)$, which yields asymmetric intervals. The Holm correction was applied to the unrounded $P$ values of the two SomaScan tests (Supplementary Table 5). In further models, the urinary albumin-to-creatinine ratio or the IFTA score was included as a covariate, or participants with AKI or donors of reference tissue were excluded (Supplementary Fig. 26c). In the 22 participants whose MSD specimen had been collected within 14 days before biopsy, the estimate was unstable (−58%, 95% CI −98 to +957%).

The contribution of adaptive nuclei was examined after these tests (Supplementary Fig. 26d). The combined proportion of adaptive and failed-repair TAL nuclei explained more of the variance in urinary EGF than the proportion of failed-repair nuclei alone (increase in $R^2$, 0.129 for SomaScan and 0.416 for MSD). Adaptive nuclei were most abundant in AKI, with medians of 29% (SomaScan) and 16% (MSD) of TAL nuclei, compared with 5% and 3% in the other participants. When AKI status was included as a covariate, the increase in $R^2$ was 0.026 and 0.135. In models with both proportions, the coefficients of the two states did not differ significantly ($P$ = 0.43 and 0.34), but their confidence intervals were wide, and equal effects of the two states cannot be inferred.

In 68 patients with SomaScan data and sufficient nuclei of both segments, the proportions of failed-repair nuclei in the TAL and proximal tubule were correlated ($\rho$ = 0.62). When both proportions were included in one model, the difference in urinary EGF per 10 percentage points was −45% (95% CI −65 to −14%) for the TAL and +13% (−46 to +134%) for the proximal tubule. The two slopes did not differ significantly (TAL minus proximal tubule, −1.04 on the log2 scale, 95% CI −2.57 to 0.50, $P$ = 0.18).

RBP4 is a low-molecular-weight protein that is reabsorbed by the proximal tubule after glomerular filtration. Its urinary signal was not significantly associated with proximal tubule failed repair (+13.4%, 95% CI −7.9 to +39.5%, $n$ = 72), and the confidence interval included both a modest decrease and a substantial increase. In 64 patients with plasma RBP4 measured by SomaScan, the difference was +8.4% (−12.6 to +34.6%) before and +5.2% (−14.9 to +30.1%) after adjustment for plasma RBP4. The analysis was therefore inconclusive with regard to protein uptake by the proximal tubule.

#### Ligands and neighbouring cells

Across patients, the expression of each gene in tubules was compared with the proportion of partner cells by partial rank correlation, adjusted for condition, proportion of medulla, assay and depth (Supplementary Fig. 9b). In Xenium sections, each cell was assigned to one of 13 classes according to the likelihood of its transcripts under the class profiles, which were adapted to the section in four iterations. Cells with a probability of at least 0.8 and at least 10 transcripts were included, and correlations were tested in participants with at least 30 proximal tubules. For ligand–receptor pairs in neighbouring spots, the mean over the listed pairs was calculated after subtraction of the mean of each ligand and of each receptor. Of the 5,000 random assignments, 46 yielded a mean at least as far above zero as the observed mean and 47 a mean at least as far below zero. The Xenium section in Fig. 5e was selected among those with at least 150 proximal tubules as the section whose correlations with lymphoid cells, myeloid cells and fibroblasts were closest to the means. The two enlarged regions have the lowest and the highest mean injury-gene expression among regions with at least eight proximal tubules.

#### Gene-level genetic association

For eGFR from creatinine, eGFR from cystatin C and blood urea nitrogen, $P$ values corrected for genomic control were used, and gene boundaries were extended by 10 kb on both sides, as in the comparison traits. Gene boundaries were not extended for the other six traits. To determine whether this difference affected Fig. 6a, gene-level statistics were recalculated with both settings for seven traits. For each gene, the mean squared $Z$ of its variants was converted to a gene-level $Z$ with the degrees of freedom implied by the MAGMA results of the other traits for the same gene and setting. With the original setting, the recalculated values correlated with those of MAGMA ($r = 0.986–0.996$), and 880–946 of the 1,000 genes of a set were identical (fewer than 900 for CKD and IgA nephropathy). With the alternative setting, 759–834 genes of a set were retained, and the same five pairs of trait and cell type met the criterion in Fig. 6a. The recalculated values are approximations, and symbols close to the thresholds depend on small differences between gene sets. The two FinnGen traits, for which no enrichment was marked in Fig. 6a, were not examined. File names, sources and sample sizes of all summary statistics are listed in Supplementary Data 2.

To relate a property of genes to their association with a trait, gene-level $Z$ was regressed on the property with the covariates of the MAGMA gene-property analysis[3] (gene size, number of variants, their logarithms and minor allele count), and the correlation between the errors of neighbouring genes was taken from the MAGMA output. Because some neighbouring genes share all their variants, the correlation matrix is nearly singular. Observations were therefore weighted with the inverse of (correlation + 0.1 × identity), and standard errors were derived from the correlation matrix itself, so that they are valid for any weights. With random gene properties, the test statistic had a standard deviation of 0.92–1.11, and 2.5–6.7% of tests had $P < 0.05$. The specificity of a gene for a cell type was defined as its log2 expression in that cell type minus its mean over cell types.

#### Scores with the published control genes

Supplementary Figs. 10–12 are based on the published control genes of scDRS[4] and two atlases of human kidney nuclei: 304,652 nuclei of 63 participants[5] (first atlas, discovery) and 1,388,643 nuclei of 223 participants of the Human Kidney Atlas 2.0[6], of whom 145 with sufficient nuclei were not included in the first atlas (second atlas, replication). Scores of cell types were calculated from each participant’s mean profile per cell type against 10,000 control gene sets, centred on the participant’s mean over cell types and tested across participants with the Wilcoxon signed-rank test. Each value was compared with the distribution of the 74 comparison traits in the same cell type. For the maps, each nucleus was scored for eGFR with 1,000 control sets. The mean score of a participant’s nuclei of one type and state (at least 20) was compared with that of reference nuclei of the same type and participant (Wilcoxon signed-rank test) and, within each state, between conditions in a linear model with condition, age, sex, assay and number of nuclei and with robust standard errors. Mouse data comprise the proximal tubule cells of GSE197626[7]. In these experiments, an ischaemic kidney undergoes repair if the contralateral kidney is removed and atrophy if it is left in place (two animals per time point and group). Mouse cells were scored with one-to-one orthologues.

Open chromatin data were obtained from single-nucleus ATAC sequencing of five human kidneys[8]. The expected number of eGFR signals with a causal variant in a set of regions was calculated as the sum of posterior probabilities (99% credible sets of 634 independent signals[9]) over the variants within these regions. It was compared with the same regions after displacement by a common random distance of 5–250 kb.

#### Decline of excess expression with injury

Expression and proximal specificity (expression minus the mean of the other cell types) of the matched genes were calculated in the same dataset as the comparison, that is, in nuclei or in whole cells. Two measures were calculated: the mean over participants of the difference between the change of the eGFR-associated genes and the mean change of the matched sets, and the rank correlation of the two changes across participants. The decline of the eGFR-associated genes exceeded the mean of the matched sets by 0.0028–0.0055 on the scale of the score, and the rank correlations were 0.07–0.54. $P$ values were calculated by comparison of the mean change of the eGFR-associated genes with those of the 1,000 matched sets.

#### Genes correlated with the eGFR score

Genes were tested if they were detected in at least 2% of the nuclei, averaged over participants. A participant contributed to a gene if at least ten of its nuclei expressed the gene. The number of contributing participants per gene was therefore lower than the number of eligible participants, with a median of 186 (45–192) in pooled nuclei and 170 (36–178) in reference nuclei, in which 13,198 genes were tested.

The correlation was calculated in two versions, as described in Methods and with additional adjustment for the mean score of the 74 comparison traits. In pooled nuclei, genes were selected by the first version. In reference nuclei, genes were required to reach FDR $< 0.01$ with the same sign in both versions and to have the same direction in reference whole cells and in the nuclei of both external datasets. Agreement in direction with other datasets (Supplementary Fig. 13d) and after adjustment for fine annotations was assessed with the first version throughout. The values shown in Fig. 6c,d, Supplementary Fig. 13g,h and Supplementary Table 2 are those of the second version, which was also used for the GO analysis, the prediction from gene properties and the comparison with single tubules. All 1,252 genes selected in pooled nuclei also reached FDR $< 0.01$ in the second version, with the same sign. Fig. 6c shows the 11,196 genes with both a pooled correlation and a fold change in adaptive nuclei; of the 9,857 genes on neither list, 9,000 were drawn at random for display. Whole cells of all states and the cells and nuclei of the external datasets were analysed with the weights derived from atlas nuclei and pooled in the same way for comparison with the pooled list. Reference whole cells, and the nuclei and cells that are not annotated as injured in the Philadelphia dataset, were used for the reference list. The Berlin dataset has no state annotations.

The correlation in pooled nuclei includes differences between states, because all nuclei were analysed together. After subtraction of the mean of each fine annotation within each participant, 1,244 of the 1,252 selected genes retained the direction of their correlation, with a median ratio of 0.31 to the pooled value, and 978 had FDR $< 0.01$. Across all 13,819 tested genes, the rank correlation between the pooled and the adjusted correlations was 0.87. When quintiles of the score were formed within each fine annotation, 60 genes met this criterion and that of a 1.5-fold difference. All 60 genes were negatively correlated and belonged to the original list. Within reference, adaptive and failed-repair nuclei of the same participants, 95, 99 and 87% of the evaluable genes, respectively, had the same direction.

The prediction from gene properties included 13,817 genes in pooled and 13,196 in reference nuclei (two random seeds), and the predicted variance refers to differences between genes. The residual $z$ score in Supplementary Fig. 13j is the difference between the observed and the predicted correlation, standardized within each dataset and averaged over four datasets (pooled nuclei, atlas whole cells, and the nuclei of the Berlin and Philadelphia datasets). GO terms were tested with camera.

#### Other kidney traits

Gene sets for traits without available summary statistics were derived from the GWAS Catalog[10]. Each set comprised the nearest protein-coding gene of every lead variant ($P < 5 \times 10^{-8}$, 500 kb apart, HLA region excluded) among the 100 strongest associations of a trait, or the 250 strongest if 100 yielded fewer than 20 genes, weighted by $z$ up to 10. The 35 kidney traits with at least 20 genes were compared with 17 unrelated traits derived in the same way. Enrichment in a cell type was defined as $z > 3$ and a value above 95% of the unrelated traits in atlas nuclei, together with $z > 1.64$ in whole cells and in at least one of the two external datasets. If the cell type was not annotated in either external dataset, the last criterion could not be evaluated. Because sets of 20–60 genes can depend on a single gene, scores were recalculated without the gene with the largest contribution. Changes with state and condition were compared with those of matched genes in the same cell type.

#### Tubule morphology and cell composition in Visium sections

The stained image of each of the 204 openly available KPMP Visium sections[11] was obtained at full resolution from the public viewer and stored at 0.76 µm per pixel. The spot grid was aligned with the image by the published tissue positions. The published low-resolution image and the full-resolution image had a median correlation of 0.98 (minimum 0.90; 23 sections below 0.97), and the correlation of the best incorrect orientation was at least 0.23 lower in every section.

**Segmentation.** Haematoxylin and eosin were separated by the method of Macenko et al.[12]. A map of the cytoplasm without nuclei was generated by extension of the eosin signal across the positions of nuclei. The generalist model Cellpose (weights cyto3)[13,14] was applied to this map at 2.5 µm per pixel, so that each tubule was segmented as one object. Intensities were scaled within 300-µm windows from tissue pixels only. Outlines were filled to include open lumina. Segmentation was inspected visually on images of several sections and was not compared with outlines drawn by a pathologist.

**Features.** Ten features were measured for each tubule: diameter (minor axis), area, epithelial height (twice the epithelial area divided by the sum of the outer and luminal perimeters), lumen fraction, elongation, irregularity of the outline (one minus area over convex area), nuclear density (nuclei per epithelial area), mean nuclear size, and density and granularity of the cytoplasmic eosin stain. Tissue and nuclei between tubules were measured in a ring of 15 µm. Tubules in folds, at cut edges, without a nucleus, larger than 40,000 $µm^2$ or paler than their surroundings were excluded.

**Intactness.** Intactness is the first principal component of the ten features over all tubules. Each feature was standardized within its section, after logarithmic transformation of skewed features, and the sign was chosen so that a larger diameter had a positive loading. The component was derived without RNA data from 134,197 tubules of 202 sections and was then fixed. The loadings obtained in two halves of the participants agreed ($r = 0.999$). Each spot was assigned the features of the tubules that it overlapped, weighted by the area of overlap.

**Cell composition.** The amounts of 18 cell types and states in each spot were estimated with a Poisson-type model similar to RCTD[15] (overdispersion 0.1) from whole-cell profiles of the Human Kidney Atlas 2.0[6] (112 participants) for 1,170 marker genes. One capture factor per gene, estimated from 23,960 spots, accounted for the difference between technologies. The injured proportion was defined as the proportion of proximal tubule RNA from adaptive and failed-repair states. It correlated with the proportion of injured nuclei in the same participants ($\rho = 0.70$, $n = 84$). Adaptive and failed-repair TAL were combined as injured TAL, because the model did not separate them. When they were included as two types, a median of 99.9% of the injured TAL RNA was assigned to one of them. The injured proportion of TAL RNA correlated with the proportion of injured TAL nuclei in the same participants ($\rho = 0.84$, $n = 84$).

**Gene scores of spots.** Spots were scored with the procedure of scDRS (version 1.0.2): log-normalized counts, genes weighted by association and technical variance, control genes matched for mean and variance in $20 \times 20$ bins, and 1,000 control sets.

**Tests 1 and 2.** Spots with at least 20% proximal tubule RNA, 500 molecules and 30% of their area covered by segmented tubules were included, in participants with at least 30 such spots (174 participants, 40,297 spots). Within each section, the partial rank correlation of intactness with a gene score was calculated, adjusted for the proportions of nine groups of cells (proximal tubule, TAL, distal segments, collecting duct, thin limb, endothelium, stroma, glomerular epithelium and immune cells) and the number of molecules, and was tested across participants with the Wilcoxon signed-rank test. Participants were randomly divided into a discovery half and a validation half, stratified by enrolment group. Test 1 examined the eGFR score in the validation half. Test 2 compared eGFR with the 74 comparison traits, for which 250 control sets per trait were used. As a spatial control, the morphology map was displaced by 100–1,000 µm along the spot grid.

**Test 3.** For each gene, the partial correlation of its log-normalized expression with intactness was calculated in the same way and averaged over participants. Gene-level association with eGFR was regressed on this mean as described above, with additional adjustment for expression in spots (and its square), expression in the atlas and proximal specificity.

**Correlated genes in spots.** For the analysis of spots, the image models and Supplementary Figs. 15, 17, 18h, 20 and 21, genes correlated with the score were selected by a simplified procedure. In 338,351 proximal tubule nuclei of the second atlas (198 participants with at least 100), each gene was correlated with the eGFR score within each participant, adjusted for the number of molecules, and the correlations were averaged over participants. The set of positively correlated genes comprised the 100 genes with the highest mean among genes detected in at least 5% of the nuclei and present in the spots, and the set of negatively correlated genes comprised the 100 genes with the lowest mean. In spots, both sets were scored by the scDRS procedure with equal weights and 250 matched control sets.

#### Models of the stained image

For each covered spot, a square of 110 µm around its centre was processed with a ResNet-50 network pretrained on natural images (weights resnet50_a1_0 of the timm library, Apache 2.0 licence), and the 1,024 features of its third block, averaged over the square, were standardized within each section. The network was not trained further. A ridge regression model on these features was trained in the discovery half (penalty chosen by five-fold cross-validation over participants) and applied to the validation half. For comparison, the same model was trained on twelve features of tubule morphology and surroundings. Four targets were predicted: the score of the positively correlated genes adjusted for cell composition, the same score adjusted only for the number of molecules, the injured proportion, and the eGFR score.

To compare participants, a second model was trained on the injured proportion, with the features standardized over all spots of the training half rather than within sections, and with equal total weight for each participant. The penalty was selected by the agreement across participants within the training half. The value of a participant was the mean prediction over spots with at least 20% proximal tubule RNA, and its correlation with baseline eGFR was evaluated in the validation half. The two halves were then exchanged, so that each participant was evaluated by a model trained without that participant. For single tubules, the first model (positively correlated genes, adjusted for cell composition) was applied without modification to a square of 110 µm around the centre of each proximal tubule of the Xenium sections, with the features standardized within each section over its proximal tubules.

**External Visium datasets.** Openly available Visium sections of human kidney with counts, positions and a stained image were obtained from seven datasets of six laboratories: GSE250138[16], GSE304669[17], GSE333529[18], GSE302677[19], GSE261545[20], GSE228169 and GSE226533 (38 sections; the last two records do not name a publication). GSE307817[21] (12 sections) originates from a laboratory that also prepares KPMP sections and is reported separately. The deposited images have a resolution of 3.3–6.5 µm per pixel. The model was therefore trained again on the KPMP images published in the same format (about 4 µm per pixel), with squares of 110 and 220 µm resampled to 96 × 96 pixels. Squares and penalty were selected by cross-validation within the discovery half and evaluated in the validation half. The final model was trained on all 174 participants and applied without modification to the external images. Spots with at least 500 molecules and tissue in at least half of the 110-µm square were used (46,477 spots), and among them spots with at least 20% proximal tubule RNA for the analysis adjusted for cell composition. The gene set was scored as above with the gene statistics of each dataset, which measured 91–100 of the 100 genes. Capture factors were estimated separately for each dataset, because the chemistry differs. The section was the unit of analysis. The tests for the gene set adjusted for the number of molecules and adjusted for cell composition were corrected together by the Holm method (adjusted $P = 2.5 \times 10^{-9}$ and $2.9 \times 10^{-7}$).

#### Single tubules in Xenium sections

Cell centroids were matched with stained nuclei by a search over rotations and reflections based on the pattern of nuclei in a window of 1 mm, followed by an affine fit that was extended outward. Two of the 62 section files have no stained image. The identifiers of one section file and one image of the same participant differ in one digit, and the alignment confirmed that they belong together. Tubules were segmented and measured with the code and the fixed intactness axis of the Visium sections. Reference, adaptive and failed-repair proximal tubule were treated as one lineage. Sections were analysed in two batches of 33 and 8 participants. In the first batch (7,175 proximal tubules), the mean correlation between the eGFR gene set and intactness was 0.27.

**Gene sets.** One gene list per panel and gene set was used in all analyses of single tubules and discs. Only genes with more than five counts per million in at least one reference cell type were included. Of the 10 genes of the eGFR gene set, 3 are present on both panels, and of the 44 other proximal genes, 12. The green symbols in Supplementary Fig. 25b represent all proximal genes, including the eGFR gene set (mean $\rho$ =

0.318), whereas the value for other proximal genes in the main text excludes this set (mean $\rho = 0.313$). For the comparison of halves, the other proximal genes were divided into 17 and 17 genes on the first panel and 11 and 11 genes on the second panel. Random subsets of the same size as the eGFR gene set comprised 6 of 34 and 7 of 22 genes. Both halves were evaluated in each draw. A half contains more genes than the eGFR gene set and is adjusted for fewer genes, and is therefore expected to retain more of its correlation. All lists are provided in Supplementary Data 2 (xenium_gene_sets.csv and identity_tubules_genes.csv).

**Single genes.** Expression was defined as the natural logarithm of 1 + 1,000 × (transcripts of the gene divided by all transcripts of the tubule). Genes detected in at least ten tubules of a section were included. Ranked intactness and this expression value, which was not ranked, were each regressed on the ranks of the two covariates, the residuals were correlated, and coefficients were averaged over participants. Of the 703 genes in the regression, 60 exceeded $Z = 4.35$, and 10 of these also met the criterion of proximal specificity. In the within-participant analyses, adjustment was made for expression in reference proximal tubule, then additionally for proximal specificity, and then additionally for the change in adaptive nuclei. The coefficients of the participants were averaged and tested with a signed-rank test (median of 286 genes per participant for association with eGFR and 304 for the correlation with the score). After all three adjustments, the coefficient for the correlation with the score was 0.18 (95% CI 0.14–0.22). Fig. 7i shows the means over participants of 517 genes, whereas its coefficient is the mean of the coefficients of the participants.

**Simulated spots.** In simulated 55-µm spots of the Xenium sections, the mean correlation of the eGFR gene set with intactness was 0.06, lower than for single tubules in 39 of 41 participants. On average, 61% of these spots covered more than one tubule, and the main tubule supplied 66% of the RNA (Supplementary Fig. 25b,c). The main tubule was defined as the tubule whose cells supplied the most transcripts, irrespective of its size, and tubules of any lineage were counted if they covered at least 5% of the disc. Grid spots were touching discs in staggered rows, with centres one diameter apart. For diameters below 55 µm, only centres located on an outline with an intactness score were considered. For 55 µm and above, centres within one radius of such an outline were considered. If a section contained more than 6,000 candidate discs of one diameter, 6,000 were drawn at random. This limit was reached in 9 of the 41 sections, for 20-µm discs only. Centred discs had a diameter of 55 µm and were placed on the centroid of each proximal tubule. The intactness of a disc was the mean score of the pixels on outlines with a score, so that the scored area was the denominator. Outlines of all lineages with a score contributed (8,924 proximal and 6,087 other tubules in the 41 sections). Correlations were calculated as for tubules, in sections with at least 30 eligible discs.

In a sensitivity analysis, the intactness of the same 55-µm discs was calculated from proximal outlines only. All 18,110 eligible grid spots contained a proximal outline, and on average 95% of the scored area was proximal. The mean correlation of the eGFR gene set was 0.041 (95% CI −0.005 to 0.090), compared with 0.056 (0.011 to 0.104) with all outlines. The number of participants with at least 30 eligible discs decreased with the diameter, from 41 up to 80 µm to 36 at 120 µm, 20 at 200 µm and 11 at 300 µm. In the 36 participants with every diameter up to 120 µm, the mean correlation was 0.26 for single tubules, 0.11 for discs centred on a tubule and 0.07–0.11 for grid spots (Supplementary Fig. 25e).

**Matched tubules.** If several discs were eligible for a tubule, the disc that received the most transcripts from it was used, and each tubule was included once (8,148 of the 8,924 tubules for 55-µm grid spots). All 55-µm grid positions were considered, whereas the limits described above applied to 20-µm discs. The mean correlations for whole tubules and 55-µm grid spots were 0.25 and 0.07 (difference 0.18, 95% CI 0.15–0.22). At equal transcript counts, the difference was 0.065 (95% CI 0.035–0.098; Supplementary Fig. 25d), indicating that the number of transcripts accounted for part of the difference. After downsampling, the partial correlations were adjusted for the reduced number of transcripts. Because the original number of transcripts varies with the size of a tubule, it was also included as an additional covariate. The same comparisons were made for 55-µm discs centred on the tubule and for 20-µm grid spots (Supplementary Fig. 25h). The comparisons do not distinguish the mixing of tubules from other differences between a tubule and a disc.

**Acute-phase genes.** Of the 41 genes of the acute-phase programme, nine are present on the Xenium panels, four of them (*HIF1A*, *ITGB3*, *LCN2* and *NRP1*) on both. The variation in their transcript proportion was partitioned into components between participants and between the tubules of a participant and was compared with that of the proximal genes (the eGFR gene set and the other proximal genes combined). The transcript proportion of a gene set in a tubule was transformed as $\ln((y + 0.5)/(n + 1))$, which retains tubules without a transcript of the set (93 of 8,924 for the four genes). Within participants, the residual variance after regression on the number of transcripts and the proportion of other lineages was reduced by the Poisson variance of the logarithm at the expected count of each tubule. Between participants, the variance of the mean logarithms, adjusted for the panel and the mean proportion of other lineages, was reduced by the mean squared standard error. Differences between participants accounted for 40% of the variation for the four genes on both panels and 33% for proximal genes (difference 7.9 points, 95% CI −0.9 to 14.9). Three alternative estimates are shown for comparison: without tubules that have no transcript of the set, from a Poisson model with a random effect of the tubule, and from the untransformed proportions with a binomial counting term (Supplementary Fig. 19i). For all nine genes, the difference depended on the method. Within participants, the four genes were more highly expressed in less intact tubules (mean $\rho = -0.27$, 95% CI −0.32 to −0.21), and part of this correlation was shared with injury genes.

**Additional analyses.** The position of a tubule along the proximal tubule was estimated from the expression of S1 genes (*SLC5A12*, *SLC5A2*, *PRODH2* and *SLC13A3*) minus that of S3 genes (*SLC22A7*, *SLC7A13*, *SLC5A11*, *SLC5A1* and *MOGAT1*), as far as they were present on the panel. For the comparison with the 74 comparison traits, the genes of each trait on the panel were averaged, weighted by gene-level $Z$, and the mean of all genes of the panel was subtracted. The morphology model was a sum of smooth curves (restricted cubic splines, one per feature) for diameter, area, height, lumen fraction, elongation and irregularity, fitted by ridge regression to the proportion of transcripts from proximal genes with one intercept per section. It was evaluated in held-out participants, then trained on all participants and applied to the Visium sections and the PAS slides. Features of the slides were transformed to the scale of the Xenium sections by quantile matching.

#### PAS slides (test 4)

For 351 PAS slides of 244 participants, the outlines of 821,735 tubules generated by the KPMP pathomics tool were obtained from the public viewer and linked by position with the published table of the same outlines. The

810,072 linked tubules (99%) were analysed. Shape features were calculated from the outlines, and epithelial height, lumen fraction and thickness of the basement membrane were taken from the table. The intactness axis on slides was derived by the same procedure from the six shape features of 539,720 cortical tubules. The value of a participant was the mean over cortical tubules, in the 238 participants with at least 100. Test 4 is the rank correlation of this value with the proportion of injured proximal tubule nuclei of the same participant, without covariates. Small dense tubules were defined by a diameter below 30 µm and a lumen fraction below 5%. In H&E sections, the same two percentiles were used as thresholds, for tubules within 100 µm of a spot with at least 20% proximal tubule RNA, in participants with at least 100 such tubules.

##### Donor kidneys (test 5)

Five openly available datasets of donor-kidney biopsies with recorded delayed graft function were used: GSE43974[22], GSE215108[23], GSE54888[24], GSE37838[25] and GSE90861[26]. The record of GSE54888 in the Gene Expression Omnibus (GEO) does not name a publication. The study cited here originates from the laboratory and period of that dataset and has the same design, but its abstract does not state the accession number. The score was the weighted mean of the standardized log2 expression of 68 genes that are associated with eGFR and proximally enriched. Datasets and time points were selected before the expression data were examined, and the areas under the curve were combined in a random-effects model. An area under the curve above 0.5 indicates lower expression in kidneys with delayed graft function.

The proximal injury index in Supplementary Fig. 24f,g is the projection of a biopsy onto the mean change of 266 proximal marker genes in adaptive and failed-repair cells and was defined before its association with outcomes was examined. The proximal index in Fig. 4 comprises 226 genes, follows the definition of the TAL index and was constructed after the results for the 266-gene index were known. The two indices gave consistent results.

##### Discovery and validation halves

In the discovery half of the participants with Visium sections, all pairs of a tubule feature and a trait were tested at an FDR of 5%. A pair was considered validated if it had the same sign and $P < 0.05$ in the validation half. Partial correlations across participants were tested by permutation of residuals.

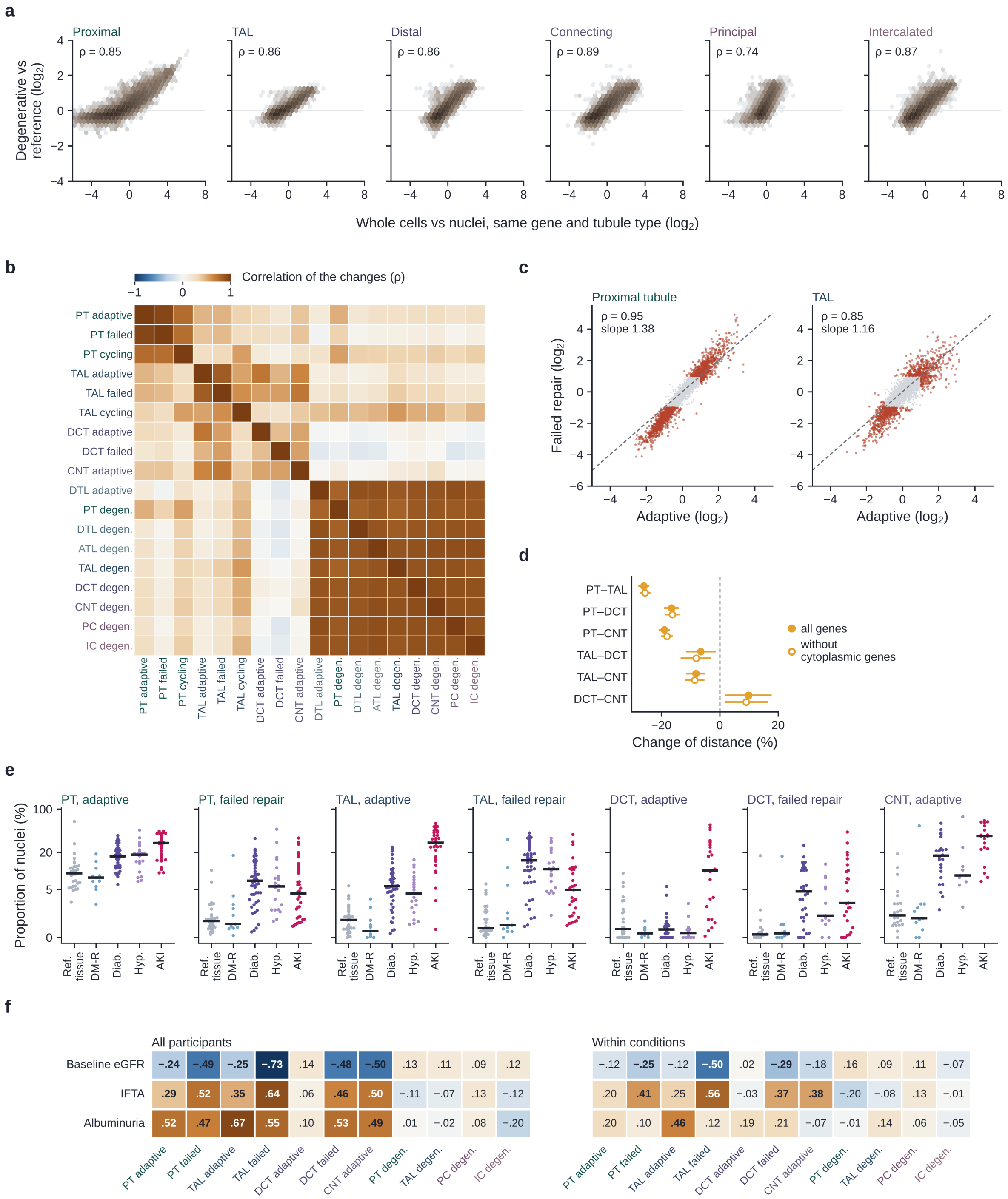


**Supplementary Fig. 1 | Annotated cell states and their distribution across conditions.** **a**, Log2 change of each gene in nuclei annotated as degenerative versus the ratio of whole cells to nuclei for that gene in reference cells; shading, number of genes. **b**, Rank correlation between the changes of all segments and states. **c**, Change in failed repair versus change in the adaptive state, both relative to reference nuclei. Coloured, genes changed in either state; dashed line, equal changes. **d**, Change in the distance between two segments in the adaptive state, with and without genes associated with cytoplasmic RNA. **e**, Proportion of adaptive and failed-repair nuclei. Dots, participants with at least 50 nuclei of the segment; bars, medians. **f**, Rank correlation of state proportions with baseline eGFR, IFTA and albuminuria, across all participants and within conditions; bold, FDR < 0.05. Bars, 95% CI. Abbreviations in all Supplementary Figures: AKI, acute kidney injury; CKD, chronic kidney disease; DM-R, diabetes without kidney disease; IFTA, interstitial fibrosis and tubular atrophy; PT, proximal tubule; DTL and ATL, descending and ascending thin limb; TAL, thick ascending limb; DCT, distal convoluted tubule; CNT, connecting tubule; PC, principal cells; IC, intercalated cells.

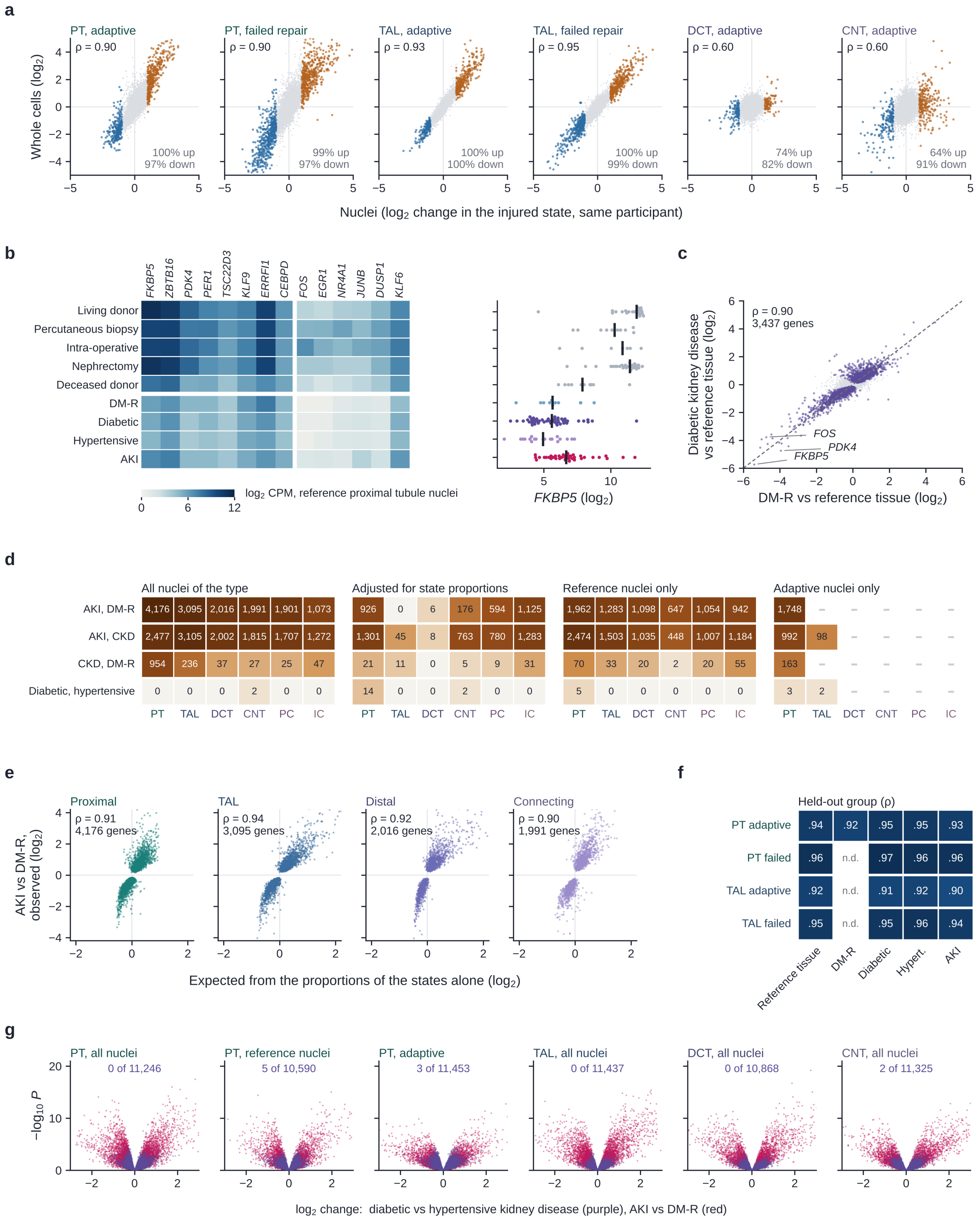


**Supplementary Fig. 2 | Gene expression changes in whole cells, adjustment for state proportions and expression by tissue source.** **a**, Changes in nuclei versus changes in whole cells from other preparations. Coloured, genes that changed in nuclei, with the percentage that changed in the same direction in whole cells. **b**, Glucocorticoid-induced and immediate early genes in reference proximal tubule nuclei, by tissue source; right, *FKBP5* in individual participants. **c**, Reference proximal tubule nuclei: change in diabetes without kidney disease and in diabetic kidney disease, both versus reference tissue; coloured, FDR $< 0.05$ in diabetic kidney disease. **d**, Number of genes that differed between conditions (FDR $< 0.05$) in all nuclei without and with adjustment for state proportions, and within reference or adaptive nuclei; dash, too few participants. **e**, Differences between AKI and DM-R, observed and expected from state proportions alone. **f**, Rank correlation between the change of a state in one condition and the change in all other conditions, for genes selected without that condition, in proximal tubule and TAL nuclei; n.d., not determined (fewer than six participants). **g**, Differences between diabetic and hypertensive kidney disease, and between AKI and DM-R; numbers, genes that differed between diabetic and hypertensive disease.

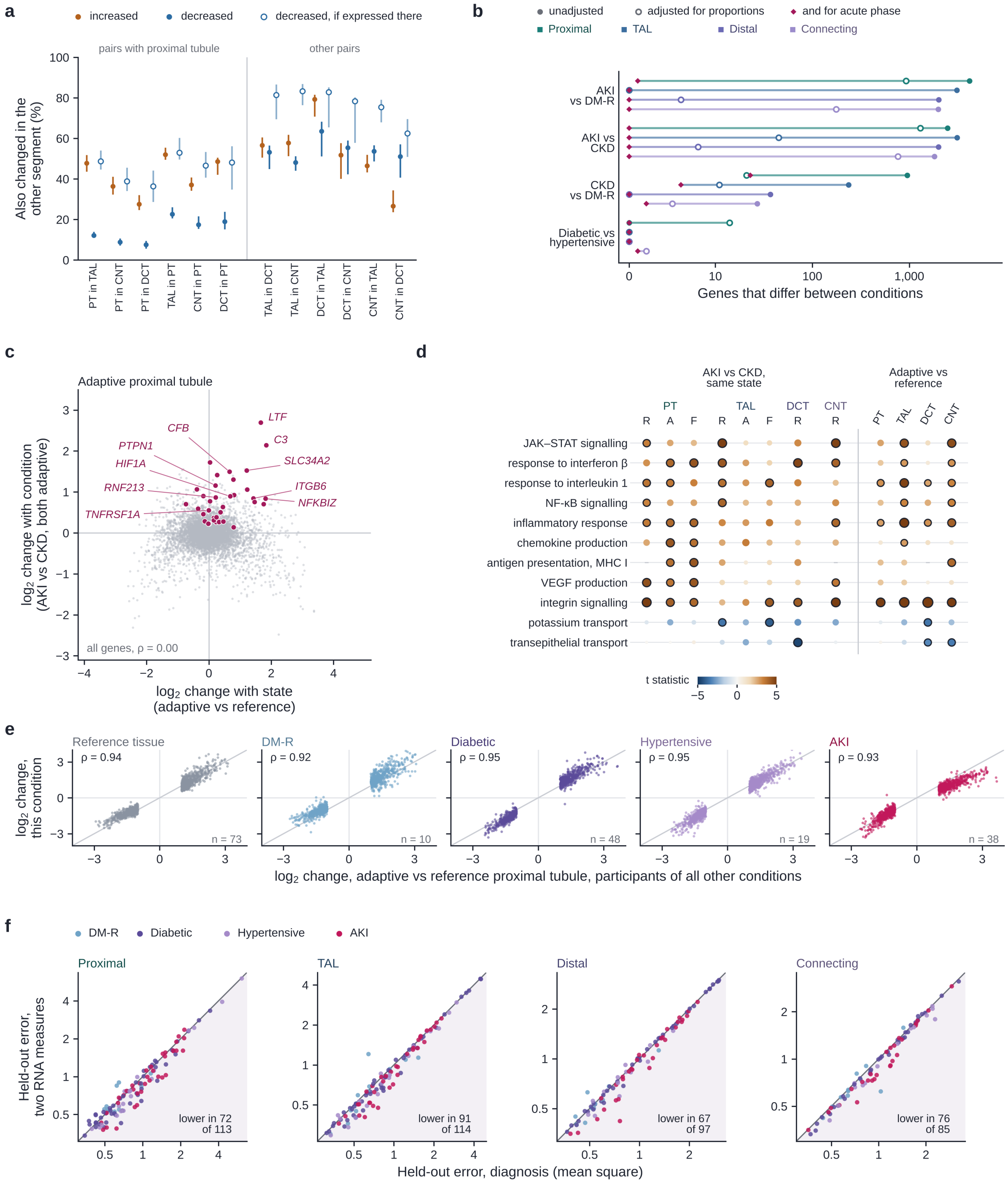


**Supplementary Fig. 3 | Sharing of expression changes between segments, adjustment for state proportions and changes specific to AKI.** **a**, Percentage of the genes upregulated or downregulated in one segment that changed in the same direction in another. Open symbols, downregulated genes that are expressed in reference nuclei of the other segment. Bars, 95% CI (bootstrap samples of participants). **b**, Number of genes that differed between conditions in whole segments without adjustment, after adjustment for state proportions, and after additional adjustment for acute-phase expression in the other segments of the participant (genes selected in all patients). All tested genes are counted, whereas Fig. 3e excludes genes selected for the programme in any partition and participants without a measurement from other segments. **c**, Adaptive proximal tubule: change of each gene with the state versus its difference between AKI and CKD; red, genes of the acute-phase programme. **d**, GO terms: AKI versus CKD within reference (R), adaptive (A) and failed-repair (F) nuclei, and change of the adaptive state for comparison. Size and colour, *t* statistic; outlined, FDR < 0.05. **e**, Log2 change in adaptive proximal tubule nuclei of one condition versus the change in all other conditions, in which the genes were selected; *n*, participants. **f**, Prediction error over all genes for each held-out participant, with the diagnosis or with the two RNA measures (proportion of injured nuclei and acute-phase expression) as predictors; shaded, lower error with the RNA measures. Numbers, participants with a lower error.

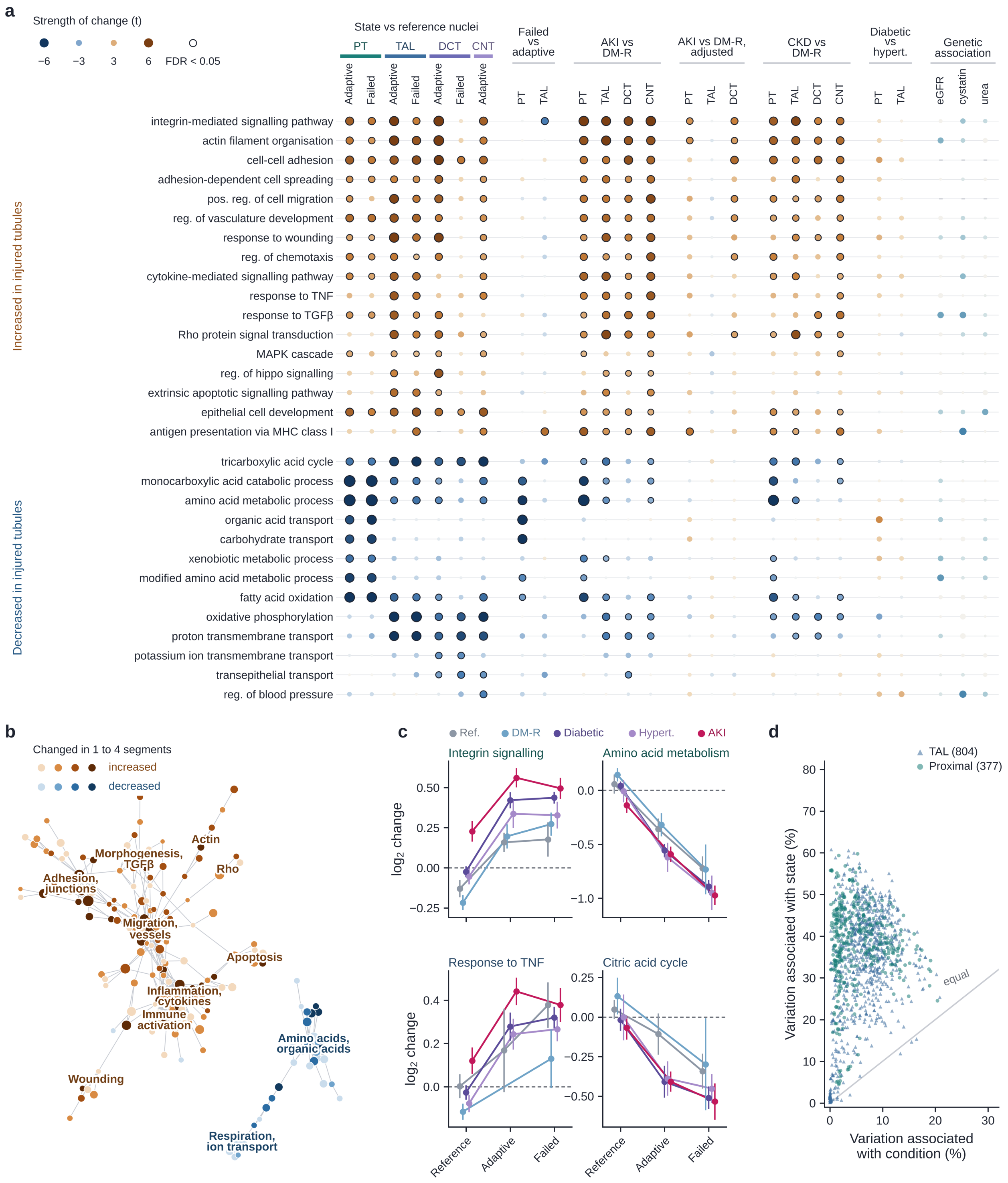


**Supplementary Fig. 4 | GO terms in injured tubules by segment and condition.** **a**, GO terms. Left, injured versus reference nuclei of the same participant, and failed repair versus the adaptive state. Middle, comparisons between conditions in whole segments, without adjustment and, for AKI, with adjustment for state proportions. Right, association of the genes of a term with eGFR (creatinine), eGFR (cystatin C) and urea nitrogen in genome-wide association studies. Size and colour, $t$ statistic (right, shades of blue); outlined, FDR < 0.05; dash, not tested. **b**, GO terms that changed in the adaptive state of at least one segment. Lines connect terms that share at least 30% of their genes; colour, number of segments in which a term increased or decreased. **c**, Expression of four GO terms in reference, adaptive and failed-repair nuclei of proximal tubule (green titles) and TAL (blue titles), by condition; means over participants with 95% CI. **d**, Variation of each changed term across patients that was associated with cell state and with condition.

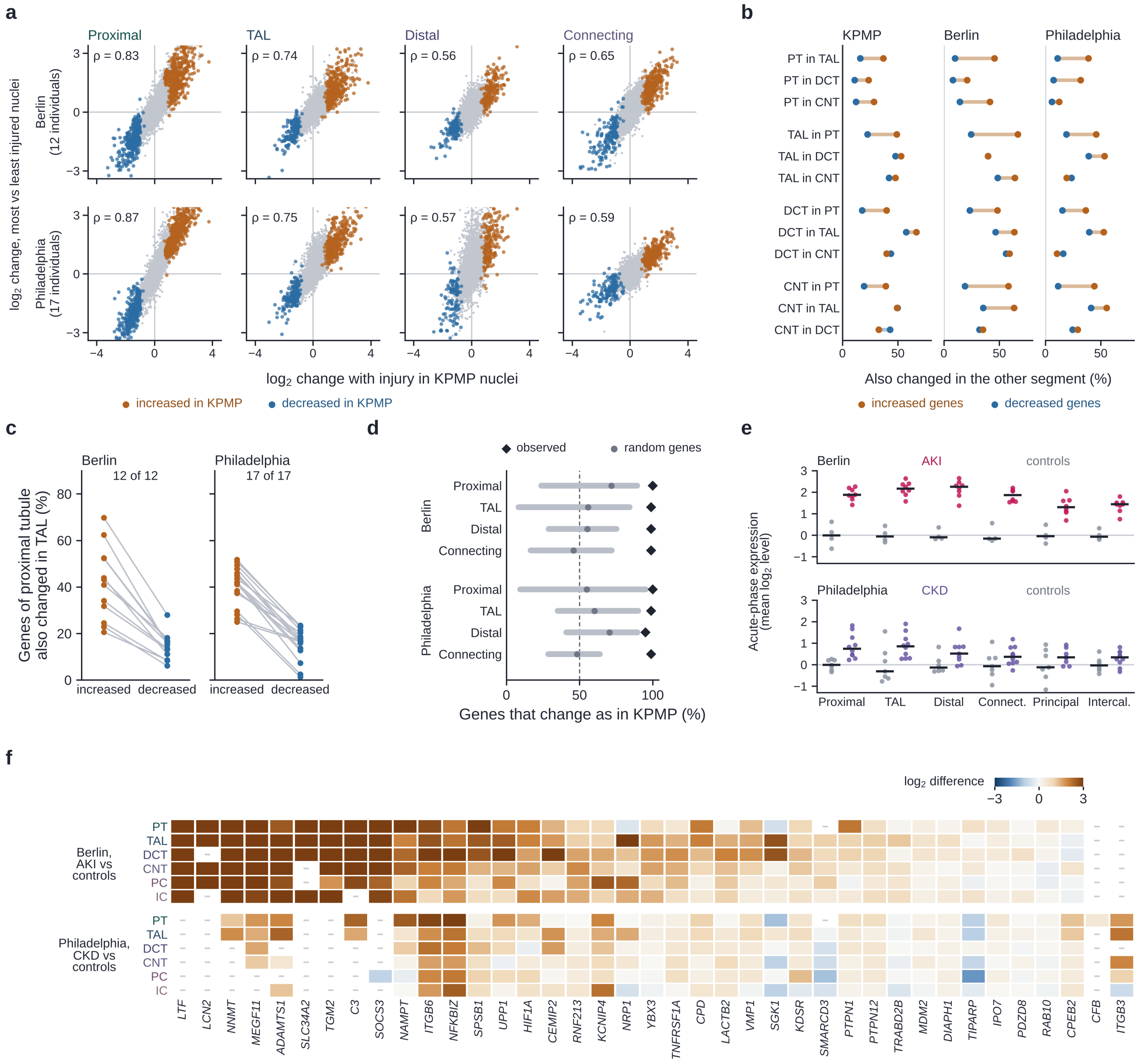


**Supplementary Fig. 5 | Expression changes, their sharing and acute-phase expression in two external single-nucleus datasets.** **a**, Change of each gene between the most and least injured nuclei of an individual, with nuclei selected by one half of the genes and changes evaluated in the other half, versus its change with injury in KPMP nuclei. **b**, Percentage of the genes upregulated or downregulated in one segment that changed in the same direction in another, determined in the same way in three datasets. **c**, The same for proximal tubule genes in the TAL of individual participants, with the number of individuals in whom a larger proportion of upregulated than of downregulated genes was shared. **d**, Proportion of the genes changed in KPMP that changed in the same direction when nuclei were selected by state and by random genes of the same number and expression level (mean and range of 20 draws). **e**, Acute-phase expression in all nuclei of a segment. Dots, individuals; bars, medians. **f**, Differences in the expression of acute-phase genes between groups; dash, too few counts. *SERPINA3* and one long noncoding RNA had no counts. Berlin, GSE210622; Philadelphia, nuclei of GSE211785.

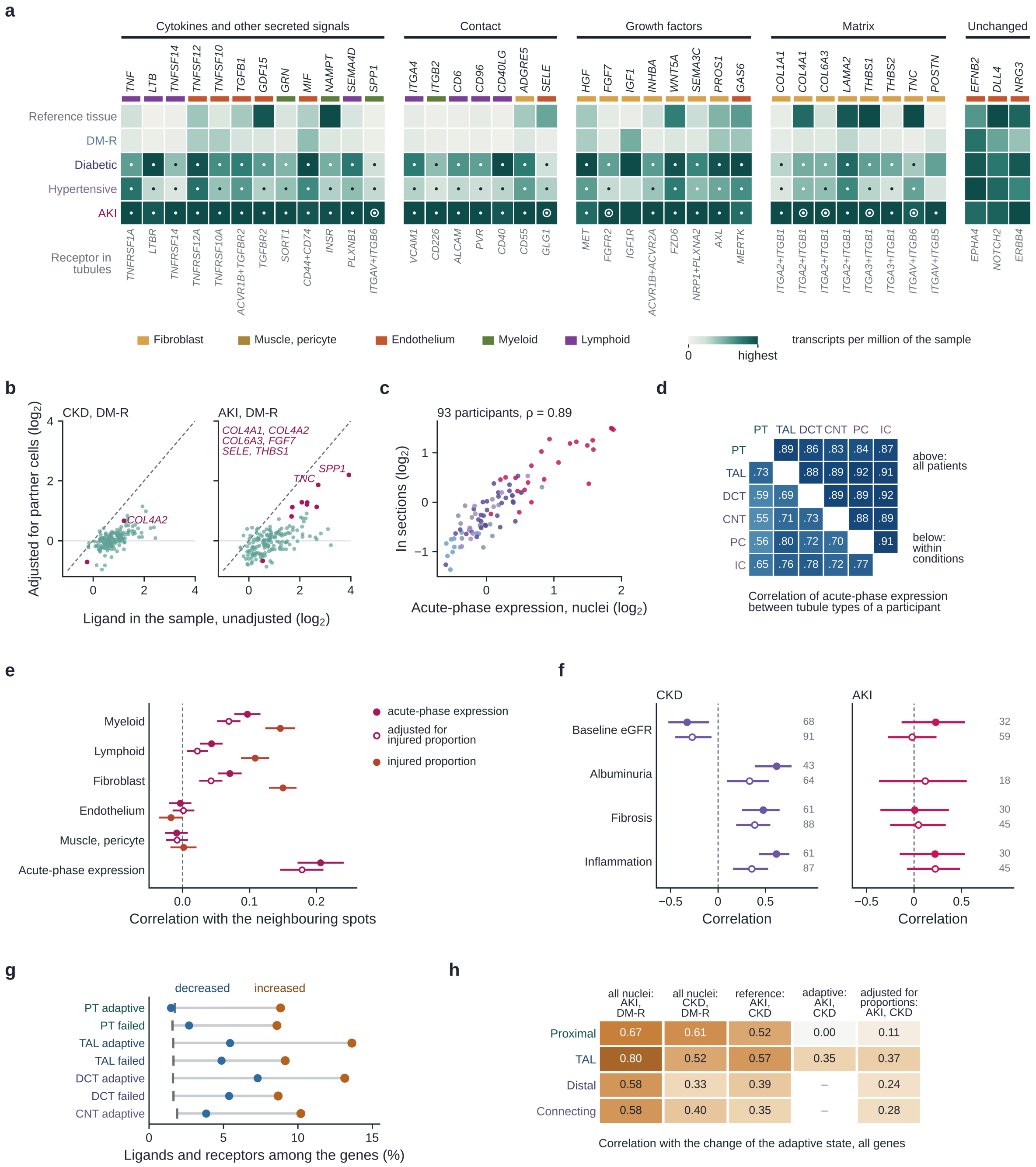


**Supplementary Fig. 6 | Acute-phase expression across participants and sections, and ligands with a receptor in tubules.** **a**, Ligands of neighbouring cells with a receptor in tubules: transcripts per million transcripts of the sample by condition, scaled to the highest value. Dots, FDR $< 0.05$ versus DM-R (CKD tested as one group); circles, the same after adjustment for the proportions of partner cells. Coloured bars, main source; below, the most highly expressed receptor in tubules. **b**, Difference of each ligand from DM-R without and with adjustment for partner cells; red, FDR $< 0.05$ after adjustment. **c**, Acute-phase expression in nuclei and in sections of the same participant, coloured by condition. **d**, Rank correlation of acute-phase expression between reference nuclei of two cell types of the same participant, across all patients and within conditions. **e**, Visium sections: correlation of acute-phase expression, or of the injured proportion, in a spot containing proximal tubule with the cells of neighbouring spots and with their acute-phase expression; 131 participants. **f**, Rank correlation of acute-phase expression with clinical variables (eGFR, baseline value) in CKD and in AKI. Filled, nuclei; open, sections; numbers, participants. **g**, Proportion of ligand and receptor genes among the genes upregulated or downregulated in injured tubules; line, among unchanged genes. **h**, Rank correlation, across genes, of differences between conditions with the change of the adaptive state; dash, too few participants. Bars, 95% CI.

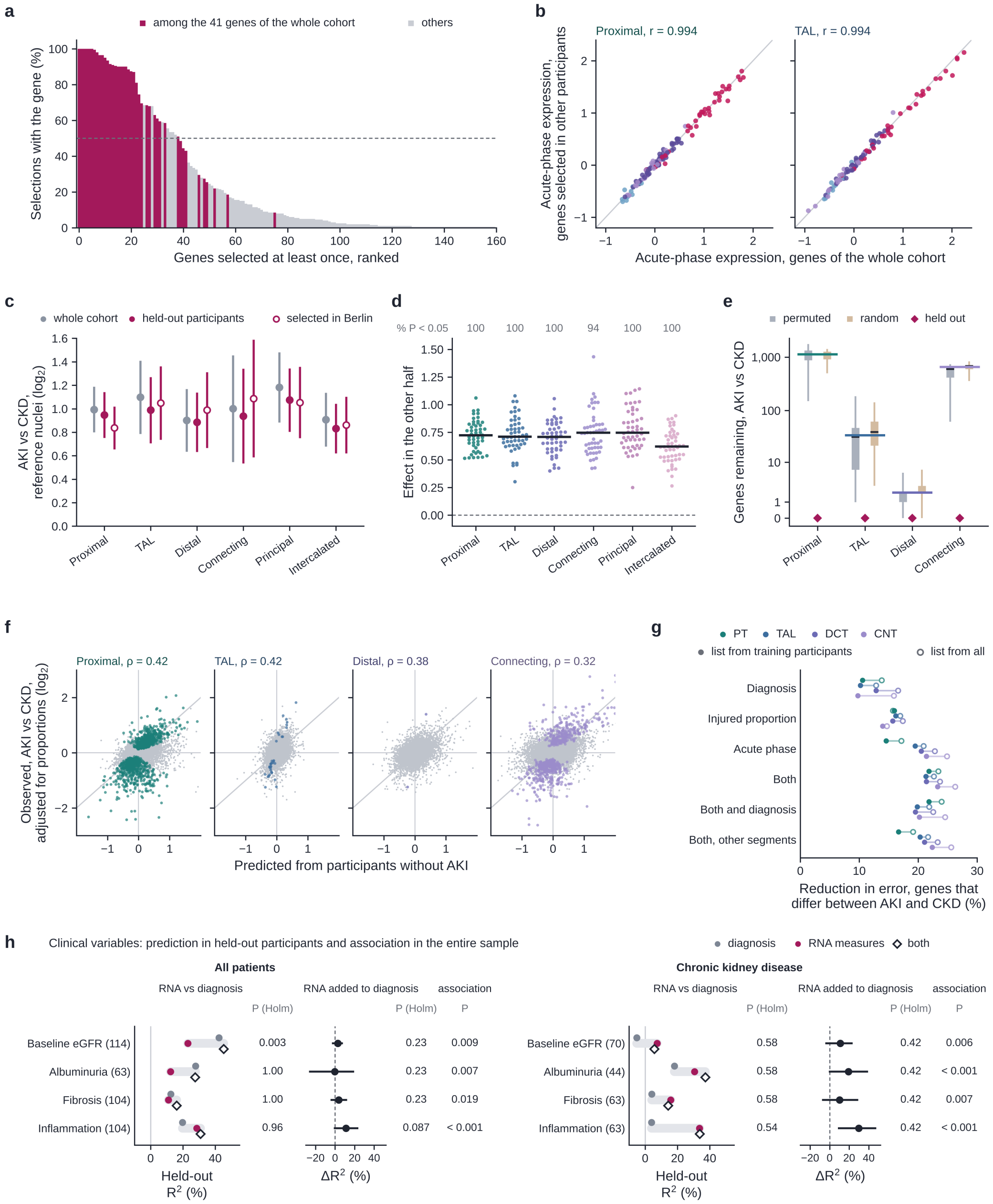


**Supplementary Fig. 7 | The acute-phase programme and the RNA measures in held-out participants.** **a**, Genes selected at least once in 200 selections, each without one tenth of the participants. **b**, Acute-phase expression in reference nuclei of each participant, with the genes of the whole cohort and with genes selected in other participants. **c**, Difference between AKI and CKD in reference nuclei for three selections of genes; bars, 95% CI. **d**, Genes selected in a random half of the participants and evaluated in the other half. Dots, 50 partitions; bars, medians; numbers, proportion of partitions with $P < 0.05$. **e**, Number of genes that differed between AKI and CKD after adjustment for state proportions (lines) and after additional adjustment for an expression programme: 200 programmes selected after permutation of the labels, 200 random gene sets of the same expression level (boxes, quartiles; whiskers, 95% range), and held-out acute-phase expression (diamonds). **f**, Differences between AKI and CKD after adjustment for state proportions, observed and predicted with coefficients estimated in participants without AKI; coloured, genes that differed. **g**, Reduction in held-out prediction error for the genes that differed between AKI and CKD, by model as in Fig. 3f. Filled, genes selected in the training participants of each fold; open, in all patients. **h**, Clinical variables in all patients and within CKD (number of participants; eGFR, baseline value). All models include age and sex, and the genes of the programme were selected in the training participants. Left, held-out $R^2$ of the diagnosis, of the two RNA measures and of both, and $P$ value for the paired errors of the RNA measures versus those of the diagnosis. Middle, change in $R^2$ when the RNA measures were added to the diagnosis, with 95% CI (bootstrap samples of participants), and $P$ value for the paired errors (both, signed-rank tests, Holm-adjusted across the four variables). Right, association in all of these participants: $P$ value of the two RNA measures in a model with diagnosis, age and sex ($F$ test, unadjusted). Negative $R^2$ values indicate a larger error than prediction by the mean.

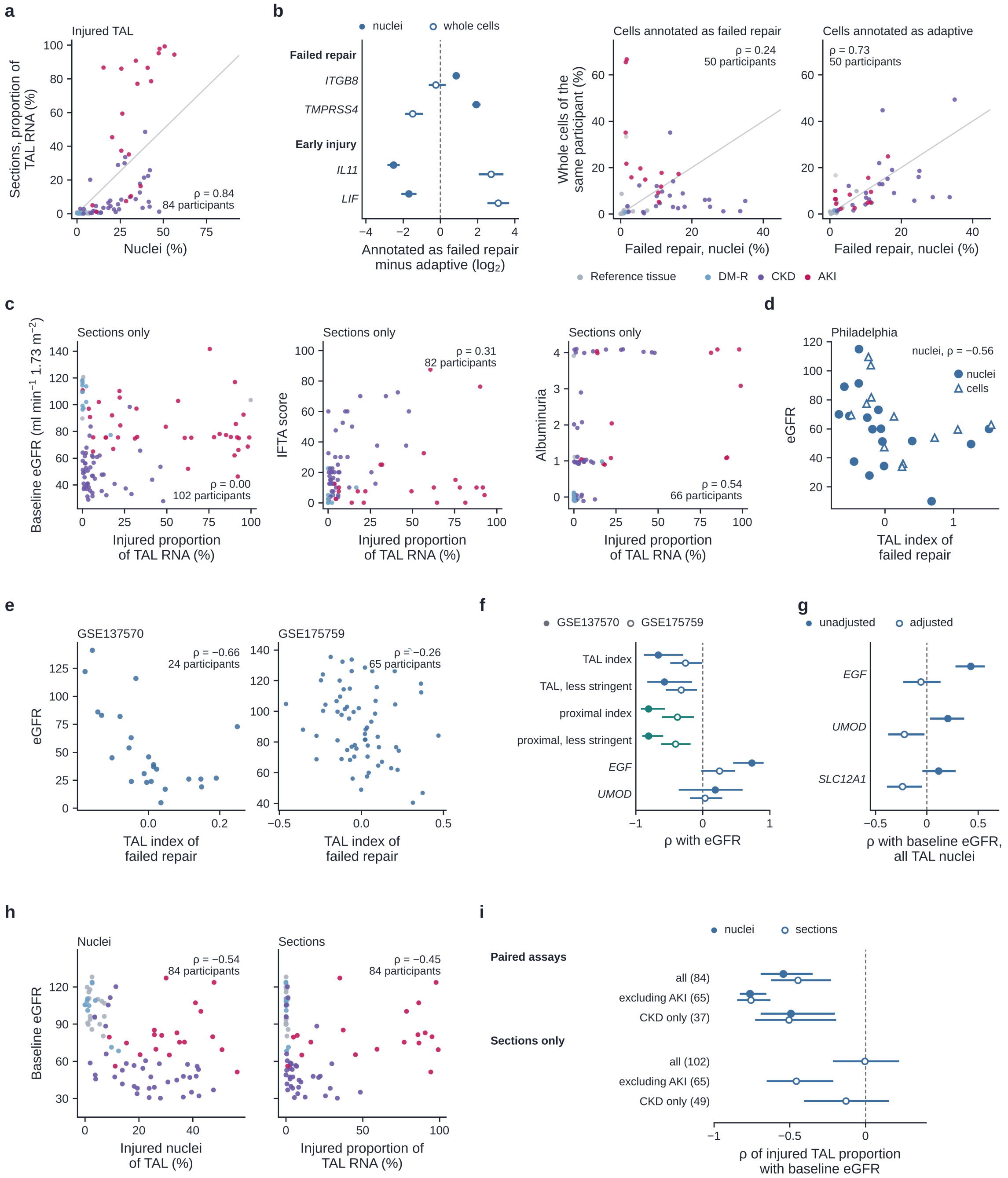



**Supplementary Fig. 8 | TAL injury and failed repair across assays, datasets and participants.** **a**, Proportion of injured cells among TAL nuclei and in the TAL RNA of sections in the 84 participants with paired assays. **b**, Annotation of TAL states in nuclei and whole cells. Left, $log_2$ difference in the expression of marker genes of failed repair and of early injury between cells annotated as failed repair and as adaptive in the same participant (mean, 95% CI; 109 participants for nuclei and 33 for whole cells, each with at least 20 cells of both states). Middle and right, participants with both preparations: whole cells annotated as failed repair or as adaptive versus failed-repair nuclei. The two annotations of whole cells were exchanged in all other analyses. **c**, Participants with sections only: injured proportion of TAL RNA versus baseline eGFR, IFTA score and albuminuria (categories of the clinical record). **d**, TAL index versus eGFR in the Philadelphia dataset. **e**, The same in two datasets of bulk biopsies. **f**, Rank correlation with eGFR in these datasets for the TAL index, for a second index with less stringent marker criteria, for the proximal indices, and for *EGF* and *UMOD*. **g**, Rank correlation of three genes in the TAL nuclei of a participant with baseline eGFR, without and with adjustment for the failed-repair proportion. **h**, Baseline eGFR versus the proportion of injured TAL in nuclei and in sections of the participants in **a**. **i**, Correlation of the proportion of injured TAL with baseline eGFR in participants with paired assays and in participants with sections only, for all participants, excluding AKI, and within CKD (number of participants). After exclusion of AKI, the two groups contain 65 different participants each. Bars, 95% CI; grey lines in **a** and **b**, equal proportions.

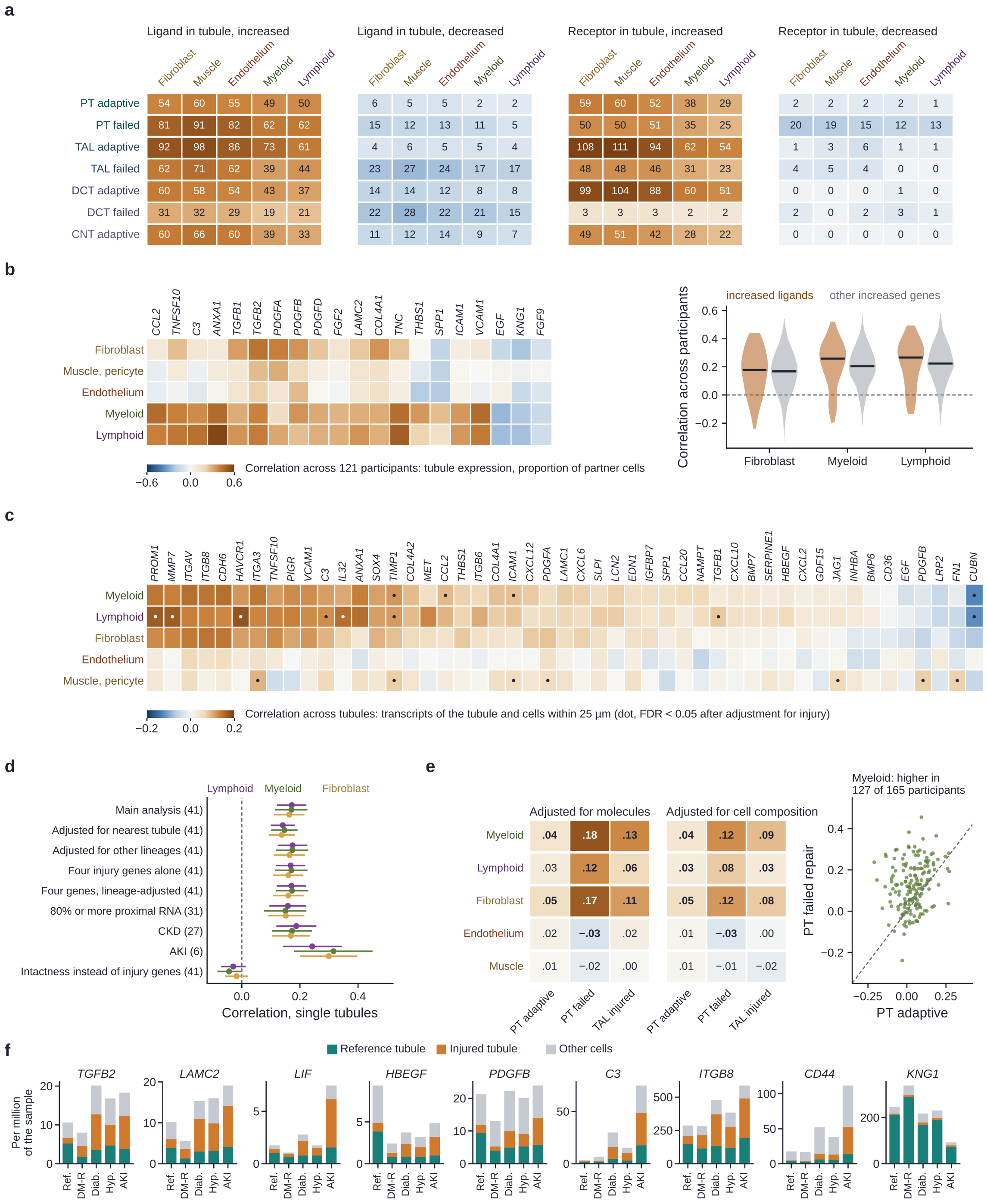


**Supplementary Fig. 9 | Ligands, receptors and neighbouring cells of injured tubules.** **a**, Ligand–receptor pairs with an upregulated or downregulated tubule gene, by segment, state and partner cell. **b**, Left, correlation across 121 patients of the expression of a gene in tubules with the proportion of partner cells, adjusted for condition, proportion of medulla, assay and depth. Right, the same for all 60 ligand genes upregulated in injured tubules and for the 1,170 other upregulated genes; bars, medians (rank-sum tests over genes, $P \geq 0.095$ for each of the three partner cell types). **c**, Correlation, across tubules in Xenium sections, of the proportion of a gene among the transcripts of the tubule with the number of surrounding cells. **d**, Association between injury and surrounding cells with other adjustments, and for tubule morphology; number of participants in brackets. **e**, Injured proportion of a spot and cells of its neighbours in Visium sections, adjusted for the number of molecules or additionally for the cell composition of the spot; bold, $P < 0.001$; right, myeloid cells in individual participants. **f**, Sources of nine further ligands and receptors by condition. Bars, 95% CI.

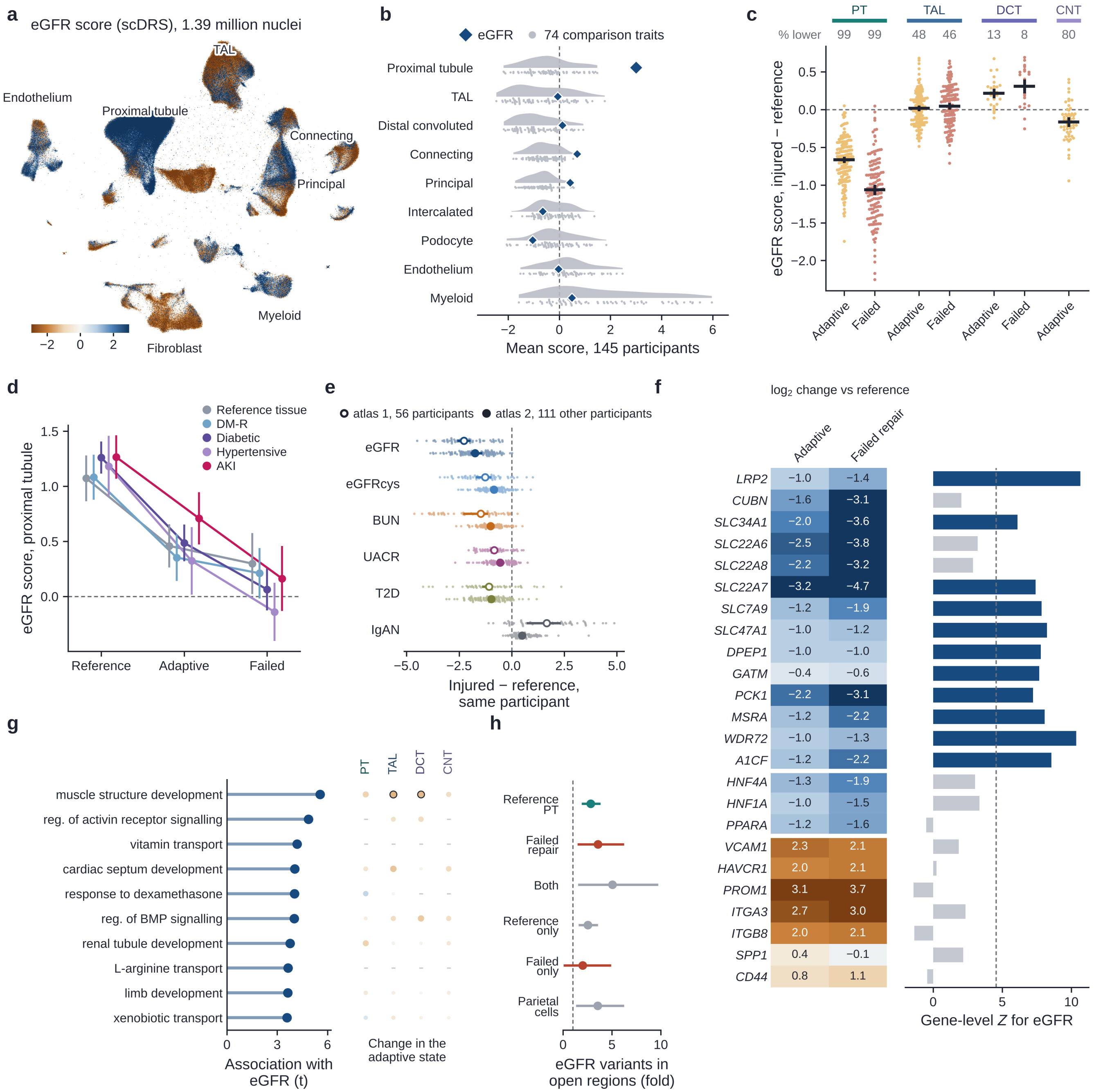


**Supplementary Fig. 10 | The eGFR score by cell type, state and condition with the published control genes.** **a**, Nuclei of the second atlas coloured by their eGFR score (scDRS). **b**, Mean score in participants of the second atlas for eGFR (diamonds) and for 74 comparison traits (dots and density) in nine cell types. **c**, Difference in score between injured and reference nuclei of the same participant. Dots, participants; bars, mean with 95% CI; numbers, proportion of participants with a lower score. **d**, Score of proximal tubule nuclei by state and condition; means over participants with 95% CI. **e**, Difference in score between injured and reference proximal tubule nuclei for six traits in two atlases. Dots, participants; circles, medians with 95% CI. **f**, Mean change of selected genes and their association with eGFR; dashed line, genome-wide significance. **g**, GO terms with the strongest association with eGFR, and their change in adaptive tubules. **h**, Enrichment of likely causal eGFR variants in regions of open chromatin relative to randomly displaced regions; 95% CI from resampling of signals. eGFRcys, eGFR from cystatin C; BUN, blood urea nitrogen; UACR, urine albumin-to-creatinine ratio; T2D, type 2 diabetes; IgAN, IgA nephropathy.

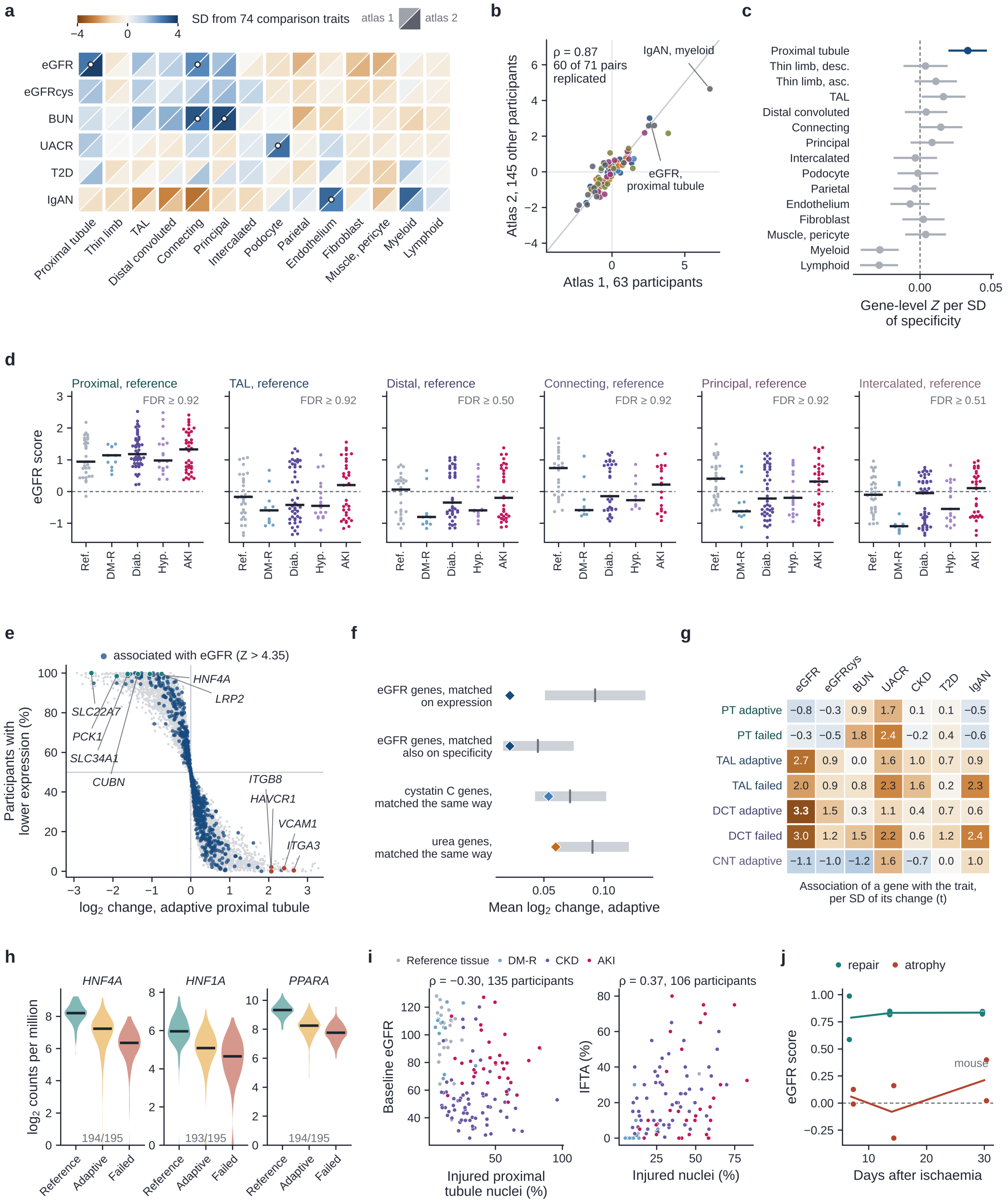


**Supplementary Fig. 11 | The eGFR score in two atlases, individual genes and mouse kidneys.** **a**, Kidney traits and cell types: distance from the 74 comparison traits in standard deviations, first atlas in the upper left triangle and second atlas in the lower right; circles, pairs that exceeded the comparison traits (empirical $P \leq 0.05$) at FDR < 0.05 in both. **b**, Mean scores of all pairs of trait and cell type in the two atlases. **c**, Change of gene-level $Z$ per standard deviation of the specificity of a gene for a cell type, for eGFR (16,816 genes). **d**, eGFR score of reference nuclei by condition. Dots, participants; bars, medians; numbers, lowest FDR versus DM-R. **e**, Median change of each gene in adaptive versus reference proximal tubule nuclei, and proportion of participants with lower expression. **f**, Mean change of genes associated with eGFR (diamonds) and of gene sets matched for expression, or for expression and specificity (bars, 95% range; line, mean). **g**, Association of genes with seven traits by their change in injury, adjusted for expression; bold, FDR < 0.05. **h**, Three transcription factors in participants of the second atlas; bars, medians; numbers, participants with lower expression in adaptive tubule nuclei. **i**, Proportion of injured proximal tubule nuclei versus baseline eGFR and IFTA. **j**, eGFR score of proximal tubule cells in mouse kidneys that undergo repair or atrophy after ischaemia; dots, animals. Bars, 95% CI.

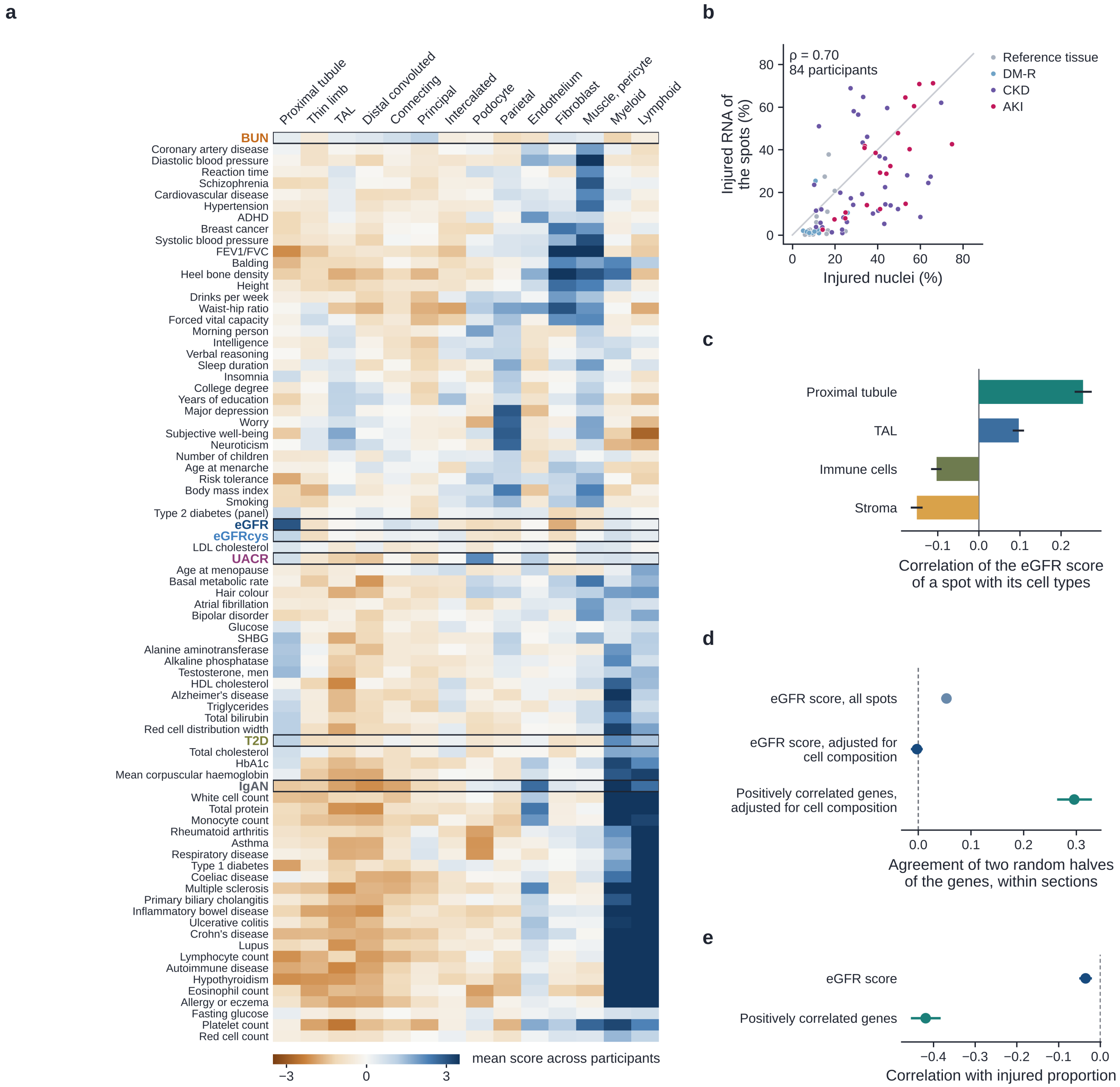


**Supplementary Fig. 12 | Scores of 80 traits, and the eGFR score in Visium spots.** **a**, Mean score of 80 traits in 14 cell types over the participants of the second atlas; outlined, kidney traits. **b**, Proportion of injured proximal tubule nuclei and injured proportion of proximal tubule RNA in the spots of the same participants. **c**, Within-section correlation of the eGFR score of a spot with its proportions of four cell types. **d**, Agreement within sections between scores from two random halves of the genes of a set. **e**, Correlation of the eGFR score, and of the genes that correlate with it, with the injured proportion, adjusted for cell composition. Bars, 95% CI over participants.

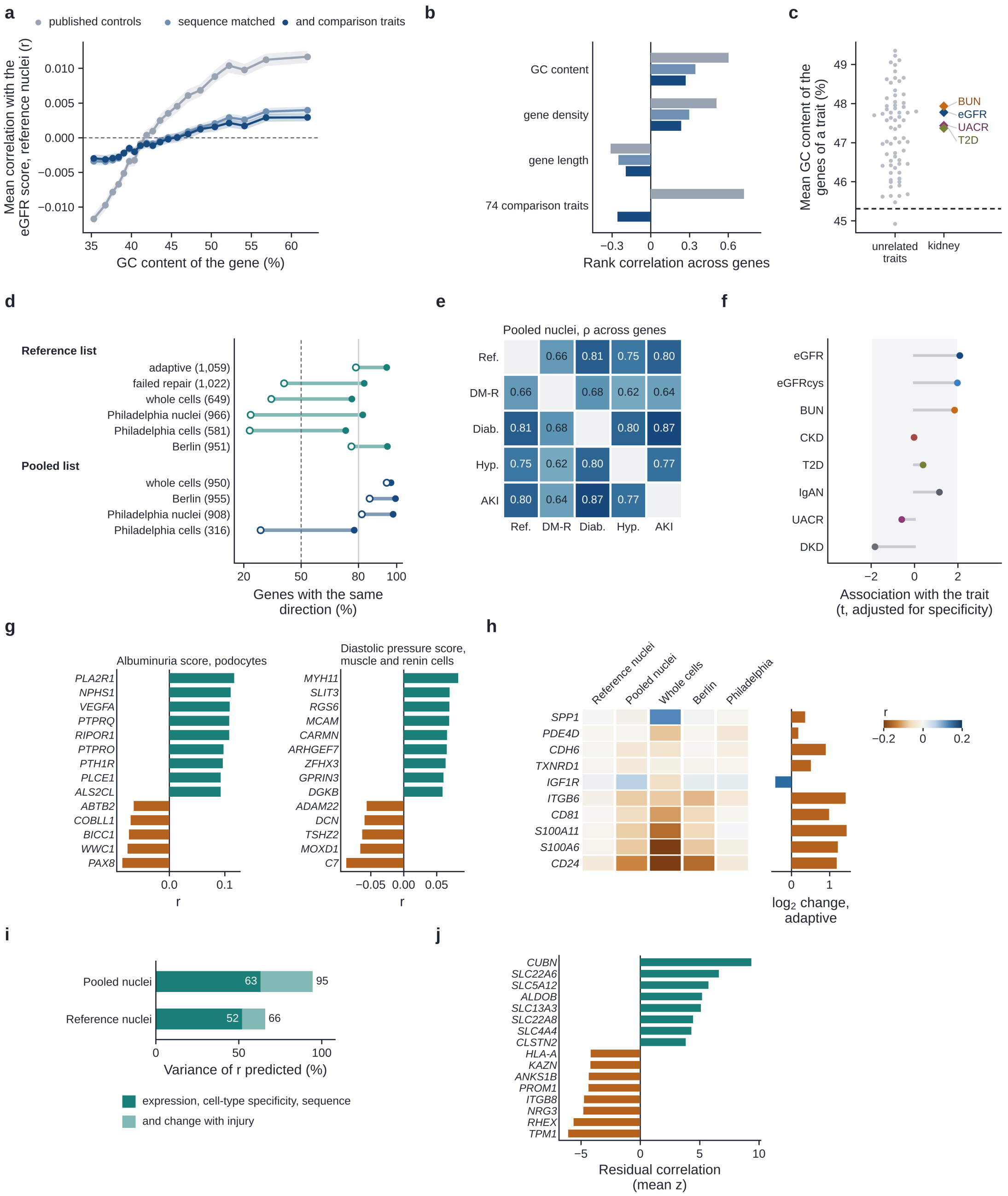


**Supplementary Fig. 13 | Genes correlated with the eGFR score: sequence properties, replication, conditions and other traits.** **a**, Mean correlation of genes with the eGFR score in reference proximal tubule nuclei by GC content, with the published control genes, with sequence-matched control genes, and with additional adjustment for the mean score of the 74 comparison traits; bands, 95% CI. **b**, Rank correlation, across genes, of the correlation with the score with properties of the gene. **c**, Mean GC content of the genes of each trait (grey, 68 unrelated traits); dashed line, all genes with statistics. **d**, Proportion of the evaluable genes of the two lists (number) with the same direction of correlation in other states, preparations and datasets (filled), and additionally with $P < 0.05$ (open); dashed line, 50%; grey line, 80%. The reference list is shown before the requirement for a consistent direction was applied. **e**, Agreement of the correlations between conditions in pooled nuclei. **f**, Association of a gene with a trait versus its correlation with the eGFR score, adjusted for proximal specificity; shaded, $|t|$ below 2. **g**, Genes positively or negatively correlated with the scores of albuminuria in podocytes and of diastolic blood pressure in smooth muscle and renin cells. **h**, Ten genes named as targets in a previous study[27]: correlation with the score and change in adaptive proximal tubule. **i**, Variance of the correlations across genes predicted out of fold from gene properties and from the change with injury. **j**, Genes with the largest residual correlation after this prediction and the same sign in four datasets (mean $z$). Abbreviations as in Supplementary Fig. 10.

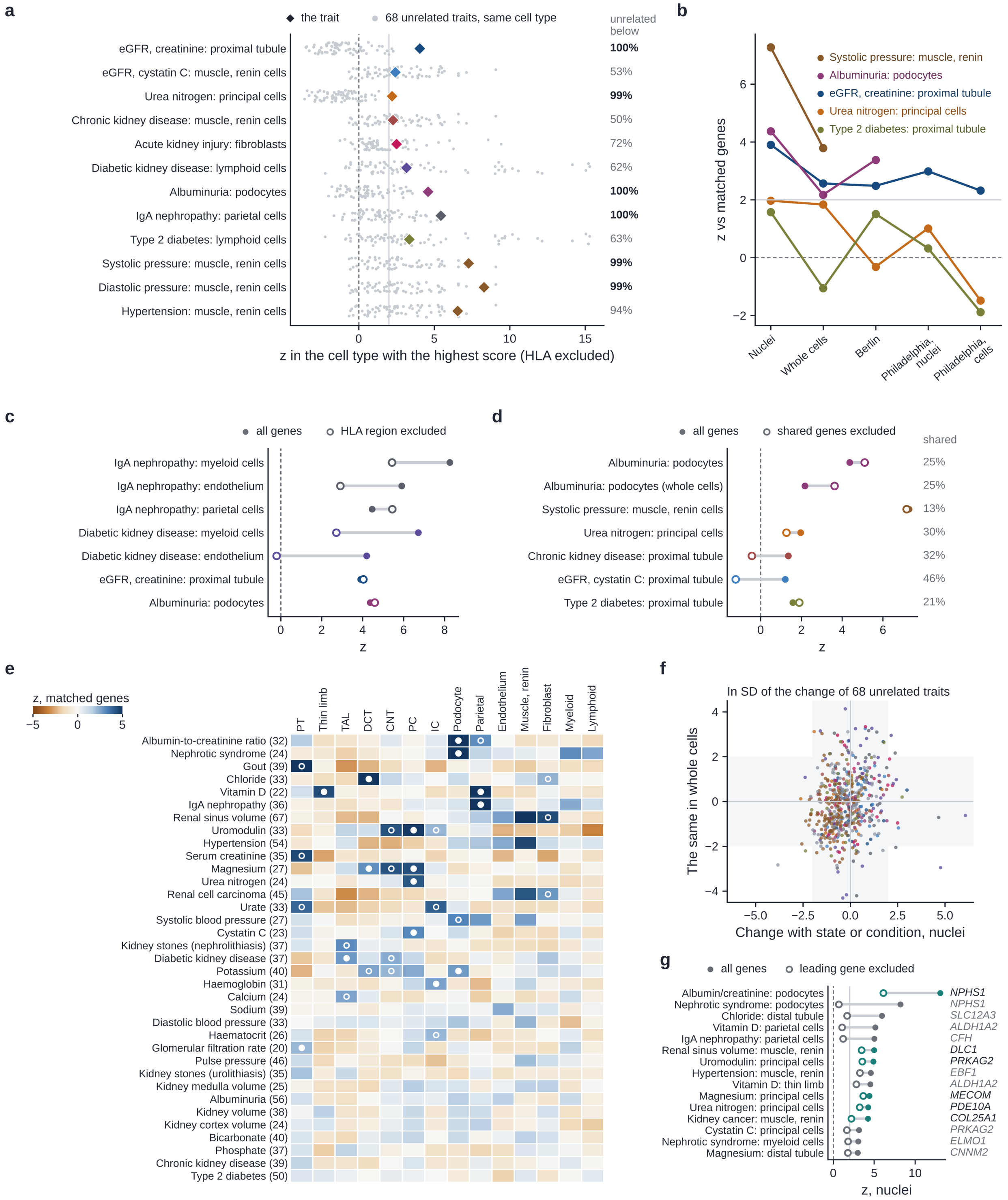


**Supplementary Fig. 14 | Kidney traits other than eGFR. a**, Each trait in the cell type with its highest score, compared with 68 unrelated traits in the same cell type; right, percentage of unrelated traits with a lower score; bold, at least 95% with $z \geq 2$. **b**, Five pairs of trait and cell type in other datasets of nuclei and cells. **c**, Scores with and without the HLA region. **d**, Scores with and without the genes shared with eGFR; right, percentage of shared genes. **e**, Traits derived from the GWAS Catalog (number of genes) in 14 cell types. Dots, $z \geq 2$ and above 95% of 17 unrelated traits derived in the same way; filled, $z \geq 2$ also in whole cells. **f**, Change of each trait with state and condition, in standard deviations of the change of unrelated traits, in nuclei and in whole cells. **g**, Pairs in **e** that were reproduced in whole cells, with all genes and without the gene with the largest contribution (named); green, $z \geq 2$ retained in nuclei and in whole cells.

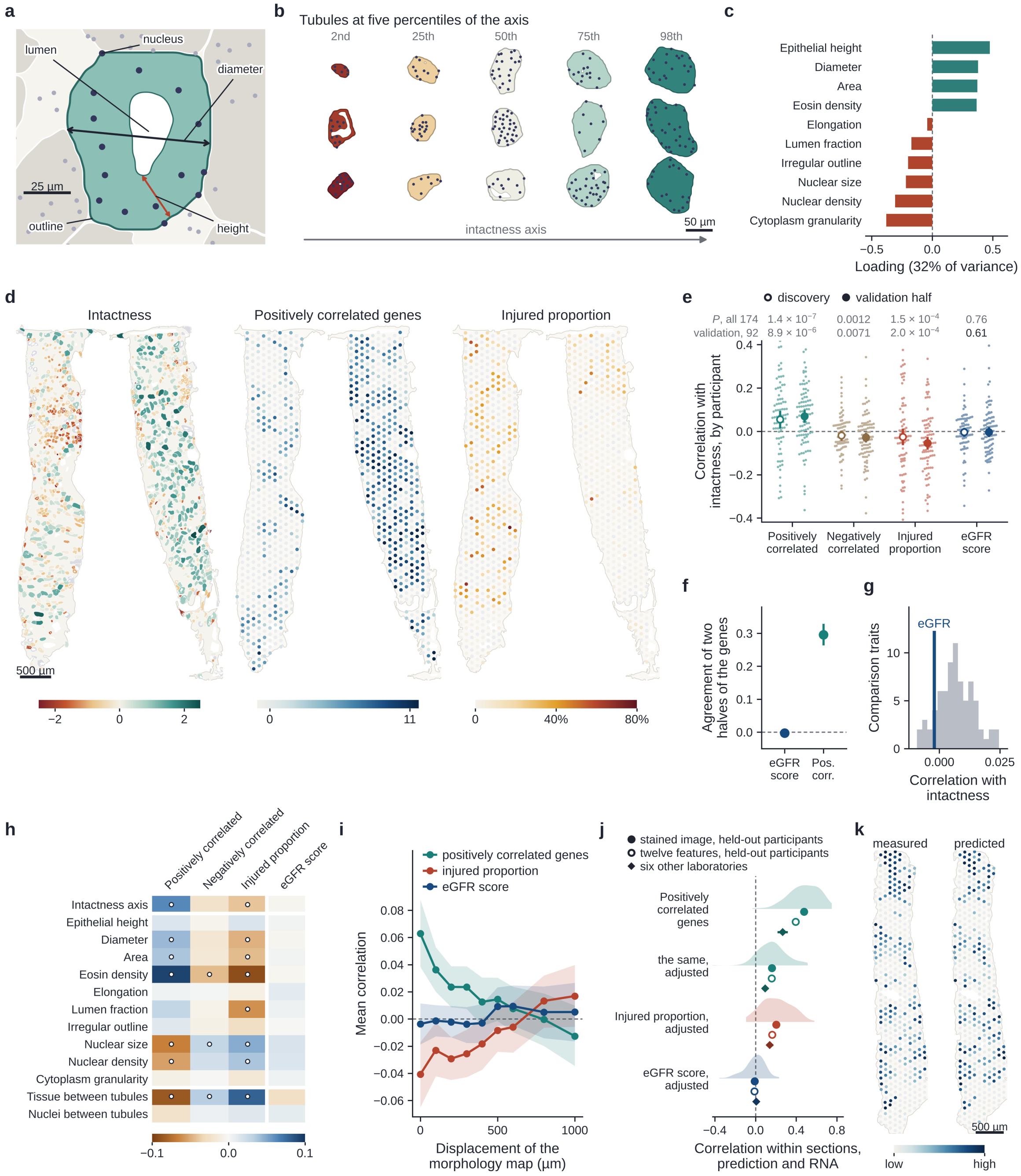


**Supplementary Fig. 15 | Tubule morphology and gene expression in 55-µm Visium spots.** **a**, One segmented tubule and four of the features. **b**, Tubules at five percentiles of the intactness axis, drawn from their outlines at the same scale; dots, nuclei. **c**, Loadings of the axis. **d**, Two tissue pieces of one Visium section: intactness of each tubule, score of the genes positively correlated with the eGFR score (Supplementary Methods), and injured proportion of the proximal tubule RNA of each spot; grey, not used. **e**, Partial correlation with intactness within sections, adjusted for cell composition. Dots, participants (174); circles, mean with 95% CI in the two halves of the participants; numbers, $P$ values for all participants and for the validation half (eGFR score, test 1 in Supplementary Table 3). **f**, Agreement between scores from two random halves of the genes of a set in spots, adjusted for cell composition. **g**, Mean correlation for eGFR and for the 74 comparison traits (test 2 in Supplementary Table 3). **h**, Correlation of each feature of the tubules with each RNA measure; circles, $P < 0.05$ after Bonferroni correction for all cells of the map. **i**, The correlations in **e** after displacement of the morphology map along the section. **j**, An image model trained in half of the participants and applied to the other half (92 participants): correlation within sections between prediction and RNA. Density, participants; circles, mean with 95% CI, for the model of the stained image (filled) and of twelve features (open); diamonds, 38 sections of six other laboratories (Supplementary Fig. 21). The first row is adjusted only for the number of molecules. **k**, Measured and predicted expression of genes positively correlated with the score in one of these participants (correlation 0.65; median participant, 0.49).

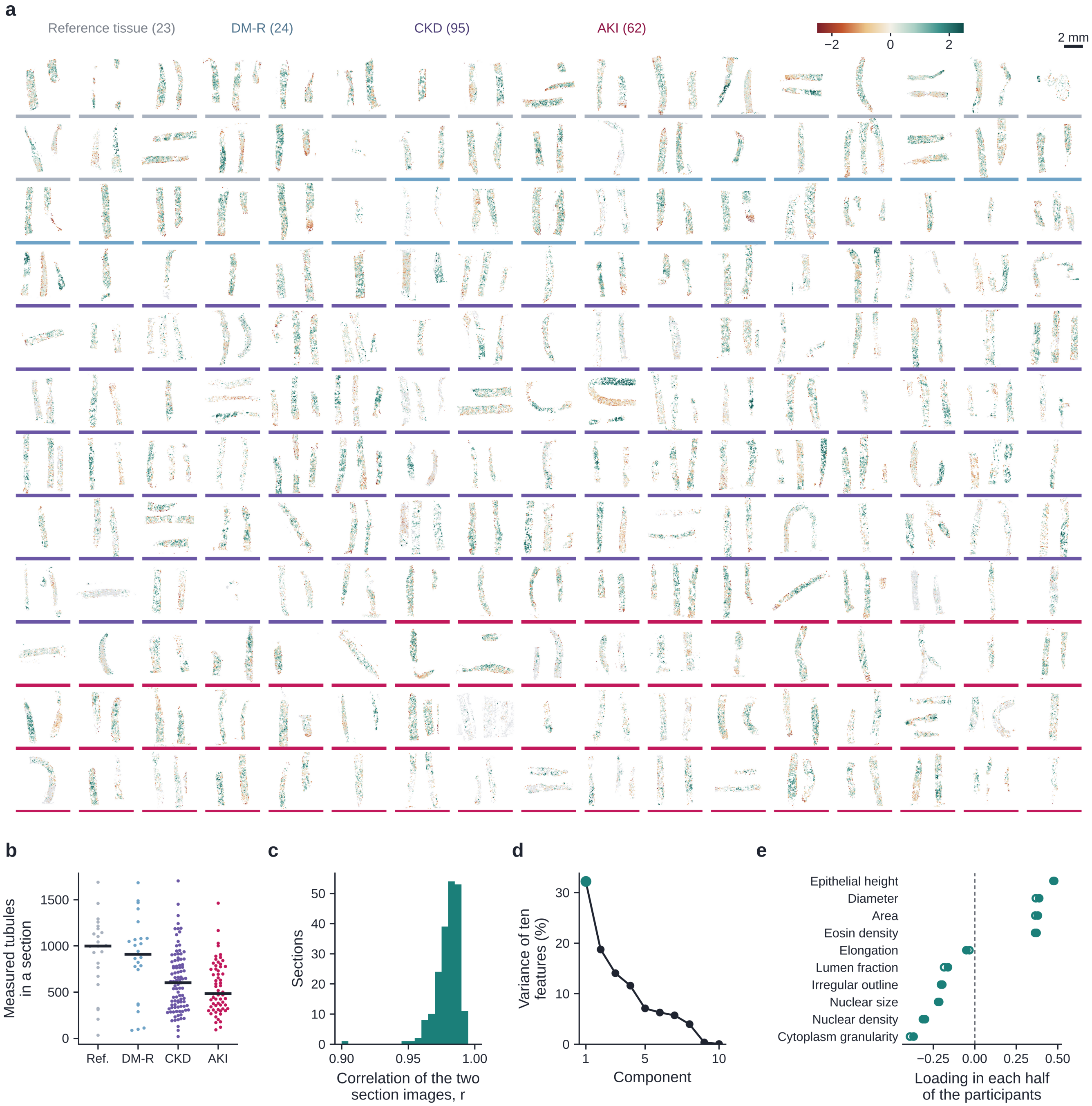


**Supplementary Fig. 16 | Visium sections and the axis of morphological intactness.** **a**, Tubules of all 204 sections, drawn from their outlines and coloured by intactness; grey, tubules not used. Bars, enrolment group. **b**, Number of measured tubules per section. **c**, Correlation between the full-resolution stained image and the image that carries the positions of the spots. **d**, Variance explained by the principal components of the ten features. **e**, Loadings of the first component derived in each half of the participants.

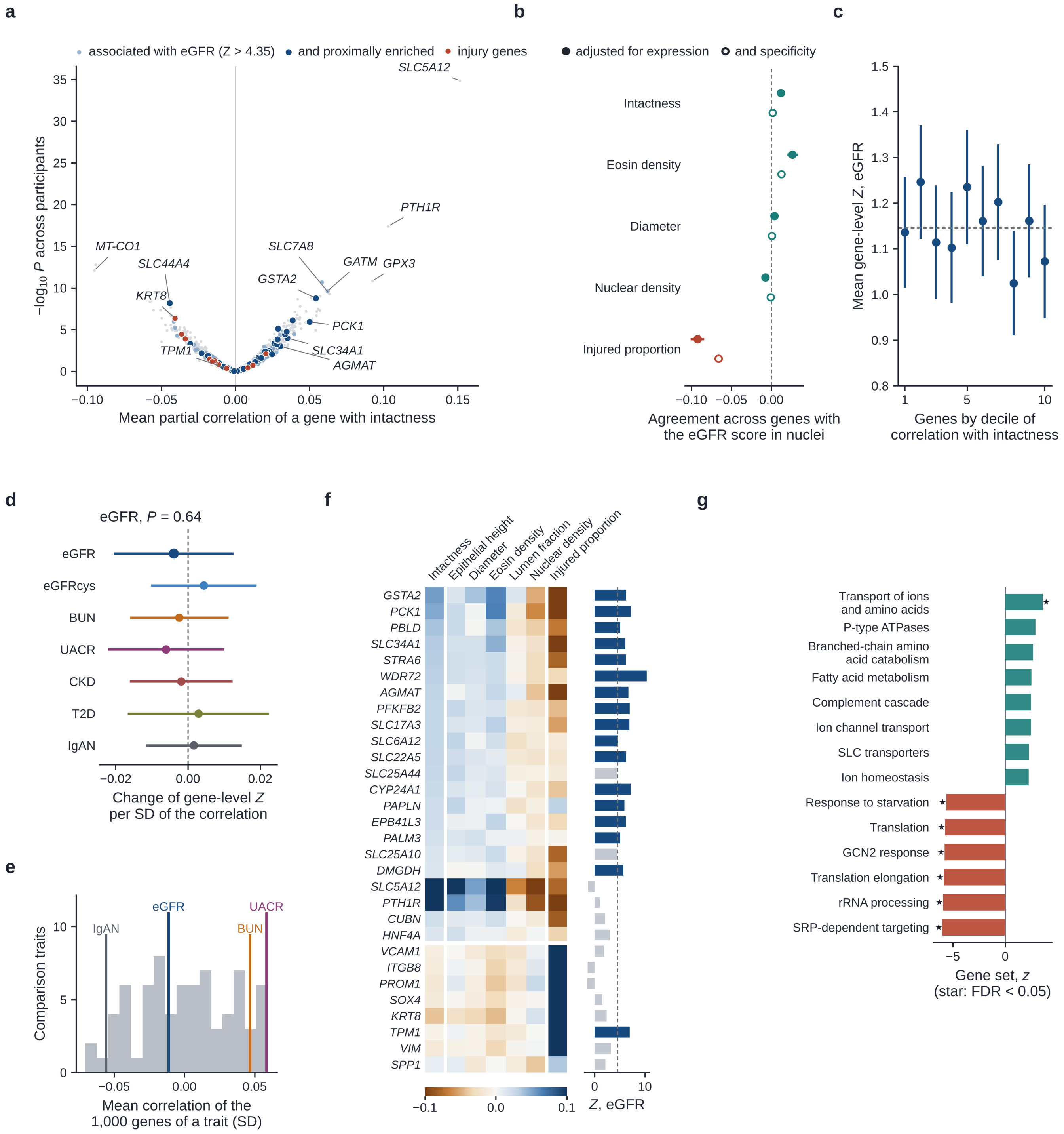


**Supplementary Fig. 17 | Genes associated with tubule morphology in Visium spots.** **a**, Mean partial correlation of 12,520 genes with intactness and $P$ value over participants. **b**, Agreement across genes between the correlation with the eGFR score in nuclei and the correlation with a feature in spots, adjusted for expression (filled) and additionally for proximal specificity (open). **c**, Mean gene-level association with eGFR by decile of the correlation with intactness. **d**, Regression of gene-level association with eGFR (test 3 in Supplementary Table 3) and with six other traits on the correlation with intactness. **e**, Mean correlation with intactness of the genes of kidney traits and of the 74 comparison traits. **f**, Selected genes: correlation with morphological features and with the injured proportion, and gene-level association with eGFR; dashed line, genome-wide significance. **g**, Gene sets with the largest shift. Bars, 95% CI.

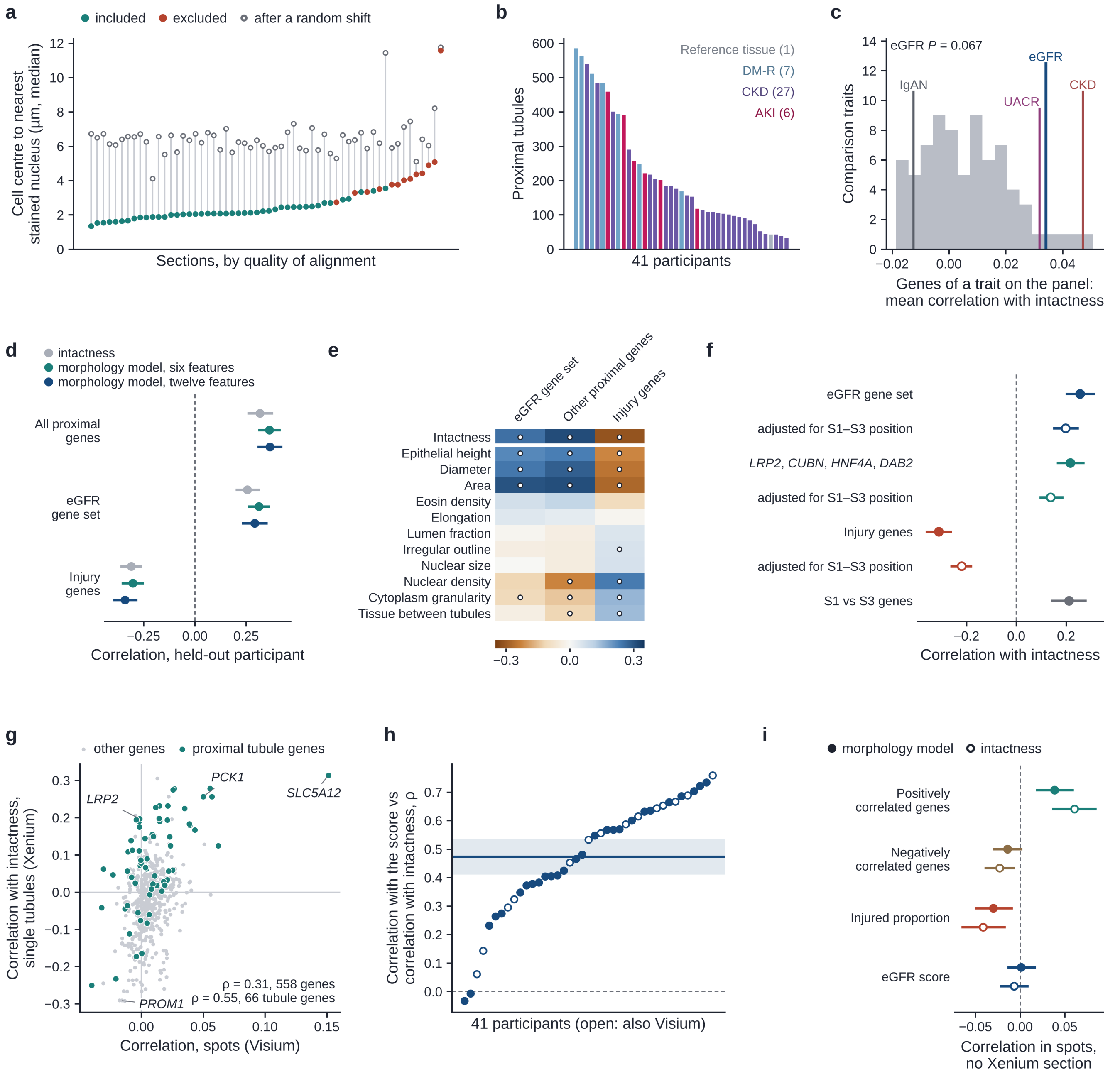



**Supplementary Fig. 18 | Single tubules in Xenium sections: alignment, sensitivity analyses and agreement with Visium spots.** **a**, Alignment of cells with the stained image: median distance from a cell centroid to the nearest stained nucleus, and the same after a random shift (two sections above 15 µm are not shown). **b**, Proximal tubules per participant. **c**, Mean correlation with intactness of the genes of each trait on the panel, for kidney traits and the 74 comparison traits. **d**, Correlation of intactness and of two morphology models with three gene sets; each participant was evaluated by a model trained on the others. **e**, Correlation of each feature with each gene set; circles, $P < 0.05$ after Bonferroni correction for all cells of the map. **f**, The association with adjustment for the position along the proximal tubule, estimated as the expression of S1 genes minus that of S3 genes; last row, correlation of this position with intactness. **g**, Correlation of genes with morphology in spots and in single tubules. **h**, Agreement, by participant, between the correlation of genes with the eGFR score (Supplementary Methods) and their correlation with morphology. **i**, The morphology model and intactness in the Visium spots of participants without a Xenium section. Correlations with intactness are partial rank correlations within participants, adjusted for the number of transcripts and the proportion of other lineages. Bars and bands, 95% CI.

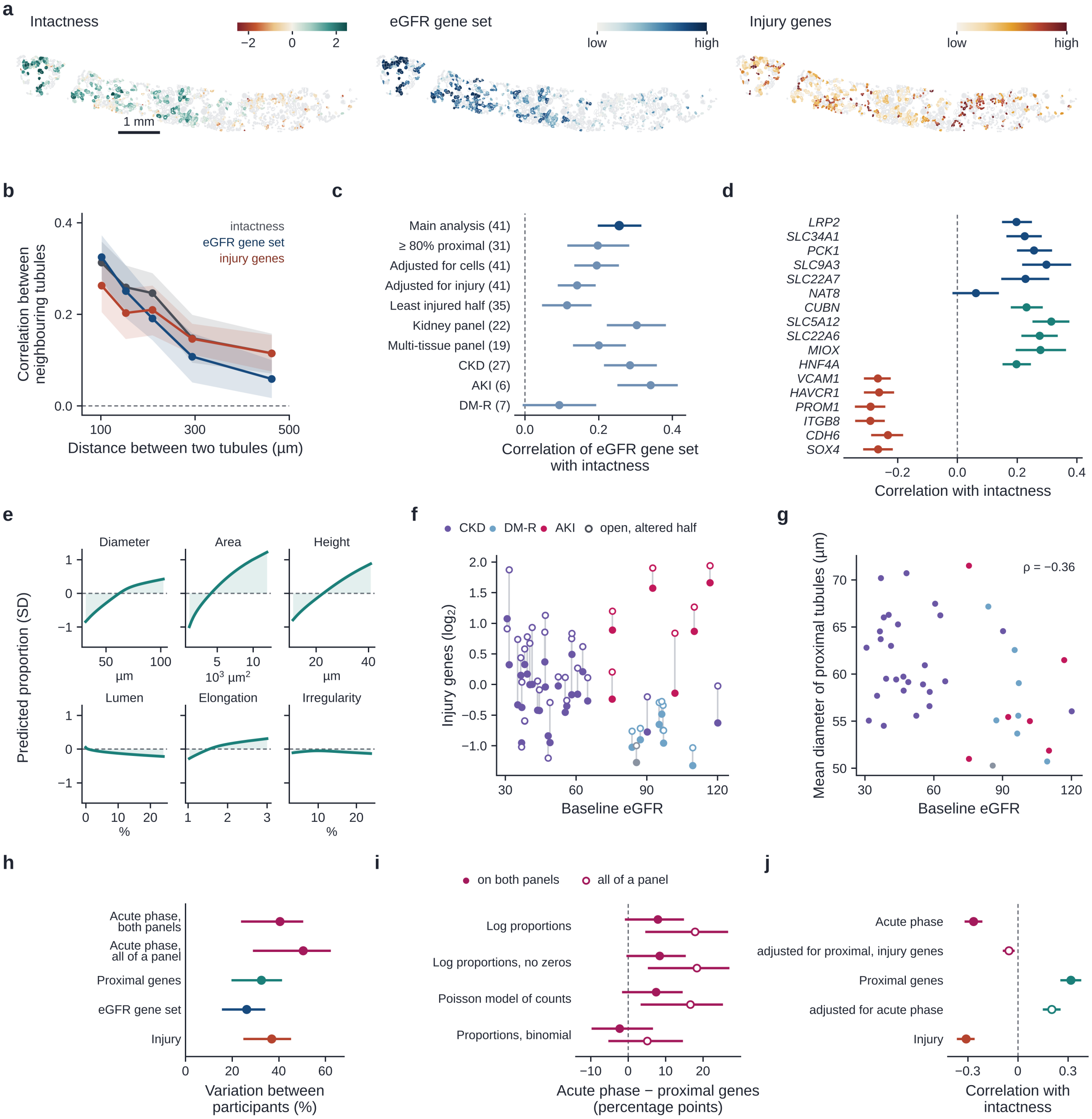


**Supplementary Fig. 19 | Single tubules: neighbours, sensitivity analyses and differences between kidneys.** **a**, A second Xenium section, coloured as in Fig. 7a. **b**, Correlation between a proximal tubule and its nearest, second, third, fifth and tenth nearest other proximal tubule, by median distance. Neighbouring outlines can belong to the same convoluted tubule. **c**, Sensitivity analyses for the eGFR gene set; number of participants in brackets. **d**, Single genes: mean correlation with intactness over participants. **e**, The morphology model: contribution of each feature to the predicted proportion of proximal transcripts. **f**, Injury genes in the more intact (filled) and the more altered half (open) of the proximal tubules of each kidney, relative to the mean of the gene panel, versus baseline eGFR, which in AKI predates the event; grey, one participant with reference tissue. Without AKI ($n = 35$), $\rho = -0.55$ (95% CI −0.76 to −0.23) for the intact and −0.50 (−0.74 to −0.19) for the altered half; in all participants, −0.22 (−0.54 to 0.13) and −0.16 (−0.49 to 0.20). **g**, Mean diameter of the proximal tubules of a participant versus baseline eGFR ($\rho$, Spearman correlation; without AKI, −0.30, 95% CI −0.60 to 0.06). On one scale for all kidneys, mean intactness, which includes size, also increased with declining eGFR ($\rho = -0.39$, −0.67 to −0.06). **h**, Acute-phase genes in single tubules: estimated proportion of the variation in the transcript proportion of a gene set that lies between participants, based on log-transformed proportions. Four of the 41 genes of the programme are on both panels and nine on one or both. **i**, Difference between this value and that of the proximal genes by four methods: log-transformed proportions, the same without tubules that have no transcript of the set, a Poisson model of the counts, and untransformed proportions with a binomial counting term. **j**, Correlation of each gene set with intactness within participants, without and with adjustment for proximal and injury genes. In **h**–**j**, proximal genes include the eGFR gene set. Correlations with intactness are partial rank correlations within participants, adjusted for the number of transcripts and the proportion of other lineages unless stated otherwise. Bands and bars, 95% CI.

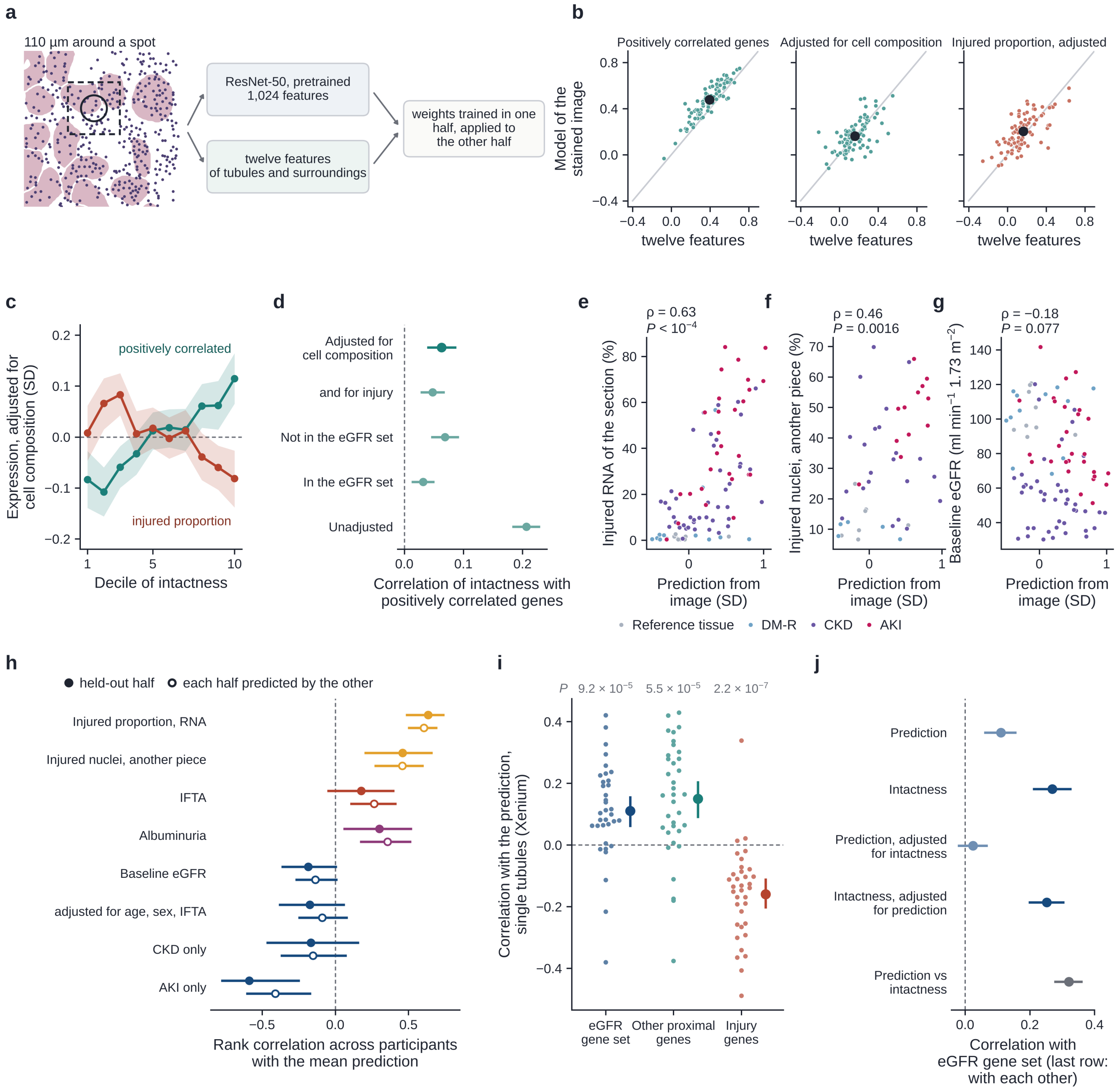



**Supplementary Fig. 20 | An image model in held-out participants and in Xenium sections.** **a**, Training of the model. The square is drawn from outlines; the network used the stained image. **b**, Correlation within sections of prediction and measurement for each participant of the held-out half (92 participants), for the model of the stained image and of twelve features; black, mean with 95% CI. **c**, Expression of the genes positively correlated with the score and injured proportion by decile of intactness. **d**, Association of intactness with these genes under other adjustments. **e–g**, Mean prediction of a participant of the held-out half versus the injured proportion of the RNA of the same section, the proportion of injured nuclei in another piece of the biopsy, and baseline eGFR. This model was trained on the injured proportion without scaling within sections. **h**, The same for all outcomes, with each half predicted by a model trained in the other (open). **i**, The model in **b** (adjusted for cell composition), trained on Visium spots and applied to single proximal tubules of Xenium sections; dots, participants outside its training half. **j**, Prediction and intactness of the same tubules, each alone and adjusted for the other. Bars and bands, 95% CI.

**a**

| Series | Laboratory | Tissue | Block | n |
| --- | --- | --- | --- | --- |
| GSE250138 | Hamburg | vasculitis, tumour-free | fixed | 22 |
| GSE304669 | Loma Linda | transplant rejection | fixed | 4 |
| GSE333529 | Dartmouth | lupus nephritis | fixed | 4 |
| GSE302677 | Nanjing | vasculitis, children | frozen | 3 |
| GSE228169 | Alabama | AKI | frozen | 2 |
| GSE226533 | Alabama | AKI | frozen | 2 |
| GSE261545 | St. Louis | diabetic kidney disease | fixed | 1 |
| GSE307817 | Indiana | surgery and biopsies | fixed | 12 |

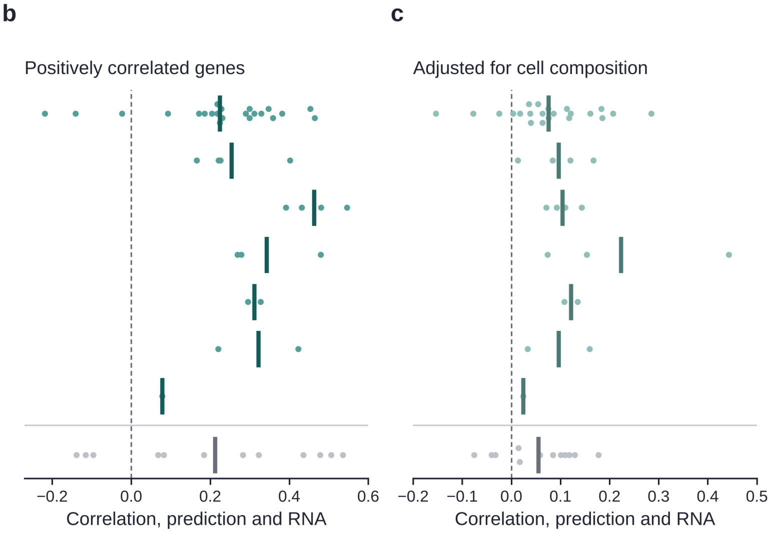


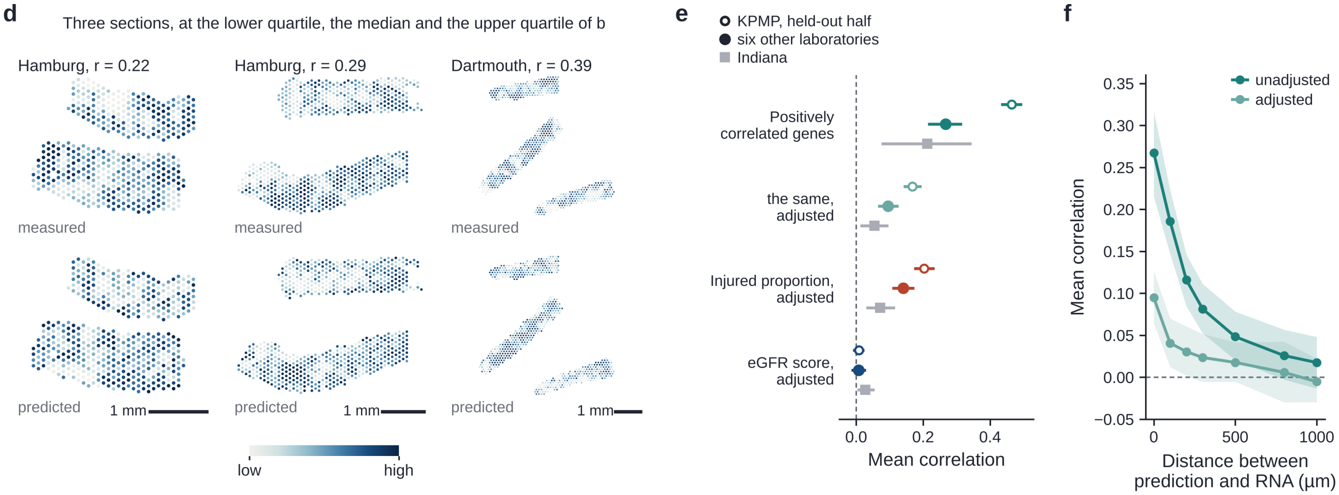


**Supplementary Fig. 21 | The image model in sections of other laboratories.** **a**, Datasets of the Gene Expression Omnibus with the number of sections; block, formalin-fixed or frozen tissue. The Indiana laboratory also prepares KPMP sections. **b**, Correlation within each section between the prediction from the published low-resolution image and the score of the genes positively correlated with the eGFR score, adjusted for the number of molecules. Dots, sections; lines, means. **c**, The same with additional adjustment for cell composition. **d**, Three sections in **b**: measured and predicted expression, by rank. **e**, Mean correlation for the four targets in the held-out half of the KPMP participants, in the 38 sections of the six other laboratories and in the 12 sections from Indiana. **f**, The same correlation when prediction and RNA were taken from spots at a distance along the grid, sections of the six laboratories, without and with adjustment for cell composition. Bars and bands, 95% CI.

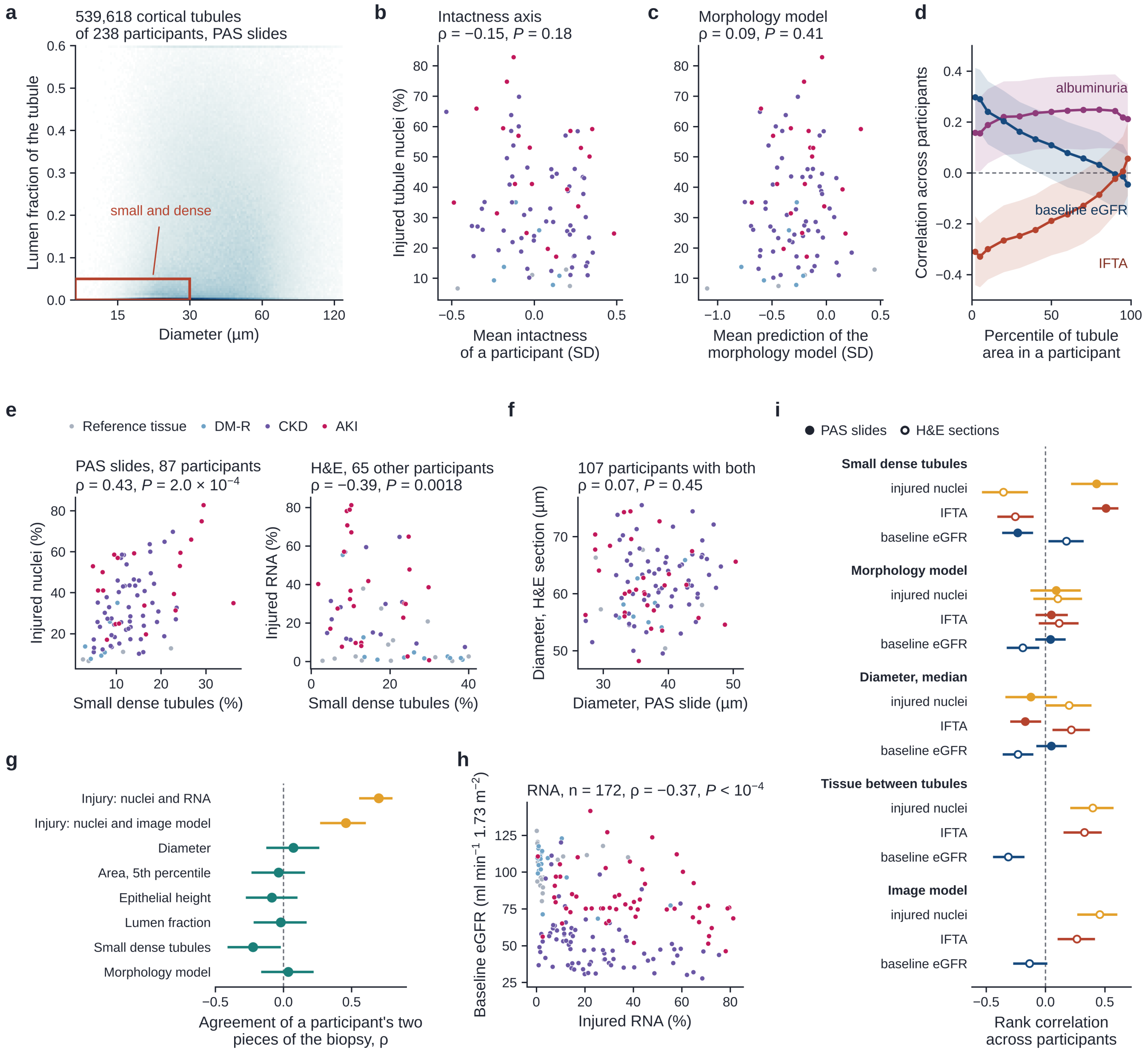



**Supplementary Fig. 22 | Tubule morphology and gene expression across participants.** **a**, Diameter and lumen fraction of cortical tubules on PAS slides; box, small dense tubules. **b**, Mean intactness of a participant's cortical tubules versus the proportion of injured proximal tubule nuclei (test 4 in Supplementary Table 3). **c**, The same for the mean prediction of the morphology model trained in Xenium sections. **d**, Correlation across participants of baseline eGFR, albuminuria and IFTA with each percentile of a participant's tubule area. **e**, Proportion of small dense tubules versus injury on PAS slides and in H&E sections of other participants. **f**, Median diameter in participants with both preparations. **g**, Agreement of two pieces of the same participant's biopsy: injured proportion in nuclei and in spatial RNA, injured nuclei and the prediction from the H&E image by a model trained without the participant, and features of morphology on the PAS slide and the H&E section. **h**, Injured proportion of proximal tubule RNA versus baseline eGFR. **i**, Rank correlations across participants for four features of the outlines and for the image model. Correlations are Spearman's $\rho$; bars and bands, 95% CI.

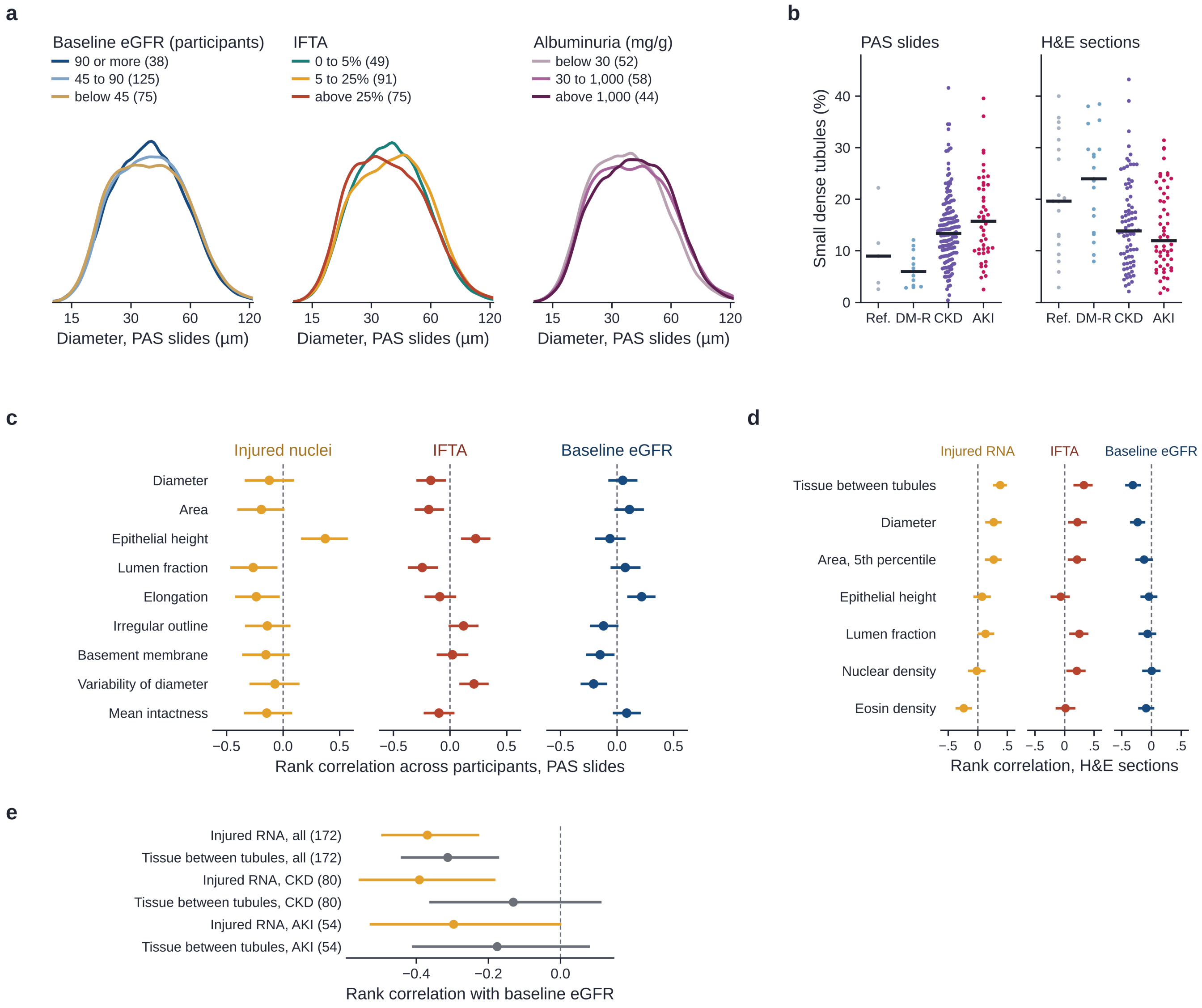


**Supplementary Fig. 23 | Tubule morphology by clinical group and preparation.** **a**, Diameter of cortical tubules on PAS slides by baseline eGFR, IFTA and albuminuria (each participant has equal weight). **b**, Small dense tubules by enrolment group in the two preparations. **c**, Each feature on PAS slides versus injured nuclei, IFTA and baseline eGFR. **d**, Each feature in H&E sections versus injured RNA, IFTA and baseline eGFR. **e**, Injured proportion of RNA and tissue between tubules versus baseline eGFR, in all participants and within CKD and AKI. Bars, 95% CI.

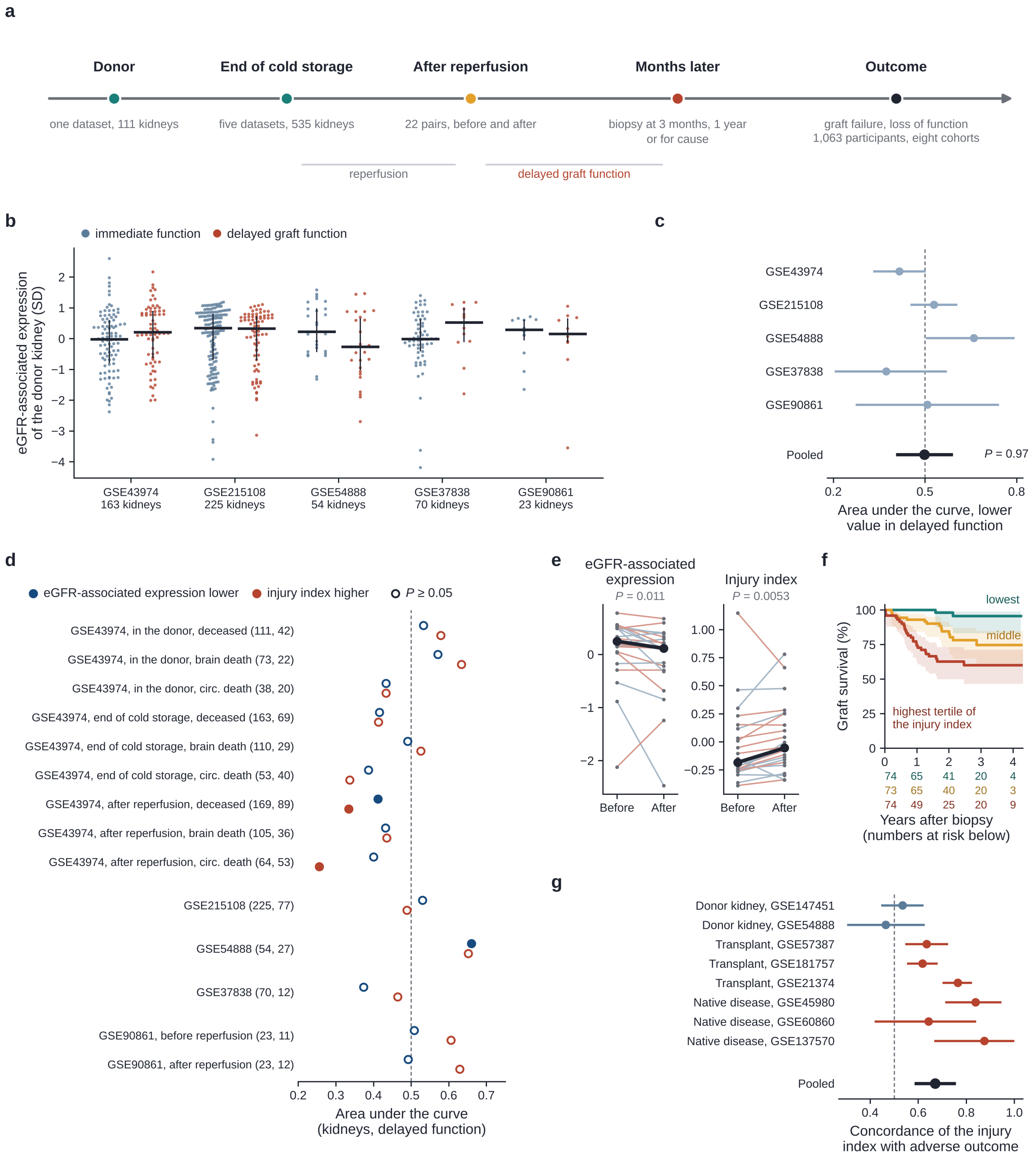


**Supplementary Fig. 24 | Donor kidneys, delayed graft function and outcome.** **a**, Time points and datasets. **b**, Expression of eGFR-associated genes in donor kidneys before transplantation. Dots, kidneys; bars, medians and quartiles. **c**, Area under the curve for delayed graft function in five datasets and pooled (test 5 in Supplementary Table 3); values above 0.5, lower expression in kidneys with delayed function. **d**, Area under the curve for each dataset, time point and donor type (kidneys, kidneys with delayed function); values above 0.5, lower expression of eGFR-associated genes or a higher injury index in kidneys with delayed function; filled, $P < 0.05$. **e**, Kidneys sampled before and after reperfusion (22 pairs; red, delayed function; black, medians; Wilcoxon signed-rank test). **f**, Graft survival by tertile of the proximal injury index in biopsies for cause (GSE21374); bands, 95% CI; numbers, grafts at risk. **g**, Concordance of the proximal injury index with adverse outcome in eight cohorts and pooled (random effects). The index in **f** and **g** comprises 266 genes, and the proximal index in Fig. 4 comprises 226 genes (Supplementary Methods). Bars, 95% CI.

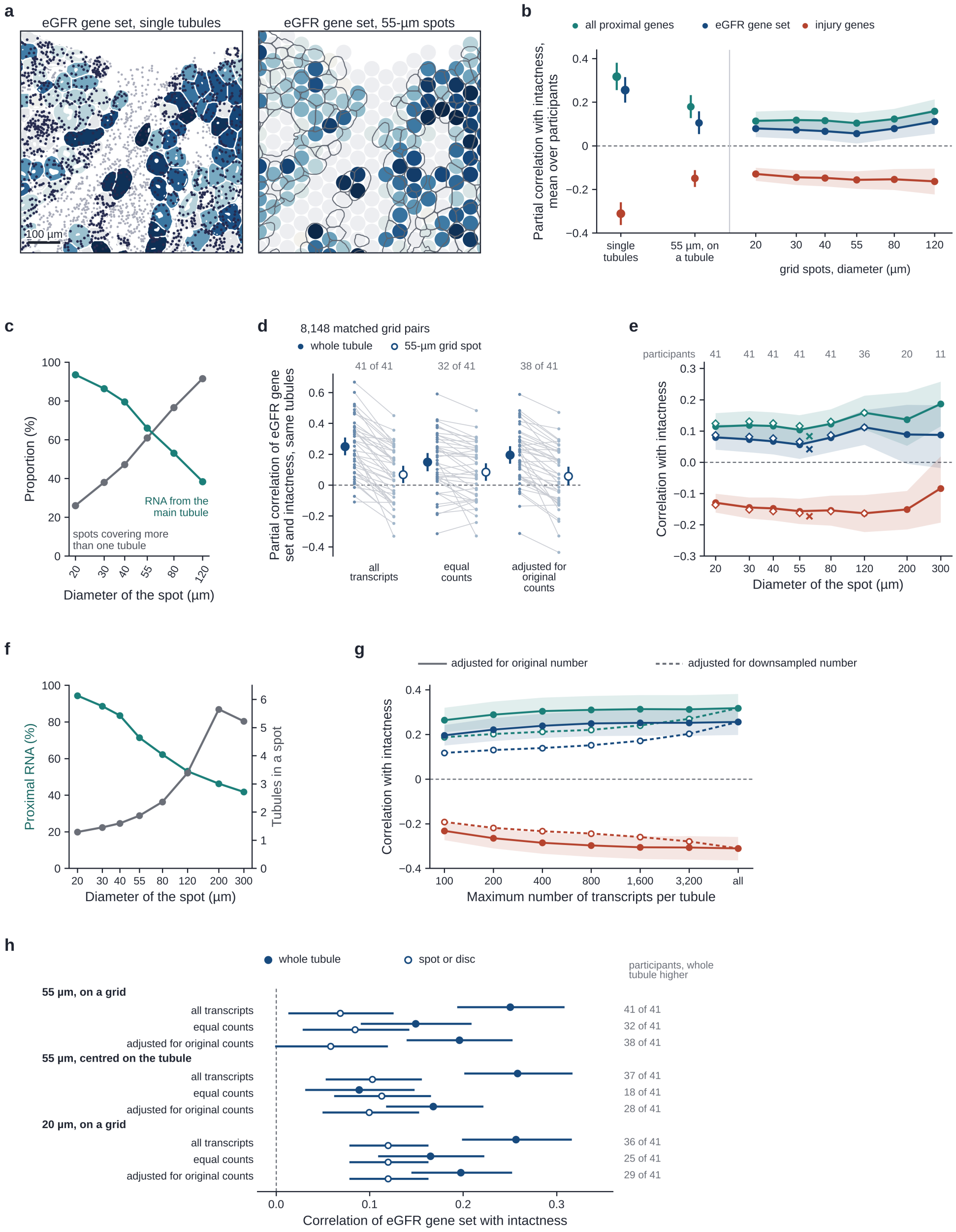


**Supplementary Fig. 25 | Morphology and expression in single tubules and in areas of different size.** **a**, The region in Fig. 7b: the eGFR gene set in single tubules and in simulated 55-µm spots. **b**, Partial rank correlation of intactness with three gene sets within participants for single tubules ($n$ = 8,924), 55-µm discs centred on a tubule and grid spots (means over 41 participants; 36 at 120 µm). All proximal genes include the eGFR gene set. **c**, Grid spots covering more than one tubule, and percentage of RNA from the tubule that contributes most. **d**, The same 8,148 tubules analysed whole (filled) and through one grid spot (open), both compared with the intactness of the tubule. Lines, participants; circles, means; numbers, participants with a higher correlation for whole tubules. Left, all transcripts. Middle, equal transcript counts. Right, adjustment for the original counts. **e**, Correlation with intactness for discs of 20–300 µm: all proximal genes including the eGFR gene set (green), the eGFR gene set (blue) and injury genes (red). Circles, all participants with at least 30 eligible discs (numbers above); open diamonds, the 36 participants with every size up to 120 µm; crosses, the same 55-µm discs with intactness from proximal tubules alone. **f**, Proximal proportion of the RNA and number of tubules in a disc (tubules covering at least 5% of the disc). **g**, Correlation with intactness of whole tubules after downsampling to at most 100–3,200 transcripts, adjusted for the downsampled number (open, dashed) or additionally for the original number (filled); colours as in **e**. **h**, The same tubules analysed whole and through 55-µm discs centred on a tubule and grid spots of 55 and 20 µm, compared as in **d**: all transcripts, equal transcript counts, and adjustment for the original counts; right, participants with the higher correlation for the whole tubule. Correlations are adjusted for the number of transcripts and the proportion of other lineages unless stated otherwise. Bands and bars, 95% CI.

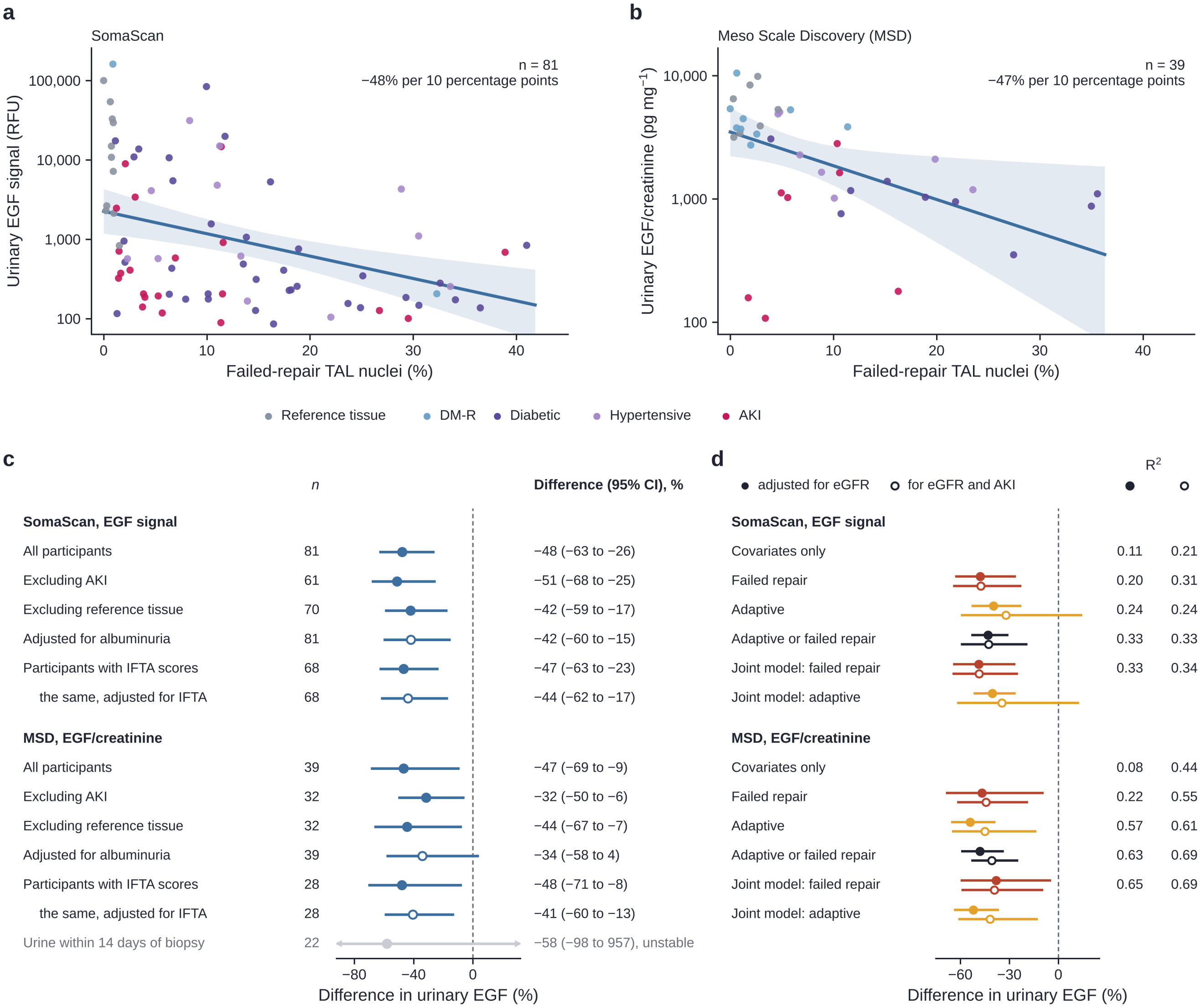


**Supplementary Fig. 26 | Urinary EGF and failed repair of the TAL.** **a,b**, Urinary EGF and proportion of failed-repair TAL nuclei in 81 participants with SomaScan data (**a**) and in 39 other participants with MSD data (**b**). Lines, linear models at the mean baseline eGFR; bands, 95% CI. RFU, relative fluorescence units. **c**, Difference in urinary EGF per increase of 10 percentage points in the proportion of failed-repair TAL nuclei, adjusted for baseline eGFR and, where stated, for albuminuria or IFTA (open symbols). Grey, participants whose MSD specimen was collected within 14 days before biopsy; the interval exceeds the axis. **d**, Left, difference in urinary EGF per increase of 10 percentage points in the proportion of failed-repair, adaptive or both types of TAL nuclei in separate models, and of failed-repair and adaptive nuclei in a joint model. Right, variance explained by each model. In 68 patients with nuclei of both segments, the slopes for TAL and proximal tubule failed repair did not differ significantly (difference −1.04 on the log2 scale, 95% CI −2.57 to 0.50). Points, estimates; bars, 95% CI based on HC3 standard errors. MSD, Meso Scale Discovery.

#### Supplementary Table 1 | Enrichment of trait-associated genes in kidney cell types

| Trait | Cell type | Genome-wide genes, $n$ | Genes in score, $n$ | Nuclei $z$ | Whole cells $z$ | Berlin $z$ | Philadelphia $z$ |
|---|---|---|---|---|---|---|---|
| **GWAS summary statistics** | | | | | | | |
| IgA nephropathy | Parietal cell | 46 | 922 | 4.5 | 4.6 | – | – |
| Albuminuria | Podocyte | 163 | 942 | 4.4 | 2.2 | 3.4 | – |
| eGFR, creatinine | Proximal tubule | 1,135 | 820 | 3.9 | 2.6 | 2.5 | 3.0 |
| Type 2 diabetes | Lymphoid cell | 417 | 951 | 3.5 | 2.7 | – | – |
| Type 2 diabetes | Proximal tubule | 417 | 951 | 1.6 | −1.1 | 1.5 | 0.3 |
| Diabetic kidney disease | Lymphoid cell | 93 | 905 | 4.2 | 5.0 | – | – |
| Acute kidney injury | Fibroblast | 0 | 902 | 2.4 | – | – | – |
| eGFR, cystatin C | Muscle, renin cell | 571 | 829 | 2.1 | 0.6 | – | – |
| Chronic kidney disease | Muscle, renin cell | 36 | 943 | 2.2 | 0.5 | – | – |
| Urea nitrogen | Principal cell | 361 | 873 | 2.0 | 1.8 | −0.3 | 1.0 |
| **Gene sets of the scDRS release** | | | | | | | |
| Diastolic pressure | Muscle, renin cell | – | 875 | 8.3 | 4.8 | – | – |
| Diastolic pressure | Endothelium | – | 875 | 4.5 | 3.7 | 4.1 | – |
| Systolic pressure | Muscle, renin cell | – | 861 | 7.3 | 3.8 | – | – |
| Hypertension | Muscle, renin cell | – | 853 | 6.5 | 2.3 | – | – |
| **GWAS Catalog** | | | | | | | |
| Albuminuria (ratio) | Podocyte | – | 32 | 13.0 | 9.0 | 10.6 | – |
| Nephrotic syndrome | Podocyte | – | 24 | 8.2 | 6.9 | 7.0 | – |
| Gout | Proximal tubule | – | 39 | 6.2 | 1.0 | 3.3 | 4.7 |
| Chloride | Distal convoluted tubule | – | 33 | 5.9 | 5.4 | 4.1 | 5.7 |
| IgA nephropathy | Parietal cell | – | 36 | 5.0 | 3.6 | – | – |
| Renal sinus volume | Muscle, renin cell | – | 67 | 5.0 | 3.9 | – | – |
| Uromodulin | Principal cell | – | 33 | 4.9 | 4.1 | 3.8 | 4.7 |
| Hypertension | Muscle, renin cell | – | 54 | 4.6 | 2.7 | – | – |
| Serum creatinine | Proximal tubule | – | 35 | 4.5 | 0.8 | 1.4 | 4.2 |
| Vitamin D | Thin limb | – | 22 | 4.5 | 2.4 | 6.8 | – |
| Magnesium | Principal cell | – | 27 | 4.4 | 4.2 | 2.3 | 3.0 |
| Urea nitrogen | Principal cell | – | 24 | 4.3 | 3.1 | 3.2 | 4.9 |
| Renal cell carcinoma | Muscle, renin cell | – | 45 | 4.2 | 3.6 | – | – |
| Urate | Intercalated cell | – | 33 | 4.1 | 1.1 | 2.5 | 3.6 |
| Systolic blood pressure | Podocyte | – | 27 | 3.2 | 1.5 | 2.7 | – |
| Cystatin C | Principal cell | – | 23 | 3.1 | 2.8 | 2.3 | 2.4 |
| Kidney stones (nephrolithiasis) | TAL | – | 37 | 3.1 | −0.2 | 3.3 | 3.1 |
| Diabetic kidney disease | TAL | – | 37 | 2.8 | 2.6 | 1.5 | 1.8 |
| Potassium | Podocyte | – | 40 | 2.8 | 3.1 | 3.1 | – |
| Haemoglobin | Intercalated cell | – | 31 | 2.6 | 3.6 | 2.9 | 1.7 |
| Calcium | TAL | – | 24 | 2.5 | −0.1 | 2.9 | 2.2 |
| Sodium | Endothelium | – | 39 | 2.4 | 0.6 | 1.6 | – |

| Trait | Cell type | Genome-wide genes, $n$ | Genes in score, $n$ | Nuclei $z$ | Whole cells $z$ | Berlin $z$ | Philadelphia $z$ |
|---|---|---|---|---|---|---|---|
| Diastolic blood pressure | Muscle, renin cell | – | 33 | 2.2 | 0.5 | – | – |
| Haematocrit | Intercalated cell | – | 26 | 2.2 | 1.4 | 3.2 | 1.0 |
| Glomerular filtration rate | Proximal tubule | – | 20 | 2.1 | 2.9 | 0.3 | 1.2 |
| Pulse pressure | Muscle, renin cell | – | 46 | 2.0 | 1.9 | – | – |
| Kidney stones (urolithiasis) | Proximal tubule | – | 35 | 1.9 | 0.1 | 3.5 | 1.5 |
| Kidney medulla volume | Principal cell | – | 25 | 1.7 | 2.5 | 1.3 | 0.8 |
| Albuminuria (excretion) | Podocyte | – | 56 | 1.7 | 1.4 | 2.0 | – |
| Kidney volume | Thin limb | – | 38 | 1.6 | 0.5 | 0.6 | – |
| Kidney cortex volume | Parietal cell | – | 24 | 1.6 | 0.8 | – | – |
| Bicarbonate | Muscle, renin cell | – | 40 | 1.6 | 0.5 | – | – |
| Phosphate | TAL | – | 37 | 1.5 | −1.0 | 0.6 | 1.5 |
| Chronic kidney disease | Proximal tubule | – | 39 | 1.5 | 1.3 | −0.3 | 0.8 |
| Type 2 diabetes | Proximal tubule | – | 50 | 0.7 | 0.5 | 0.5 | −1.0 |

$z$ compares the expression of the genes of a trait in the mean profile of a cell type with that of 1,000 sets of sequence-matched genes. All genes of the score are included.

For GWAS summary statistics and gene sets of the scDRS release, rows give the cell type with the highest $z$ in nuclei after exclusion of the HLA region and every cell type marked in Fig. 6a. Because the $z$ values shown here include all genes, another cell type can have a higher value. For IgA nephropathy, the highest value for all genes was observed in myeloid cells ($z = 8.25$), and the parietal cells listed had $z = 4.46$ before and 5.44 after exclusion of the region. For the GWAS Catalog, whose lists exclude this region, rows give the cell type with the highest $z$ in nuclei.

Genome-wide genes, genes with $P < 0.05$ after Bonferroni correction in the gene-level test of the summary statistics. Genes in score, genes measured in nuclei among the 1,000 highest-ranked genes or in the list from the GWAS Catalog. For acute kidney injury, no gene reached genome-wide significance, and the score is based on the highest-ranked genes.

Albuminuria denotes the urine albumin-to-creatinine ratio unless stated otherwise. Philadelphia, nuclei. Dashes, cell type not annotated in the dataset or no gene-level test available. GWAS, genome-wide association study; TAL, thick ascending limb.

### Supplementary Table 2 | Associations with the eGFR expression score in proximal tubule nuclei

| Gene | Pooled $r$ | Reference $r$ | Q5/Q1 ratio | Adaptive log2 FC | Residual $z$ | MAGMA $Z$ |
| --- | --- | --- | --- | --- | --- | --- |
| **Selected in pooled nuclei, positively correlated** | | | | | | |
| *SLC5A12* | 0.26 | 0.05 | 1.74 | −1.71 | 5.8 | −1.3 |
| *CUBN* | 0.25 | 0.06 | 1.55 | −1.41 | 9.4 | 2.1 |
| *SLC13A3* | 0.23 | 0.06 | 1.68 | −1.65 | 5.1 | −0.4 |
| *SLC22A6* | 0.22 | 0.08 | 2.05 | −1.95 | 6.6 | 3.2 |
| *RAB11FIP3* | 0.22 | 0.05 | 1.53 | −1.21 | 3.8 | 1.6 |
| *SLC4A4* | 0.20 | 0.04 | 1.64 | −1.33 | 4.3 | 0.9 |
| *PDZD2* | 0.20 | 0.04 | 1.54 | −1.93 | 2.9 | −1.3 |
| *ALDOB* | 0.19 | 0.05 | 1.70 | −1.20 | 5.2 | 0.9 |
| *ACSF2* | 0.18 | 0.05 | 1.64 | −1.55 | 1.1 | 2.4 |
| *SLC22A8* | 0.16 | 0.05 | 2.22 | −1.70 | 4.5 | 2.9 |
| *MIOX* | 0.14 | 0.05 | 1.74 | −1.77 | 1.8 | 2.4 |
| *SLC34A1* | 0.13 | 0.03 | 1.74 | −1.51 | – | 6.1 |
| *PNPLA3* | 0.12 | 0.05 | 1.87 | −2.03 | – | 0.0 |
| **Selected in pooled nuclei, negatively correlated** | | | | | | |
| *TPM1* | −0.19 | −0.03 | 0.38 | 2.20 | −6.1 | 7.0 |
| *PROM1* | −0.18 | −0.03 | 0.35 | 2.28 | −4.4 | −1.4 |
| *RHEX* | −0.16 | −0.04 | 0.56 | 1.40 | −5.6 | – |
| *KAZN* | −0.15 | −0.03 | 0.51 | 1.40 | −4.2 | −0.9 |
| *NRG3* | −0.15 | −0.03 | 0.41 | 1.38 | −4.8 | −2.4 |
| *ITGB8* | −0.15 | −0.03 | 0.55 | 1.66 | −4.7 | −1.4 |
| *DCDC2* | −0.15 | −0.02 | 0.50 | 1.72 | – | 5.8 |
| *SOX4* | −0.14 | −0.03 | 0.41 | 1.92 | – | 1.6 |
| *STOX2* | −0.13 | −0.03 | 0.67 | 0.82 | – | −1.2 |
| *ARNT2* | −0.13 | −0.03 | 0.45 | 1.74 | −1.0 | 2.5 |
| *UBASH3B* | −0.12 | – | 0.28 | 2.46 | −2.6 | 5.0 |
| *HLA-A* | −0.10 | −0.02 | 0.49 | 1.20 | −4.2 | 3.2 |
| *CREB5* | −0.09 | −0.01 | 0.67 | 1.38 | – | −0.4 |
| *NFKB1* | −0.08 | −0.02 | 0.65 | 0.86 | −1.5 | 5.1 |
| **Selected in reference nuclei only, positively correlated** | | | | | | |
| *PPARA* | 0.16 | 0.05 | 1.50 | −1.11 | – | −0.5 |
| *INSR* | 0.13 | 0.05 | 1.34 | −0.69 | – | 2.8 |
| *LRP2* | 0.19 | 0.05 | 1.45 | −0.86 | 2.2 | 10.6 |
| *WDR72* | 0.16 | 0.04 | 1.49 | −1.03 | – | 10.3 |
| *VDR* | 0.07 | 0.03 | 1.48 | −0.99 | – | 0.1 |
| *HNF4A* | 0.12 | 0.03 | 1.47 | −1.08 | – | 3.0 |
| *PTH1R* | 0.16 | 0.03 | 1.45 | −1.25 | – | 1.0 |
| *MLXIPL* | 0.09 | 0.03 | 1.39 | −1.05 | −1.5 | 3.5 |
| *MAF* | 0.10 | 0.02 | 1.47 | −0.89 | 1.9 | 1.6 |

Genes were selected for display by correlation, residual or function as a regulator. $r$, within-participant correlation with the score, adjusted for transcript count, mitochondrial fraction, the mean score of 74 comparison traits and, in reference nuclei only, fine cell annotation. Genes of the pooled list were selected before adjustment for the comparison traits, and genes of the reference list met the criteria before and after this adjustment (Supplementary Methods). Pooled, reference, adaptive and failed-repair nuclei combined. Q5/Q1 ratio, expression in the quintile of pooled nuclei with the highest score relative to the quintile with the lowest score. Adaptive log2 FC, change versus reference nuclei. Residual $z$, $r$ minus the value predicted from gene properties and change with injury, standardized, mean of four datasets. MAGMA $Z$, gene-level association with eGFR (genome-wide significance, $Z > 4.55$). Dashes, not tested. FC, fold change.

#### Supplementary Table 3 | Tests of tubule morphology, gene expression and delayed graft function

| Test | Comparison | Sample | Estimate (95% CI) | $P$ |
|---|---|---|---|---|
| 1 | Visium eGFR expression score and tubular intactness | 92 participants of the validation half | Mean $\rho = -0.003$ (−0.026 to 0.020) | 0.61 |
| 2 | Correlations with intactness for eGFR and 74 comparison traits[a] | 174 participants | Mean $\rho = -0.002$ versus 0.007 | 0.25 |
| 3 | Gene-level eGFR association versus correlation of expression with tubular intactness | 10,829 genes | $\beta = -0.004$ (−0.021 to 0.013) | 0.64 |
| 4 | Mean tubular intactness and the proportion of injured nuclei | 87 participants | $\rho = -0.15$ (−0.35 to 0.08) | 0.18 |
| 5 | Expression of eGFR-associated genes in donor kidneys and delayed graft function | 535 kidneys, 196 events across 5 cohorts | Pooled AUC = 0.50 (0.41 to 0.59) | 0.97 |

All tests were two-sided, and unadjusted $P$ values are reported. The lowest Holm-adjusted $P$ value was 0.91 (test 4).

**Tests 1 and 2.** Within each participant, partial Spearman correlations were adjusted for cell composition and transcript count. Test 1 was performed in the validation half of the participants with 1,000 matched control gene sets. Test 2 included all eligible participants, with 250 matched control gene sets per trait.

[a] The comparator is the mean correlation across 74 traits (SD 0.0075), and the $P$ value was derived from the empirical distribution of these correlations. No confidence interval was estimated.

**Test 3.** The coefficient is the change in the eGFR gene-level association $Z$ score per SD increase in the correlation between gene expression and tubular intactness. **Test 4.** The correlation was calculated across participants.

**Test 5.** An event denotes delayed graft function. Cohort-specific estimates were pooled in a random-effects model. An AUC of 0.50 corresponds to chance, and an AUC above 0.50 indicates lower expression in kidneys with delayed function.

AUC, area under the receiver operating characteristic curve; CI, confidence interval; eGFR, estimated glomerular filtration rate; SD, standard deviation; $\rho$, Spearman correlation coefficient.

**Supplementary Table 4 | Datasets, software and other resources**

| Resource | Source | Identifier |
| --- | --- | --- |
| **Deposited data** | | |
| Human Kidney Atlas 2.0, single-nucleus and single-cell RNA | Lake et al.[6] | CELLxGENE collection 9c9d04c4-8899-417f-bb6f-6107dcadf14f |
| First atlas of the human kidney, single-nucleus RNA | Lake et al.[5] | CELLxGENE collection bcb61471-2a44-4d00-a0af-ff085512674c |
| Visium and Xenium sections, PAS slides with tubule outlines, clinical data and histological scores | Kidney Precision Medicine Project; de Boer et al.[11] | https://www.kpmp.org |
| Urinary and plasma proteins measured with the SomaScan assay | Kidney Precision Medicine Project | SomaScan, October 2026; https://www.kpmp.org/available-data |
| Urinary EGF and creatinine measured with the MSD assay | Kidney Precision Medicine Project | MSD Biomarker, December 2026; https://www.kpmp.org/available-data |
| Urinary albumin and creatinine, central laboratory | Kidney Precision Medicine Project | Central Lab, December 2026; https://www.kpmp.org/available-data |
| Kidney nuclei, individuals who died with AKI and controls (Berlin) | Hinze et al.[28] | GEO: GSE210622 |
| Kidney nuclei and cells, with and without CKD (Philadelphia) | Abedini et al.[29] | GEO: GSE211785 |
| Biopsy RNA, native kidney disease with 5-year follow-up | Kennedy et al.[30] | GEO: GSE137570 |
| Biopsy RNA, native kidney disease with eGFR | Park et al.[31] | GEO: GSE175759 |
| Biopsy RNA, progressive and stable native kidney disease | Rudnicki et al.[32] | GEO: GSE45980 |
| Biopsy RNA, progressive and stable native kidney disease, second cohort | Rudnicki et al.[32] | GEO: GSE60860 |
| Transplant biopsy RNA, graft failure | Einecke et al.[33] | GEO: GSE21374 |
| Transplant biopsy RNA, decline by 5 years | Park et al.[2] | GEO: GSE181757 |
| Transplant biopsy RNA, damage at 1 year | O'Connell et al.[34] | GEO: GSE57387 |
| Donor kidney RNA, function at 2 years | Archer et al.[35] | GEO: GSE147451 |
| Donor kidney RNA, delayed graft function and function at 1 year | Mourão et al.[24] (related study; no publication named in the record) | GEO: GSE54888 |
| Donor kidney RNA, delayed graft function, three time points | Damman et al.[22] | GEO: GSE43974 |
| Donor kidney RNA, delayed graft function | Zhang et al.[23] | GEO: GSE215108 |
| Donor kidney RNA, delayed graft function | Kreepala et al.[25] | GEO: GSE37838 |
| Donor kidney RNA, delayed graft function, before and after reperfusion | McGuinness et al.[26] | GEO: GSE90861 |
| Visium sections, vasculitis and tumour-free kidney (Hamburg) | Engesser et al.[16] | GEO: GSE250138 |
| Visium sections, transplant rejection (Loma Linda) | Chen Wongworawat et al.[17] | GEO: GSE304669 |
| Visium sections, lupus nephritis (Dartmouth) | Cortez et al.[18] | GEO: GSE333529 |
| Visium sections, vasculitis in children (Nanjing) | Tang et al.[19] | GEO: GSE302677 |
| Visium section, diabetic kidney disease (St. Louis) | Isnard et al.[20] | GEO: GSE261545 |

| Resource | Source | Identifier |
| --- | --- | --- |
| Visium sections, nephrectomies and biopsies (Indiana) | Melo Ferreira et al.[21] | GEO: GSE307817 |
| Visium sections, AKI (Alabama) | No publication named in the record | GEO: GSE228169 |
| Visium sections, AKI (Alabama), second dataset | No publication named in the record | GEO: GSE226533 |
| Mouse kidneys after ischaemia, single-cell RNA | Xu et al.[7] | GEO: GSE197626 |
| Open chromatin of human kidney, single-nucleus ATAC | Muto et al.[8] | GEO: GSE151302 |
| GWAS summary statistics, eGFR from creatinine and from cystatin C, urea nitrogen | Stanzick et al.[9] | https://ckdgen.imbi.uni-freiburg.de |
| GWAS summary statistics, urine albumin-to-creatinine ratio | Teumer et al.[36] | https://ckdgen.imbi.uni-freiburg.de |
| GWAS summary statistics, CKD | Wuttke et al.[37] | https://ckdgen.imbi.uni-freiburg.de |
| GWAS summary statistics, acute kidney failure and diabetic nephropathy | FinnGen, release 13; Kurki et al.[38] | Endpoints N14_ACUTERENFAIL and DM_NEPHROPATHY |
| GWAS summary statistics, type 2 diabetes | Mahajan et al.[39] | https://www.diagram-consortium.org |
| GWAS summary statistics, IgA nephropathy, European cohorts | Kiryluk et al.[40] | As published |
| Gene sets of 74 traits | Zhang et al.[4] | scDRS release, 74 traits |
| Associations of further traits | NHGRI-EBI GWAS Catalog; Sollis et al.[10] | https://www.ebi.ac.uk/gwas |
| Gene annotation | Ensembl Genes 116, BioMart | https://www.ensembl.org |
| Gene Ontology and annotations | Ashburner et al.[41]; Gene Ontology Consortium[42] | Ontology release 2026-12-21; NCBI gene2go 2026-12-22 |
| Ligand–receptor pairs (CellChatDB) | Jin et al.[43]; Dimitrov et al.[44] | As distributed with LIANA 2.1.2 |
| **Software and algorithms** | | |
| Python 3.13.18 with NumPy 2.5.3, SciPy 1.18.1, pandas 3.0.5, scikit-learn 1.9.1 and Matplotlib 3.11.2 | Python Software Foundation and the authors of the packages | https://www.python.org; https://pypi.org |
| Python 3.10.12 with NumPy 2.2.6 and pandas 2.3.3 (assembly of the urinary data) | Python Software Foundation and the authors of the packages | https://www.python.org; https://pypi.org |
| PyTorch 2.16.0; timm (weights resnet50_a1_0) | authors of the packages | https://pytorch.org; https://github.com/huggingface/pytorch-image-models |
| Cellpose 3.1.1.2 (weights cyto3) | Stringer et al.[13]; Stringer and Pachitariu[14] | https://github.com/MouseLand/cellpose |
| scDRS (procedure of version 1.0.2) | Zhang et al.[4] | https://github.com/martinjzhang/scDRS |
| MAGMA 1.10 | de Leeuw et al.[3] | https://ctg.cncr.nl/software/magma |
| LIANA 2.1.2 | Dimitrov et al.[44] | https://github.com/saezlab/liana-py |
| Code of this study | This study | Supplementary Data 2; repository and DOI will be posted |

AKI, acute kidney injury; CKD, chronic kidney disease; EGF, epidermal growth factor; eGFR, estimated glomerular filtration rate; GEO, Gene Expression Omnibus; GWAS, genome-wide association study; MSD, Meso Scale Discovery. Datasets whose records do not name a publication are cited by accession number.

### Supplementary Table 5 | Urinary proteins and failed repair

| Urinary measure | Failed-repair nuclei | Covariates | $n$ | Difference, % (95% CI) | $P$ | Holm $P$ |
| --- | --- | --- | --- | --- | --- | --- |
| **All participants with urinary measurements** | | | | | | |
| EGF, SomaScan | TAL | Baseline eGFR | 81 | −47.8 (−63.2 to −26.0) | 0.00039 | 0.00077 |
| RBP4, SomaScan | Proximal tubule | Baseline eGFR | 72 | 13.4 (−7.9 to 39.5) | 0.23 | 0.23 |
| EGF/creatinine, MSD | TAL | Baseline eGFR | 39 | −46.8 (−68.9 to −9.0) | 0.023 | – |
| **Participants with IFTA scores** | | | | | | |
| EGF, SomaScan | TAL | Baseline eGFR | 68 | −46.7 (−63.0 to −23.2) | 0.0010 | – |
| EGF, SomaScan | TAL | Baseline eGFR, IFTA | 68 | −43.8 (−62.0 to −16.9) | 0.0046 | – |
| EGF/creatinine, MSD | TAL | Baseline eGFR | 28 | −47.8 (−70.6 to −7.5) | 0.028 | – |
| EGF/creatinine, MSD | TAL | Baseline eGFR, IFTA | 28 | −40.6 (−59.5 to −12.7) | 0.010 | – |

Values are differences in the urinary measure per increase of 10 percentage points in the proportion of failed-repair nuclei of the segment indicated. $P$ values are two-sided and based on HC3 standard errors. Holm $P$, corrected by the Holm method for the two SomaScan tests in all participants (unrounded $P$ values). The MSD assay was analysed separately in participants who were not included in the SomaScan analysis of EGF.

The IFTA score is the mean of the scores for interstitial fibrosis and tubular atrophy. Models without and with IFTA were fitted in the same participants. CI, confidence interval; EGF, epidermal growth factor; eGFR, estimated glomerular filtration rate; MSD, Meso Scale Discovery; RBP4, retinol-binding protein 4; TAL, thick ascending limb.
